# Dissecting the shared genetic architecture between autoimmune traits and neurodivergence

**DOI:** 10.64898/2026.12.03.26369583

**Authors:** Adrianna P. Kępińska, Laura M. Huckins

## Abstract

**Background:** Immune-related conditions co-occur with attention-deficit/hyperactivity disorder (ADHD) and autism spectrum disorder (ASD), but whether they share genetic liability is unclear. A recent genomic structural equation modeling study found no shared neurodevelopmental and immune-mediated genetic signal, consistent with either no overlap or opposing genetic effects that cancel out.

**Methods:** In 7,771 unrelated participants (52.8% male) of the Adolescent Brain Cognitive Development Study, from five ancestry groups, assessed annually from ages 9–10, we tested polygenic scores for 20 prespecified immune-related conditions against ADHD diagnosis and symptoms and two ASD measures. We followed associated pairs with conjunctional false discovery rate analysis, pathway-based polygenic scores, and pleiotropy-robust bidirectional two-sample Mendelian randomization.

**Results:** Nine associations involving four conditions survived correction, all in European-ancestry participants. Polygenic liability to abdominal and pelvic pain was associated with ADHD (odds ratio [OR] 1.19–1.23) and ASD (OR 1.38–1.52) at four timepoints. Shared loci were extensive (3,657 variants with ADHD) but had discordant effect directions in all five pairs. Pathway scores restricted to shared loci yielded 61 associations, led by Notch signaling and neurodevelopmental gene sets; antigen processing and cross-presentation were the only set significant at two timepoints. Mendelian randomization supported effects of ADHD liability on abdominal and pelvic pain (OR 1.15, 95% CI 1.11–1.20) and other urinary system disorders (OR 1.11, 1.06–1.16), but no condition affected ADHD or ASD after correction.

**Conclusions:** Immune-related conditions share localized, mixed-direction genetic architecture with ADHD and ASD that aggregate approaches may miss, with the strongest signal in symptom-defined rather than autoimmune diagnoses.

## Introduction

Autoimmune conditions co-occur with autism spectrum disorder (ASD) and attention-deficit/hyperactivity disorder (ADHD) within individuals and within families (1–3), but the basis of this co-occurrence is unclear. Maternal (birthing parent) prenatal type 1 diabetes and, less consistently, maternal thyroid disorders, have been associated with offspring ASD (4–7). Register-based studies, though sparser, linked maternal inflammatory and autoimmune conditions to offspring ADHD (2,8,9). These findings have been interpreted through the gestational environment: maternal immune activation during pregnancy, hormonal dysregulation, or metabolic disturbances acting on the developing fetal brain (10).

Yet paternal (non-birthing parent) diagnoses are also associated with child outcomes (1), which an intrauterine mechanism cannot readily explain (11). Diagnoses clustering across relatives is equally consistent with liability transmitted from parent to child. Family designs cannot distinguish this from gestational exposure, since parents provide both genes and the perinatal environment. Separating these influences requires examining the genetic overlap between autoimmune and neurodevelopmental conditions directly. ASD and ADHD are highly polygenic and heritable (12,13), and cross-disorder analyses report genetic correlation between them and immunity-related traits (14). However, a recent genomic structural equation modeling analysis in European-ancestry genome-wide association study (GWAS) data found that a latent neurodevelopmental factor (genetic variance common to ADHD, ASD, and related diagnoses) shares no genetic signal with immune-mediated disease, potentially because ADHD was positively and ASD negatively associated with immune conditions (15). This null fits either no shared architecture or shared genetic components which cancel out when summed. Immune function encompasses distinct developmental pathways (complement activity, cytokine and adaptive immune signaling) (16), and opposite-direction associations across pathways, or across disorders, would attenuate a genome-wide correlation even where pathway-specific signal exists. Distinguishing these possibilities requires decomposing immune liability into its constituent pathways.

We therefore tested whether polygenic scores (PGS) for 20 prespecified immune-related conditions predicted prospectively assessed ADHD and ASD in the Adolescent Brain Cognitive Development (ABCD) Study, a longitudinal multi-ancestry adolescent US cohort. For associated condition–outcome pairs, we localized shared loci with conjunctional false discovery rate (conjFDR) analysis(17) and used pathway-level PGS(18) to identify which biological pathways carry the shared signal. Finally, because association cannot distinguish shared genetic architecture from causation, we applied two-sample bidirectional Mendelian randomization (MR) correcting for horizontal(19) and correlated pleiotropy (20).

We hypothesized that polygenic liability to immune-related conditions would be associated with ADHD and ASD, and that any shared genetic signal would be concentrated in identifiable immune pathways.

## Methods and Materials

### Participants

We analyzed ABCD Study release 5.1 (November 22, 2023) at five annual timepoints. ABCD enrolled 11,868 children aged 9–10 between September 1, 2016 and August 31, 2018 across 21 US sites, sampling schools by stratified random sampling, oversampling African American, Asian, and other-race participants (21,22). Children were ineligible if they lacked English proficiency, had sensory, neurological, medical, or intellectual difficulties precluding protocol completion, or could not undergo baseline magnetic resonance imaging (23). We used caregiver-reported sex assigned at birth (99.9% concordant with youth self-report(24)), restricted to male or female (other categories <10 participants). Of 10,712 genotyped participants, 7,771 were unrelated and passed quality control.

Sample size was determined by data availability. A central institutional review board at the University of California, San Diego approved the protocol, with local approvals (25). Parents consented and youth assented. We accessed de-identified data through the National Institute of Mental Health Data Archive under Data Access Request #22772 (dataset identifier: Collection 2573). All GWAS summary statistics were public. All exposures and outcome definitions were fixed before genetic analysis.

### Genotyping and quality control

ABCD genotyped saliva and blood samples separately at the Rutgers University Cell and DNA Repository on the Affymetrix Axiom Smokescreen Array (GRCh37; 463,346 variants), called from raw intensities in nine batches with Affymetrix Power Tools, and imputed to an ancestrally diverse TOPMed panel (GRCh38; 11,280,490 variants) (26,27). Except for polygenic scoring, data quality control and analyses used PLINK2 and R version 4.4.1. We derived principal components with PC-AiR and relatedness with PC-Relate (*GENESIS* v2.34.0, *SNPRelate* v1.36.0)(28–30), excluded participants at π̂ > 0.2, retained five components as covariates, and assigned ancestry with *ADMIXTURE* v1.3.0(31) (K = 5) against 1000 Genomes Phase 3(32) (Table S1). Variant and sample filters, inbreeding screening, Hardy-Weinberg testing within ancestry, and imputation quality are discussed in supplemental methods 1.

### Conditions and outcomes

We examined 20 immune-related exposures from Song and colleagues (33) (Table S2); GWAS sources and their details per ancestry are in Table S3. We analyzed four binary outcomes. ADHD diagnosis was a parent-reported computerized Kiddie Schedule for Affective Disorders and Schizophrenia (K-SADS-COMP) diagnosis (34), unavailable at years 3 and 4, when ABCD adopted K-SADS 2.0. ADHD symptoms were defined by a parent-rated Child Behavior Checklist (CBCL) DSM-5 ADHD T ≥ 65, or by a K-SADS ADHD diagnosis without bipolar disorder, mania, hypomania, or psychosis, with teacher-rated Brief Problem Monitor Attention T ≥ 65 and parent-rated CBCL Attention Problems T ≥ 65; at years 3 and 4, only the CBCL criterion was available (supplemental methods 2). We defined ASD by parent-reported child lifetime ASD diagnosis on the eligibility screener, asked at every follow-up, and by summed CBCL Withdrawn/Depressed, Social Problems, and Thought Problems T-scores ≥ 195 (35), as previously applied in ABCD (36). We did not analyze the K-SADS ASD diagnosis which numbered n < 10 at every follow-up.

### ABCD analytic sample after quality control

Table 1 presents the sample: 7,771 unrelated participants at baseline (mean age 9.9 years, standard deviation [SD] 0.6), predominantly of European (57.1%), admixed American (22.4%) and African (18.0%) ancestry. Sample sizes decreased across follow-ups (Year 4, n = 3,164, is a partial data release). ASD was present in 1.6–3.7% and ADHD in 5.9–8.9% of participants depending on definition and timepoint.

### Genome-wide polygenic scoring and statistical analysis

We harmonized summary statistics to GRCh38 with *MungeSumstats* v1.13.4(37) and computed scores with PRS-CSx v1.1.0(38) for 17 conditions with ancestry-specific statistics in ≥2 groups (*--meta=FALSE*, ancestry-matched 1000 Genomes panels). For the three with a single European or transancestral GWAS (dermatitis herpetiformis, urethritis, Addison disease), we used PRS-CS v1.1.0(39) with the European panel, as European-ancestry participants are the majority of ABCD, applying the same weights across ancestry groups.

Both PRS-CS and PRS-CSx place a continuous shrinkage prior on discovery GWAS single nucleotide polymorphism (SNP) effect sizes, retaining all variants. We fixed the global shrinkage parameter φ at 1 (minimal shrinkage), assuming high polygenicity (as validated for schizophrenia PGS(40)), and because no independent tuning sample was available.

We computed scores in PLINK2(41) and standardized them to mean 0 and SD 1 within each ancestry group (Tables S4–S5). For conditions without an ancestry-matched GWAS, in the African (AFR) and admixed American (AMR) groups, the two non-European groups large enough for analysis, there was no obvious choice of which ancestry’s score to use. As a sensitivity analysis, we used cross-validated score selection: in a random half of each group, we selected the available score with the highest incremental Nagelkerke R^2^, then tested its association in the other half. We repeated this over 100 random splits, averaged the results, and added these estimates to the cross-ancestry meta-analysis (42).

We regressed each outcome on each PGS by logistic regression within ancestry and follow-up, adjusting for age, sex, and first five PC-AiR components to control for population stratification. We report odds ratios per SD with 95% Wald intervals, fitting models with at least 10 participants and 5 cases. Analyses were complete-case within outcome, with no imputation; the absent year 3-4 K-SADS ADHD outcome, cross-sectional parental ASD screener, and reduced year 4 sample reflect the assessment schedule and partial release, not attrition (43). We applied Benjamini-Hochberg correction (false discovery rate; FDR; q < 0.05) across the 20 conditions within each follow-up × ancestry × outcome combination, and meta-analyzed ancestry-specific estimates with random-effects (*metafor* v4.6.0(44)), applying FDR separately to the meta-analyzed estimates, so their q-values are not directly comparable with the ancestry-specific ones (supplemental methods 3).

### Conjunctional FDR and pathway-based polygenic scoring analysis

For associated pairs, we localized shared loci by conjunctional FDR(17) (conjFDR; *cfdr.pleio* v0.0.0.9100(45)), taking at each variant the maximum of the conditional FDR in each direction, at conjFDR < 0.05 in summary statistics harmonized to GRCh37, as the pipeline requires (supplemental methods 4). We built pathway-based scores with PRSet in PRSice-2 (18), using gene sets from MAGMA v1.10(46) in FUMA v1.8.3(47) (MSigDB v2023.1Hs, ±10 kb window, 1000 Genomes Phase 3 European panel), with major histocompatibility complex included. We applied MAGMA to the filtered original GWAS (p < 0.05) and to conjFDR loci (p < 0.01, stricter given the constrained input; supplemental methods 5). These analyses used European summary statistics, the only ancestry with ADHD and ASD GWAS (Table S3), and European-ancestry ABCD participants. Pathway score associations were estimated within PRSet in PRSice-2 (18) by logistic regression on the same covariates, with participants missing the outcome excluded. PRSet returned competitive p-values (10,000 permutations against size-matched random genic sets) and incremental Nagelkerke R^2^ over a covariates-only model.

### Mendelian randomization

#### Framework and data

We ran bidirectional two-sample MR, which estimates causal effects if instruments associate with the exposure (relevance), share no common cause with the outcome (exchangeability), and affect the outcome solely through the exposure (exclusion restriction) (48). We estimated effects of liability to each condition on ADHD and ASD and, where the instruments allowed, the reverse, in the source GWAS summary statistics (12,13), rather than ABCD, without restricting to pairs associated in the polygenic analyses. Analyses were restricted to European-ancestry GWAS, because adequately powered ADHD and ASD summary statistics exist only in that ancestry; together with principal component adjustment in the source GWAS, this limits confounding by population structure. Ascertainment was predominantly by ICD-10 codes and phecodes. Covariate sets differed across GWAS (Table S3). No cohort contributes to both an exposure and an outcome GWAS, so participant overlap, which biases two-sample estimates toward the confounded observational association (49), is not expected. Most autoimmune condition GWAS derive from overlapping Million Veteran Program (MVP) and UK Biobank samples, so tests within a direction are not mutually independent; Benjamini-Hochberg control remains valid under positive dependence, but the effective number of independent tests is smaller than the nominal count. The full pipeline is in supplemental methods 6.

#### Instruments

We selected independent genome-wide significant SNPs (p < 5×10^-8^) clumped at r^2^ < 0.001 within 10,000 kb against a European reference panel (*TwoSampleMR* v0.7.4(50) and *ieugwasr* v1.1.0(51)), imputed missing effect allele frequencies from the reference panel and set palindromic SNPs at MAF ≥ 0.42 to missing. To ensure relevance, we dropped instruments with a per-SNP F statistic (the squared ratio of each SNP’s exposure effect to its standard error) below 10. We applied Steiger filtering, removing instruments that explained more variance in the outcome than in the exposure (52). We required at least three instruments per pair. Of the 20 immune-related conditions, 19 had usable summary statistics; vitiligo was excluded for insertion–deletion allele incompatibility. Ten conditions yielded sufficient instruments against ADHD and 11 against ASD. Eight could not be tested as exposures (Addison disease, alopecia areata, Behçet syndrome, cystitis, dysuria, glomerulonephritis, Sjögren syndrome, urethritis), and dermatitis herpetiformis yielded instruments against ASD only. In the reverse direction, up to 26 ADHD instruments were tested against 15 conditions; Crohn disease and psoriasis retained no variants after harmonization, and the Addison and Sjögren summary statistics lacked usable standard errors and effect sizes, respectively. ASD could not be tested as an exposure: genome-wide significant variants concentrated in the 21.13–21.41 Mb chromosome 20 block; only two independent instruments survived clumping, reflecting the loci detectable at the available sample size rather than no effect. Instrument counts, exclusions, and variant-level F statistics (range 29.9–3369.8) are in Tables S15A–D.

#### Estimators

MR estimators differ in how they relax the exclusion restriction, so we used several and treated consistency across them as evidence against any single violation. Our primary estimator, Mendelian Randomization Pleiotropy RESidual Sum and Outlier (MR-PRESSO; v1.0) (19), assumes a detectable pleiotropic minority and tests for horizontal pleiotropy across the instrument set (the global test), removes outlying variants where that test is significant, and tests whether their removal shifted the estimate (the distortion test). Causal Analysis Using Summary Effect estimates (CAUSE v1.2.0(20)) allows correlated pleiotropy and compares a model in which a proportion *q* of variants affects both traits through an unmeasured common factor, to a model that additionally allows a causal effect. CAUSE used its own variant set (LD-pruned at r^2^ = 0.1 within 10,000 kb and thresholded at p < 1×10^-3^, same panel), with nuisance parameters estimated from a random genome-wide sample; pairs with fewer than 100 overlapping variants were not analyzed. We used a Beta(1, 2) prior on *q* rather than the default Beta(1, 10), placing more weight on extensive sharing. This favors the sharing model, so pairs consistent with a causal effect met a conservative threshold, while null comparisons should be read in light of that choice (supplemental methods 6.3). Sensitivity estimators assumed no or balanced pleiotropy (inverse-variance weighted [IVW])(53), a valid majority by weight (weighted median)(54), a valid largest cluster (weighted mode)(55), or directional pleiotropy uncorrelated with instrument strength (MR-Egger,(53) whose no-measurement-error assumption we assessed by I^2^_GX_(56)).

#### Diagnostics and inference

We assessed pairwise instrument heterogeneity with Cochran’s Q, directional pleiotropy with the MR-Egger intercept, and influential variants with leave-one-out analyses. We applied Benjamini-Hochberg correction once per direction across analyzed pairs, to a single primary MR-PRESSO estimate per pair (the outlier-corrected estimate where the global test was significant, otherwise the raw estimate, or the IVW estimate where fewer than four instruments were available), and separately to the CAUSE comparisons (Table S15A–H).

## Results

### Genome-wide polygenic score analyses

We tested PGS for 20 immune-related conditions against four outcomes at each timepoint in five ancestry groups: ADHD diagnosis (K-SADS) and symptoms (CBCL), and two ASD measures (CBCL symptom composite; parent-reported diagnosis; **Tables S4–S8; Figure 1**). Nine associations survived FDR correction, all in EUR participants, and 55 were nominally significant (p<0.05): AFR 14, AMR 12, East Asian (EAS) 4, and EUR 25. ADHD and ASD showed similar numbers and patterns of associations (FDR: 5 vs. 4; nominal: 27 vs. 28).

**Figure 1.**
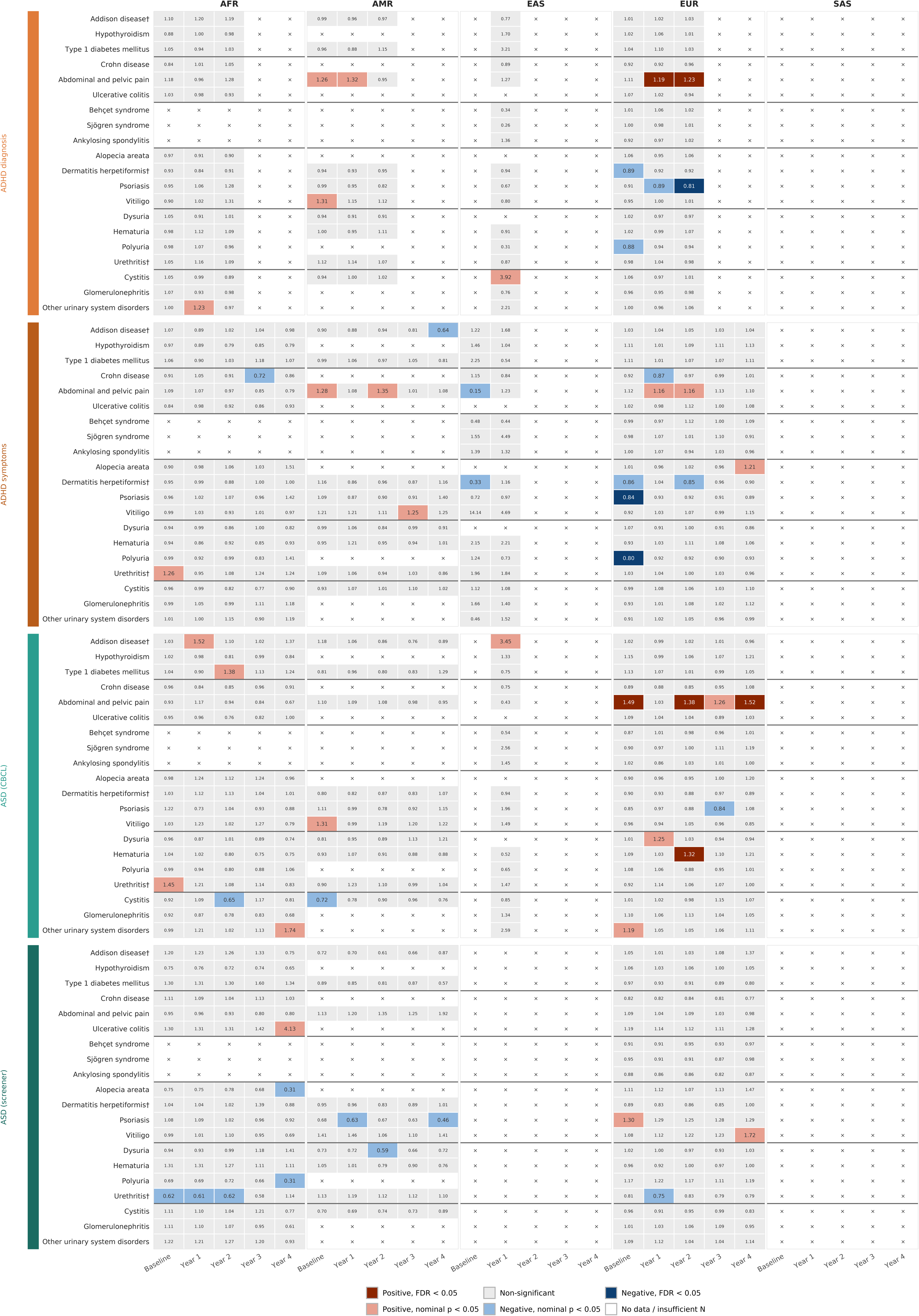
Associations between polygenic scores (PGS) for 20 immune-related conditions and ADHD and ASD outcomes in the ABCD Study, by genetic ancestry and timepoint. Cells show odds ratios per standard deviation of PGS from logistic regression adjusted for age, sex, and the first five principal components, estimated within each ancestry group and timepoint. Dark cells, FDR q < 0.05 (Benjamini-Hochberg across the 20 conditions within each ancestry × outcome × timepoint); pale cells, nominal p < 0.05; grey, non-significant; red, positive; blue, negative; ×, no ancestry-matched score or insufficient data (fewer than 10 participants or 5 cases). ADHD diagnosis: parent-reported K-SADS-COMP ADHD diagnosis, unavailable at Years 3 and 4. ADHD symptoms: parent-rated CBCL DSM-5 ADHD scale T ≥ 65, or a K-SADS ADHD diagnosis without bipolar disorder, mania, hypomania, or psychosis plus teacher-rated BPM attention T ≥ 65 and parent-rated CBCL attention problems T ≥ 65; CBCL criterion only at Years 3 and 4. ASD (CBCL): summed CBCL Withdrawn/Depressed, Social Problems, and Thought Problems T-scores ≥ 195. ASD (screener): single parent-reported lifetime classification, analyzed within the sample at each timepoint. † Scores derived from European-ancestry or transancestral GWAS and applied to all ancestry groups. Horizontal lines separate organ-system groups. AFR, African; AMR, admixed American; BPM, Brief Problem Monitor; CBCL, Child Behavior Checklist; EAS, East Asian; EUR, European; FDR, false discovery rate; K-SADS, Kiddie Schedule for Affective Disorders and Schizophrenia; SAS, South Asian. Full results are in Tables S7 and S8.

Abdominal and pelvic pain PGS was the most broadly associated. In EUR participants, higher PGS was associated with ADHD diagnosis at year 1 (Y1; OR = 1.19, 95% CI 1.07–1.32, q = 0.027) and Y2 (OR = 1.23, 95% CI 1.08–1.39, q = 0.011), and with ASD (CBCL) at baseline (OR = 1.49, 95% CI 1.26–1.76, q < 0.001), Y2 (OR = 1.38, 95% CI 1.16–1.65, q = 0.005), and Y4 (OR = 1.52, 95% CI 1.19–1.95, q = 0.019); it was also nominally positively associated with both ADHD outcomes in AMR and negatively associated at baseline in EAS participants (**Figure 1**). Psoriasis PGS was negatively associated with ADHD in EUR participants (ADHD diagnosis, Y2: OR 0.81, 0.72–0.91, q = 0.011; ADHD symptoms, baseline: OR 0.84, 0.74–0.94, q = 0.034), as was polyuria PGS (ADHD symptoms, baseline: OR 0.80, 0.70–0.90, q = 0.005), and hematuria PGS was positively associated with ASD (CBCL) at Y2 (OR 1.32, 1.11–1.57, q = 0.015). Nominal associations mainly involved skin and urinary system conditions (Figure 1).

Meta-analysis of ancestry-specific estimates from ancestry-matched scores yielded one association surviving correction: abdominal and pelvic pain PGS with ADHD diagnosis at baseline (OR 1.15, 95% CI 1.05–1.25, q = 0.039; k = 3 ancestry groups, I^2^ = 0%). Within AFR and AMR, cross-validated scores yielded no nominally significant associations (Tables S9-S10).

Adding AFR and AMR estimates from cross-validated score selection yielded nine (Table S11): abdominal and pelvic pain (seven; OR 1.14–1.24; baseline to Y2; both ADHD outcomes and ASD [CBCL]), psoriasis (ADHD diagnosis, Y2; OR 0.86, 0.77–0.95), and polyuria (ADHD symptoms, baseline; OR 0.87, 0.79–0.96). Between-ancestry heterogeneity I^2^ ranged from 0% to 82%. No meta-analyzed association survived at years 3–4 or for the ASD screener. As scores were selected from the data, these results are exploratory.

### Shared genetic architecture

We applied conjFDR analysis for the five condition–outcome pairs (abdominal/pelvic pain-ADHD; psoriasis-ADHD; polyuria-ADHD; abdominal/pelvic pain-ASD; hematuria-ASD) surviving correction in the PGS analysis, collapsing across ADHD outcomes and ASD measures, using EUR ADHD(57) and ASD(12) summary statistics, the only available ancestry (Table S3). Abdominal and pelvic pain shared 3,657 variants with ADHD across all 22 chromosomes (conjFDR < 0.05) and one chromosome 20 locus with ASD (6 variants). Psoriasis and ADHD shared 194 variants on seven chromosomes; hematuria and ASD 13 variants, led by a locus in the human leukocyte antigen (HLA) region; and polyuria and ADHD 3 variants at one locus. Effect directions at the top shared loci were discordant in all five pairs (Table S12).

### Pathway-based polygenic scores analysis

We carried shared loci into pathway enrichment analyses. No pathway survived correction using gene sets derived from the full condition GWAS (748–1,056 sets tested per condition × outcome × timepoint; Table S13). Sets enriched among conjFDR shared loci (411–586 tested) yielded 61 associations, all for abdominal and pelvic pain or polyuria (Table S14, **Figure 2**), with incremental Nagelkerke R^2^ of 0.007–0.036.

**Figure 2.**
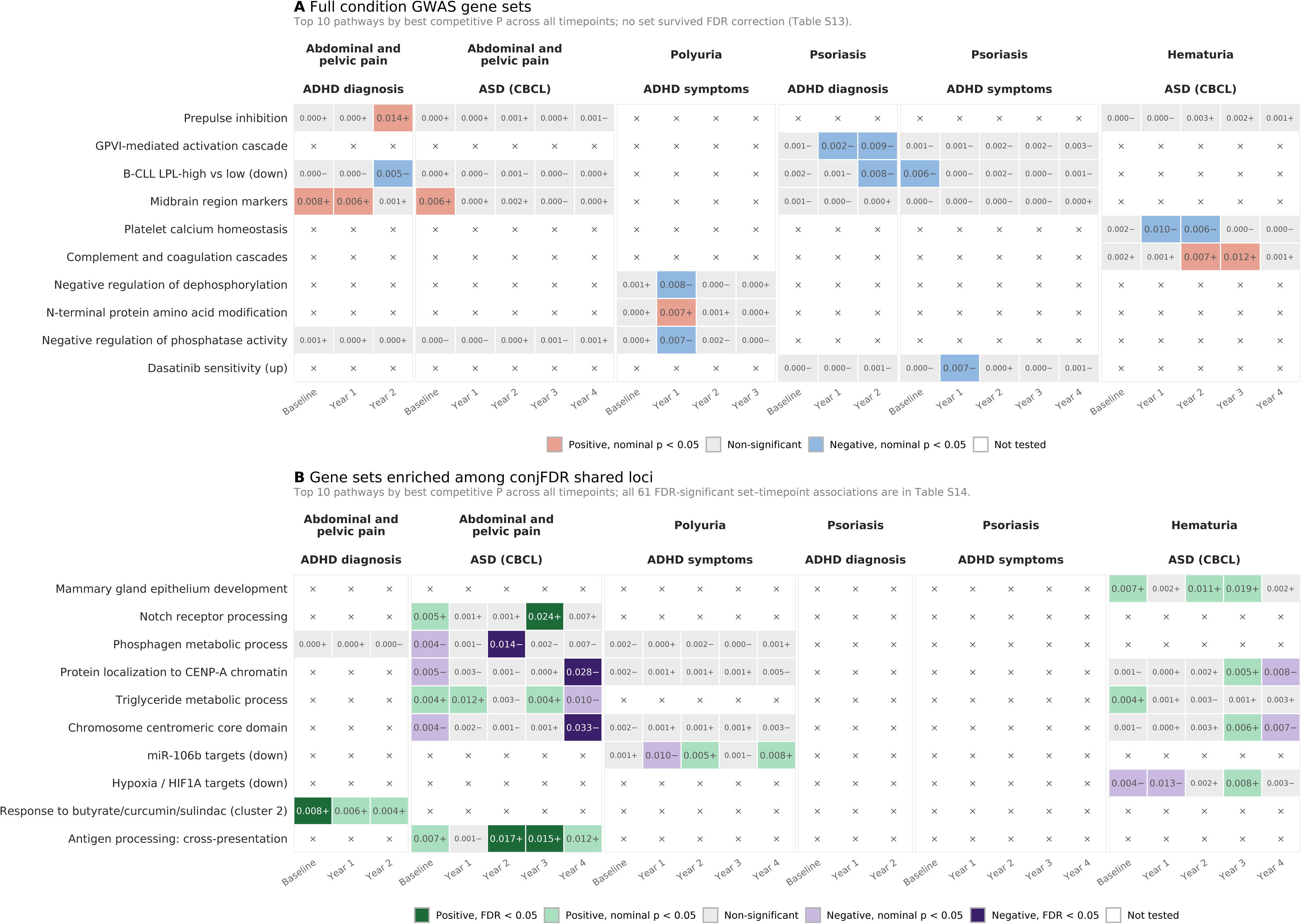
Pathway-based polygenic score associations for condition–outcome pairs with FDR-significant genome-wide polygenic score associations, in European-ancestry participants of the ABCD Study. (A) Gene sets derived from the full condition GWAS (MAGMA gene-set p < 0.05). (B) Gene sets enriched among conjunctional FDR shared loci (gene-set p < 0.01). Each panel shows the 10 gene sets with the smallest competitive p-value across all timepoints; columns show condition, outcome, and timepoint. Cell labels give the incremental Nagelkerke R² of the pathway score over a covariates-only model (age, sex, five principal components), with the direction of association (+/−). Dark cells, FDR q < 0.05 (Benjamini-Hochberg across gene sets within each condition × outcome × timepoint); pale cells, nominal p < 0.05; grey, non-significant; ×, not tested. No gene set survived correction in panel A; panel B shows a subset of the 61 FDR-significant set–timepoint associations. ADHD diagnosis: parent-reported K-SADS-COMP diagnosis. ADHD symptoms: parent-rated CBCL DSM-5 ADHD T ≥ 65 or a multi-informant K-SADS-based route; CBCL criterion only at Years 3 and 4, and polyuria × ADHD symptoms was not tested at Year 4 in panel A. ASD (CBCL): summed CBCL Withdrawn/Depressed, Social Problems, and Thought Problems T-scores ≥ 195. CBCL, Child Behavior Checklist; FDR, false discovery rate; K-SADS, Kiddie Schedule for Affective Disorders and Schizophrenia. Full results are in Tables S13 and S14.

For abdominal/pelvic pain and ADHD diagnosis, six pathways survived correction, five negative (midbrain and ventral spinal cord development, microtubule end, terpenoid backbone biosynthesis at baseline; HGF signaling not via AKT1 at Y1) and one positive, response to butyrate, curcumin, and sulindac. For abdominal/pelvic pain and ASD (CBCL), 40 pathways survived: two at Y2, 35 at Y3 (22 positive), and three at Y4. At Y3, Notch-related sets had the three largest R^2^ values (gamma-secretase complex, 0.0255; Notch receptor processing, 0.0242; noncanonical Notch3 activation, 0.0194), and seven nested spliceosome and mRNA-processing sets were negative. All Y4 sets were negative: forebrain neuron fate commitment (R² = 0.0358, the largest overall) and two centromeric chromatin sets. Antigen processing and cross-presentation was positive at Y2 and Y3 (R^2^ = 0.017 and 0.015), the only set significant at more than one timepoint and the only immune result converging with the HLA locus for hematuria and ASD; two other immune sets (systemic lupus erythematosus; negative regulation of innate immune response) were significant at Y3 only. For polyuria and ADHD symptoms, 15 pathways survived, all at Y4 when ADHD symptoms were CBCL-defined only (ten negative), mainly RNA and tRNA metabolism and cofactor biosynthesis; seven contained ten or fewer variants, so should be read with caution. Full results, including coefficients and set sizes, are in Table S14.

### Mendelian randomization

#### Condition to ADHD and ASD

No association survived correction, and no condition–ASD pair was nominally significant. Abdominal and pelvic pain was nominally associated with ADHD (IVW OR 1.64, 1.26–2.12, p = 1.8×10^-4^; weighted median OR 1.78, 1.29–2.45; MR-PRESSO q = 0.12; CAUSE p = 0.008, q = 0.16), as was ankylosing spondylitis (IVW OR 0.98, 0.96–0.99, p = 0.009). Remaining pairs were null across estimators, including after outlier removal (Table S15A).

#### ADHD to condition

Two associations survived correction. For abdominal and pelvic pain, the outlier-corrected MR-PRESSO estimate (OR 1.15, 1.11–1.20, p = 3.8×10^-7^, q < 0.001; global p = 0.001, distortion p = 0.55) was concordant with the weighted median (OR 1.14, 1.09–1.20), and CAUSE favored a causal over a sharing model (p = 5.7×10^-5^, q = 8.5×10^-4^). For other urinary system disorders, no pleiotropy was detected (MR-PRESSO OR 1.11, 1.06–1.16, p = 8.8×10^-5^, q < 0.001; weighted median OR 1.10, 1.04–1.17), and CAUSE was directionally consistent (p = 0.052). Nominal associations with polyuria and cystitis did not survive correction, and the cystitis signal was not supported by IVW (Table S15B).

#### Diagnostics

I^2^_GX_ was below 0.9 for 9 of 21 condition-to-outcome and all 15 ADHD-to-condition pairs; MR-Egger estimates are reported for completeness only. Steiger filtering removed 31 of 369 instruments (8%) in the condition-to-outcome direction and 43 of 335 (13%) in the reverse, the latter concentrated in outcomes with few cases (Behçet syndrome, dermatitis herpetiformis, alopecia areata; Table S15C). For abdominal and pelvic pain, it removed 5 of 14 instruments against ADHD and none in the reverse; estimates were positive in both directions, but only the ADHD-to-condition direction survived correction.

## Discussion

The co-occurrence of immune-mediated and neurodevelopmental conditions is supported epidemiologically (1–3) and genetically (14), but the biology underlying this association is not established. The reported absence of genetic signal shared between a latent neurodevelopmental factor and immune-mediated disease fits either no shared architecture or shared components that cancel out when summed (15). We therefore examined immune liability at successively finer resolution: genome-wide polygenic scores, shared loci, biological pathways, and Mendelian randomization accounting for pleiotropy.

Our central finding is that immune-related conditions share genetic liability with ADHD and ASD, but not in a way which suggests that one causes the other. If liability to an immune-related condition caused ADHD or ASD, variants raising risk of the condition should, on balance, also raise risk of the outcome. Instead, effect directions at the top shared loci were discordant in all five pairs: many variants influence both traits, but often in opposite directions. Mendelian randomization was consistent with this finding. No condition had an effect on ADHD or ASD surviving correction, whereas ADHD liability was associated with abdominal and pelvic pain (OR 1.15, 95% CI 1.11–1.20) and other urinary system disorders (OR 1.11, 1.06–1.16). Even this does not mean that ADHD causes these conditions: abdominal pain estimates were positive in both directions, as expected when traits share heritable liability, with the ADHD-to-condition direction much stronger and consistent with Steiger filtering. The simplest explanation is a common liability shaping both symptom presentation and neurodevelopmental outcomes. As ASD could not be instrumented as an exposure, this direction remains untested for ASD.

Abdominal and pelvic pain was the most consistent exposure and the only one whose PGS was associated with both outcomes, at four of five timepoints (ORs 1.19–1.52) and in the primary meta-analysis (OR 1.15, 95% CI 1.05–1.25; I^2^ = 0%). In adults, ASD is genetically correlated with irritable bowel syndrome (r_g_ = 0.27) and multisite chronic pain (r_g_ = 0.13), without evidence of causation (58); our findings extend this to childhood and to ADHD.

Mixed directions also explain why aggregate approaches can miss this overlap. Extensive polygenic overlap can coexist with weak or absent genetic correlation (59), and our associations were not uniformly positive: abdominal and pelvic pain shared 3,657 variants with ADHD across all 22 chromosomes, yet psoriasis and polyuria PGS were negatively associated with ADHD. Aggregate nulls, including the result motivating this study (15), are therefore incomplete evidence that no overlap exists.

Pathway signal emerged only when gene sets were restricted to those enriched among shared loci, yielding 61 associations (incremental Nagelkerke R^2^ 0.007–0.036), with Notch and other neurodevelopmental sets the most prominent theme. Antigen processing and cross-presentation was the one robust immune result, the only set significant at more than one timepoint (R^2^ = 0.017 and 0.015); immune annotation also appeared in the HLA locus shared between hematuria and ASD. The strongest positive signal was Notch-related (gamma-secretase complex, R^2^ = 0.026), consistent with evidence that embryonic Notch disruption in mice impairs inhibitory neuron development and produces reversible autism-like behavior (60), that *DLL1* variants are associated with neurodevelopmental phenotypes including ASD (61) and that *NOTCH* genes are differentially expressed in postmortem cerebella of autistic individuals (62). Negative effects spanned forebrain (the largest effect, R^2^ = 0.036), midbrain, and spinal cord development. Nested spliceosome sets represent a single signal, and because the competitive test benchmarks each set against size-matched nulls, significance does not follow from set size (18).

Our study has several limitations. Our exposures inherit the design of their source GWAS, which could not be harmonized (Table S3). Phecode GWAS are dominated by MVP data, which is 8.8% women (63), and no GWAS was sex-stratified, while several conditions in our panel have a marked predominance of women (64), so our estimates average over any sex-specific architecture. Differing covariate adjustment, linkage disequilibrium, and allele frequencies plausibly contribute to between-ancestry heterogeneity (up to I^2^ = 82%). PGS were trained in adult discovery samples and they may weight variants differently from pediatric-onset autoimmune architecture (65), and, derived from the child’s genome, capture transmitted liability only, not prenatal pathways such as maternal immune activation. No association survived correction outside European ancestry; this reflects available sample sizes, and our findings should not be generalized beyond European-ancestry children.

Genome-wide and pathway scores weight variants differently (genome-wide, PRS-CS/PRS-CSx, which apply continuous shrinkage across variants (38,39); pathway scores, PRSet, which uses clumping and thresholding within predefined gene sets(18)). Thus, pathway results are not partitions of the genome-wide score. Restricted pathway q-values are conditional on the conjunctional FDR selection, and several significant sets had fewer than ten variants; these analyses are exploratory.

Abdominal and pelvic pain, hematuria, and polyuria are phecodes capturing presentation to health care rather than autoimmune diagnoses. Medical care seeking (66) and study participation are heritable, and ADHD risk alleles predict lower UK Biobank participation (67), so liability to the outcomes may be entangled with liability to appear as a case; parent-reported outcomes may likewise reflect a shared tendency to report and seek care for a child’s symptoms. Finally, the ADHD symptom outcome combined a CBCL threshold with a multi-informant diagnostic route, and only the CBCL criterion was available at years 3–4; ASD (CBCL) is a symptom composite rather than a diagnosis.

In conclusion, PGS for abdominal and pelvic pain were associated with ADHD and ASD from childhood into adolescence, extending the genetic link between autism and functional somatic syndromes to childhood and to ADHD. The overlap was extensive but mixed in direction, carried mainly by Notch signaling and neurodevelopmental pathways, and consistent with shared liability rather than immune liability causing neurodevelopmental outcomes. Such localized architecture is easily missed by aggregate approaches; characterizing it will require diagnostically ascertained and ancestrally diverse samples.

## Data Availability

All data produced in the present work are contained in the manuscript

## Acknowledgments

We are deeply grateful to Dr. Behrang Mahjani (Icahn School of Medicine at Mount Sinai, New York, NY, USA) for his generous guidance in developing the grant application to the Beatrice & Samuel A. Seaver Foundation that funded this work, and for his support and encouragement throughout the project.

Data used in the preparation of this manuscript were obtained from the Adolescent Brain Cognitive Development™ (ABCD) Study (https://abcdstudy.org), held in the National Institute of Mental Health (NIMH) Data Archive (NDA). NDA is a collaborative informatics system created by the National Institutes of Health to provide a national resource to support and accelerate research in mental health. ABCD is a multisite, longitudinal study designed to recruit more than 10,000 children aged 9–10 and follow them over 10 years into early adulthood. The ABCD Study® is supported by the National Institutes of Health and additional federal partners under award numbers U01DA041048, U01DA050989, U01DA051016, U01DA041022, U01DA051018, U01DA051037, U01DA050987, U01DA041174, U01DA041106, U01DA041117, U01DA041028, U01DA041134, U01DA050988, U01DA051039, U01DA041156, U01DA041025, U01DA041120, U01DA051038, U01DA041148, U01DA041093, U01DA041089, U24DA041123, and U24DA041147. A full list of supporters is available at https://abcdstudy.org/federal-partners.html. ABCD Consortium investigators designed and implemented the study and/or provided data but did not necessarily participate in the analysis or writing of this report. This manuscript reflects the views of the authors and may not reflect the opinions or views of the NIH, the submitters of original data to the NDA, or the ABCD Consortium investigators. The ABCD data repository grows and changes over time. The ABCD data used in this report came from ABCD Release 5.1 (DOI: 10.15154/Z563-ZD24).

We thank the Psychiatric Genomics Consortium, iPSYCH, deCODE genetics, the Million Veteran Program, UK Biobank, FinnGen, the Taiwan Precision Medicine Initiative, BioBank Japan, the International Inflammatory Bowel Disease Genetics Consortium, and all other studies listed in Table S3 for making their genome-wide association summary statistics publicly available, and the participants who contributed to them.

We thank the Yale Center for Research Computing for computing resources on the McCleary cluster.

## Author contributions

APK: Conceptualization, Data curation, Formal analysis, Methodology, Software, Visualization, Writing – original draft. LMH: Conceptualization, Funding acquisition, Supervision, Writing – review & editing. Both authors approved the final manuscript.

## Data availability

ABCD Study data are available to qualified researchers through the NIMH Data Archive (https://nda.nih.gov/abcd) under an approved data use certification. All GWAS summary statistics are publicly available from the sources listed in Table S3.

## Use of AI tools

APK wrote the first draft of the manuscript without the use of generative AI, and LMH reviewed and approved it for intellectual content. Claude Opus 5.5 (Anthropic) was subsequently used to condense text for length. All suggested edits were reviewed, revised without generative AI output where necessary, and approved by the authors, who take full responsibility for the content of the manuscript.

