## Supplementary material for "Dissecting the shared genetic architecture between autoimmune traits and neurodivergence": Table 1

**Table 1. Sample characteristics of the ABCD Study analytic sample**

| **Characteristic** | **Baseline** | **Year 1** | **Year 2** | **Year 3** | **Year 4** |
| --- | --- | --- | --- | --- | --- |
|  | (2016–2018) | (2017–2020) | (2018–2021) | (2019–2022) | (2020–2022) |
| **Total N** | 7,771 | 7,335 | 7,162 | 6,787 | 3,164 |
| **Sex assigned at birth, n (%)** |  |  |  |  |  |
| Male | 4,106 (52.8%) | 3,884 (53.0%) | 3,805 (53.1%) | 3,600 (53.0%) | 1,683 (53.2%) |
| Female | 3,665 (47.2%) | 3,451 (47.0%) | 3,357 (46.9%) | 3,187 (47.0%) | 1,481 (46.8%) |
| **Age, years** |  |  |  |  |  |
| Mean (SD) | 9.9 (0.6) | 10.9 (0.6) | 12.0 (0.7) | 12.9 (0.6) | 14.1 (0.7) |
| Range | 8.9–11.1 | 9.8–12.4 | 10.6–13.8 | 11.4–14.8 | 12.5–15.8 |
| **Genetic ancestry, n (%)^a^** |  |  |  |  |  |
| African (AFR) | 1,401 (18.0%) | 1,248 (17.0%) | 1,217 (17.0%) | 1,071 (15.8%) | 418 (13.2%) |
| Admixed American (AMR) | 1,739 (22.4%) | 1,597 (21.8%) | 1,552 (21.7%) | 1,513 (22.3%) | 723 (22.9%) |
| East Asian (EAS) | 146 (1.9%) | 138 (1.9%) | 137 (1.9%) | 128 (1.9%) | 64 (2.0%) |
| European (EUR) | 4,437 (57.1%) | 4,307 (58.7%) | 4,215 (58.9%) | 4,033 (59.4%) | 1,940 (61.3%) |
| South Asian (SAS) | 48 (0.6%) | 45 (0.6%) | 41 (0.6%) | 42 (0.6%) | 19 (0.6%) |
| **Outcome cases, n (%)^b^** |  |  |  |  |  |
| ADHD diagnosis^c^ | 575 (7.5%) | 646 (8.9%) | 415 (5.9%) | — | — |
| ADHD symptoms^d^ | 520 (6.8%) | 464 (6.4%) | 444 (6.3%) | 468 (6.9%) | 189 (6.0%) |
| ASD (CBCL)^e^ | 283 (3.6%) | 265 (3.6%) | 237 (3.3%) | 241 (3.6%) | 116 (3.7%) |
| ASD (screener)^f^ | 124 (1.6%) | — | — | — | — |

ADHD, attention-deficit/hyperactivity disorder; ASD, autism spectrum disorder; BPM, Brief Problem Monitor; CBCL, Child Behavior Checklist; K-SADS, Kiddie Schedule for Affective Disorders and Schizophrenia; SD, standard deviation; —, not available. Year 4 reflects a partial data release.

^a^ Assigned with ADMIXTURE (K = 5) against 1000 Genomes Phase 3 reference populations (Table S1).

^b^ Percentages are calculated among participants with outcome data at each timepoint (Table S6).

^c^ Parent-reported K-SADS-COMP ADHD diagnosis. Not available at Years 3 and 4, as ABCD adopted K-SADS 2.0 at the 3-year follow-up, which did not provide this diagnosis.

^d^ Parent-rated CBCL DSM-5 ADHD scale T ≥ 65, or a K-SADS ADHD diagnosis with no bipolar disorder, mania, hypomania, or psychosis, teacher-rated BPM attention T ≥ 65, and parent-rated CBCL attention problems T ≥ 65. At Years 3 and 4, cases were defined by the CBCL criterion only. The two ADHD outcomes overlap but are not nested (supplemental methods 2).

^e^ Summed CBCL Withdrawn/Depressed, Social Problems, and Thought Problems T-scores ≥ 195.

^f^ Parent-reported lifetime ASD diagnosis on the eligibility screener, a single cross-sectional classification.
