## Supplementary material for "Dissecting the shared genetic architecture between autoimmune traits and neurodivergence": S. Text, S.Tables 1-11

**Supplemental Information**

**Supplemental methods**

1. Genotyping and quality control

2. Definition of attention deficit/hyperactivity disorder (ADHD) outcomes

3. Genome-wide polygenic scoring

4. Conjunctional false discovery rate

5. Pathway polygenic scores

6. Mendelian randomization

**Supplemental tables**

**Table S1.** ADMIXTURE component assignments and ancestry classification thresholds for five super-populations.

**Table S2.** Swedish adaptation of the International Classification of Diseases, Tenth Revision (ICD-10-SE) codes used to define parental prenatal autoimmune disorder exposures in the Swedish National Patient Register.

**Table S3.** Genome-wide association study summary statistics used for study analyses, by condition and ancestry, with source population and covariate adjustment.

**Table S4.** Descriptive statistics for immune-related condition polygenic scores in the ABCD Study, by genetic ancestry group.

**Table S5.** Availability of ancestry-matched genome-wide association study (GWAS) summary statistics for polygenic scoring, by autoimmune condition and ABCD ancestry group.

**Table S6.** Analytic sample sizes and neurodevelopmental outcome case counts by genetic ancestry and timepoint in the ABCD Study.

**Table S7.** Associations between autoimmune polygenic scores and neurodevelopmental outcomes in the ABCD Study: full primary (matched polygenic score) results by ancestry and neurodevelopmental outcome.

**Table S8.** Associations between polygenic scores for Addison's disease, dermatitis herpetiformis, and urethritis and neurodevelopmental outcomes in the ABCD Study.

**Table S9.** Associations between polygenic scores and neurodevelopmental outcomes for conditions lacking ancestry-matched GWAS in African and admixed American participants: cross-validation sensitivity analysis.

**Table S10.** Cross-ancestry meta-analysis of polygenic score associations: ancestry-matched scores only.

**Table S11.** Cross-ancestry meta-analysis of polygenic score associations: ancestry-matched scores plus cross-validation-selected scores where no matched GWAS was available.

**Table S12.** SNP-level conjunctional false discovery rate results for autoimmune–neurodevelopmental pairs validated in polygenic score analyses.

**Table S13.** Competitive pathway polygenic score associations using full gene sets, by autoimmune condition, neurodevelopmental outcome, and timepoint.

**Table S14.** Competitive pathway polygenic score associations using gene sets restricted to conjFDR shared loci, by outcome and timepoint.

**Table S15.** Bidirectional Mendelian randomization of immune-related conditions and neurodevelopmental disorders.

**Supplemental references**

**Supplemental Methods**

1. Genotyping and quality control

1.1 Genotyping and release-level quality control

Participants were genotyped at the Rutgers University Cell and DNA Repository from predominantly saliva and additionally blood, on the Affymetrix Axiom Smokescreen Array, processed at 96 samples per plate, including two controls. Genotypes were called from raw intensities using Affymetrix Power Tools (version not reported by the consortium) and the Affymetrix Best Practice Workflow, aligned to GRCh37. Blood and saliva samples were batch-processed separately, with batch sizes of approximately 250 for blood and 2,500–4,500 for saliva, and pass/fail status determined separately within each batch, yielding approximately 590,000 recommended variants per batch.^1^

Cohort-level quality control was performed by the ABCD Data Analysis, Informatics and Resource Center: samples were sorted by genotype call rate and only the highest-call-rate sample per participant retained; samples with more than 20% missing calls and variants with more than 10% missingness were excluded; and samples showing implausible relatedness (related to more than 100 individuals by identity-by-state) were removed as likely genotyping errors. Genotype-determined sex was not used for sample filtering. Quality control performed by ABCD prior to release is described in full by Fan et al.,^2^ which documents release 4.0; the pipeline is unchanged in release 5.1.

Release 5.1 provides two genotype datasets: the Smokescreen array data (GRCh37; 463,346 variants, 10,712 individuals) and the same data imputed against the TOPMed reference panel (GRCh38; 11,280,490 variants). We used the array data for relatedness estimation and principal component derivation, matching the dataset ABCD used in its own pipeline so that our results are comparable with originally provided data, and the larger imputed data for ancestry-stratified quality control and polygenic scoring. Additional quality control followed published recommendations for ancestrally diverse samples.^3^ Where the step of the process is not labelled as conducted with specific software, we have used an R package listed, implemented in R v4.4.1.

1.2 Imputation quality

The released TOPMed-imputed PLINK binaries were generated by the ABCD Data Analysis, Informatics and Resource Center using the published conversion pipeline (https://www.github.com/cmig-research-group/TOPMED_Imputation_Scripts), which imports imputed dosages at a best-guess genotype certainty threshold of 0.9 in PLINK2^4^ (*plink2 --import-dosage-certainty 0.9*) and removes duplicate and triallelic variants. No variant-level imputation quality (R^2^) filter was applied by ABCD or in the present study; R^2^ values are distributed with the imputed VCFs but are not provided in the PLINK binaries used in the current study. Because genotypes failing the 0.9 certainty threshold are set to missing, poorly imputed variants accumulate missingness and are removed by our variant missingness filter (>5%, detailed below), which acts as an indirect quality filter. This is a coarser control than an R^2^ threshold: a variant may be imputed with low accuracy yet still produce confident best-guess calls, particularly at common variants, and such variants pass a missingness filter. The minor allele frequency threshold removes the low-frequency variants where the two criteria diverge most. Analyses used best-guess hard calls rather than dosages, as provided by ABCD.

1.3 Initial data filtering

Using PLINK2, we excluded variants with >5% missingness, samples with >2% missingness, and variants with minor allele frequency <0.01, restricting analyses to autosomes. We retained the major histocompatibility complex, given its large contribution to common-variant autoimmune liability;^5^ high-linkage-disequilibrium regions were excluded from principal component analysis only. Hardy-Weinberg filtering was deferred until after ancestry assignment, so that exclusions reflect genotyping error rather than allele frequency differences between ancestry groups. Genotype missingness did not differ materially across the nine genotyping batches or 21 collection sites (site-level range 0.35–0.47%), so no batch- or site-level exclusions were applied.

1.4 Principal components and relatedness

Principal components and relatedness were estimated on LD-pruned Smokescreen data without 1000 Genomes reference samples, so that the component space reflected structure within ABCD rather than distances to external reference populations. LD pruning used *SNPRelate* v1.36.0^6^ (correlation method, 10 Mb sliding window, r^2^ = 0.1), matching the parameters used by ABCD in its own GENESIS-based pipeline. High-linkage-disequilibrium regions were specified for exclusion prior to pruning, and come from a list originally provided by Anderson and colleagues (2010).^7^

Pairwise kinship coefficients were estimated using the KING-robust algorithm implemented in *SNPRelate*, and the resulting matrix converted to symmetric form for compatibility with GENESIS. Principal components were derived using PC-AiR (*GENESIS* v2.34.0^8^), which accounts for both population structure and relatedness by partitioning the sample into unrelated and related subsets, computing components on the unrelated subset, and projecting values for related individuals from genetic similarity. PC-AiR was run with a default GENESIS kinship threshold of 0.0221, and a divergence threshold of −0.0221. Fifty components were retained initially; the first five were used as covariates.

Relatedness was re-estimated using *PC-Relate*, which conditions relatedness estimates on principal components and is therefore robust to ancestry differences between individuals. *PC-Relate* was run using the first two PC-AiR components and the PC-AiR-derived unrelated set as the training sample. From its output we derived pairwise kinship coefficients, identity-by-descent probabilities (k0, k1, k2), and π̂ (k2 + 0.5 × k1, following PLINK's definition; https://www.cog-genomics.org/plink/1.9/formats). Participants with π̂ > 0.2,^3^ corresponding to second-degree or closer relatives, were excluded, since relatedness and cryptic relatedness inflate polygenic score–phenotype association estimates.^9,10^

A parallel principal components analysis was conducted on the same LD-pruned data merged with the 1000 Genomes Phase 3 reference panel,^11^ to validate the ancestry assignment below. In that analysis, PC-AiR classified 10,205 of 13,216 merged samples as unrelated, of which 7,782 were ABCD participants.

1.5 Ancestry assignment

LD-pruned data were merged with the 1000 Genomes Phase 3 reference panel; multi-allelic variants flagged during merging were excluded iteratively until merging succeeded. *ADMIXTURE* v1.3.0^12^ was run across K, the number of assumed ancestral populations = 1–10 with 10-fold cross-validation. Cross-validation error declined from K = 1 (0.538) to K = 9 (0.499) with little improvement beyond K = 7, and K = 5 was selected to additionally correspond to the five 1000 Genomes continental super-populations. Component-to-ancestry mapping and classification thresholds were determined by maximizing correct classification of reference samples (Table S1), and participants were assigned hierarchically in the order South Asian, East Asian, African, European, admixed American, with admixed American as the default for participants meeting no other threshold.

**Table S1.** ADMIXTURE component assignments and ancestry classification thresholds for five super-populations.

| **Component** | **Ancestry** | **Threshold** | **Reference sample classification** |
| --- | --- | --- | --- |
| V1 | Admixed American (AMR) | > 0.05 | 346/347 exceeded threshold |
| V2 | East Asian (EAS) | > 0.70 | 504/504 exceeded threshold |
| V3 | European (EUR) | > 0.88 | 503/503 exceeded threshold; 3 AMR also exceeded |
| V4 | African (AFR) | > 0.40 | 659/661 exceeded threshold; 3 AMR also exceeded |
| V5 | South Asian (SAS) | > 0.50 | 489/489 exceeded threshold; minimal overlap with other populations |

*Note.* Reference samples are 1000 Genomes Project Phase 3 super-populations. Components are unsupervised ADMIXTURE (K = 5) outputs, labelled by which reference super-population loaded onto them. Thresholds were applied hierarchically in the order SAS, EAS, AFR, EUR, AMR.

AMR was the default assignment: participants not meeting any preceding threshold were classified AMR, so the V1 value is a floor rather than a discriminating threshold and is not comparable to the others.

1.6 Ancestry-stratified quality control and analytic sample

Within each of the five ancestry groups separately, the TOPMed-imputed data were filtered as above (>5% variant missingness, >2% sample missingness, MAF <0.01), restricted to autosomes, screened for inbreeding using the F statistic with |F| > 0.2 excluded, and filtered for Hardy-Weinberg equilibrium at p < 1×10^-6^. Sex assigned at birth and genetic sex discordance checks were not possible, as ABCD PLINK files do not contain genetic sex. Participants were included if classified as unrelated, passing ancestry-stratified quality control, and with sex recorded as male or female. Analytic sample sizes by ancestry and timepoint are reported in Table 1 in the main text.

2. Definition of attention deficit/hyperactivity disorder (ADHD) outcomes

We derived two ADHD outcomes at each study timepoint, a diagnosis-based outcome and a symptom-based outcome, using measures from the framework of Cordova and colleagues.^13^ Each was defined cross-sectionally, and children not meeting the case definition at a given timepoint served as controls for that outcome.

**ADHD diagnosis.** Children were classified as cases if a parent-reported K-SADS-COMP composite diagnosis of ADHD was present (*ksads_14_853_p* = 1). This definition captures any parent-endorsed ADHD diagnosis, without exclusions for comorbid conditions. It was available at baseline and at the 1- and 2-year follow-ups. ABCD adopted K-SADS 2.0 at the 3-year follow-up, and this version did not provide the diagnosis variable.

**ADHD symptoms**. Children were classified as cases if either of two criteria was met. The first was a parent-rated CBCL DSM-5-oriented ADHD scale T-score of 65 or more (*cbcl_scr_dsm5_adhd_t* ≥ 65), approximately the 93rd percentile in normative samples. The second was a multi-informant route requiring all of the following: the K-SADS-COMP ADHD diagnosis above; no parent-reported bipolar disorder (*ksads_2_830_p*), manic or hypomanic episode (*ksads_1_840_p* to *ksads_1_847_p*), or psychosis (*ksads_4_851_p*); a teacher-rated Brief Problem Monitor attention T-score of 65 or more (*bpm_t_scr_attention_t* ≥ 65); a parent-rated CBCL attention problems T-score of 65 or more (*cbcl_scr_syn_attention_t ≥ 65*).

Because the K-SADS diagnosis was unavailable at the 3- and 4-year follow-ups, cases at those timepoints were defined by the CBCL DSM-5 criterion alone.

This outcome was intended as a stricter, multi-informant definition nested within the diagnosis-based outcome, requiring the CBCL criterion in addition to the diagnostic route. Owing to a coding error identified after analysis, the CBCL DSM-5 criterion was applied as an alternative rather than an additional requirement. We therefore report the outcome as a symptom-based measure, as defined above, rather than as a stricter subset of the diagnosis-based outcome. The two outcomes overlap but are not nested.

3. Genome-wide polygenic scoring

3.1 Summary statistics and harmonisation

We calculated polygenic scores for each of the 20 immune-related conditions using the largest freely available GWAS summary statistics per ancestry group. Sources, sample sizes, ancestries, study settings, phenotype ascertainment, and source-GWAS covariates are given in Table S3, which also documents the ADHD and ASD summary statistics used in the conjunctional FDR, pathway, and Mendelian randomization analyses.

Ancestry-matched panels were assembled wherever available across the five ABCD subsamples. Where source GWAS reported population labels not corresponding directly to the ADMIXTURE-derived groups, labels were mapped to the closest continental group (for example, Hispanic or Latin American GWAS to the admixed American subsample); mappings are recorded in Table S3 and were fixed before any association analysis.

Summary statistics were distributed on mixed genome builds and all were harmonized to GRCh38 to match the TOPMed-imputed ABCD data using *MungeSumstats* v1.13.4,^14^ which performs liftover, allele flipping, and reference-allele alignment. Variants that could not be lifted over, or whose alleles could not be resolved against the reference, were excluded. No *p*-value threshold was applied: all variants surviving harmonization and overlap with the LD reference panel contributed to the scores, with PRS-CS and PRS-CSx shrinking effect sizes continuously rather than selecting a subset, detailed below.

3.2 PRS-CSx and PRS-CS

Both polygenic scoring methods use summary statistics with an external LD reference panel to model local linkage disequilibrium, placing a continuous shrinkage prior on SNP effect sizes that shrinks small effects toward zero while retaining large ones. Unlike clumping-and-thresholding, continuous shrinkage retains the full variant set and allows the data to determine regularization.^15^ PRS-CSx extends PRS-CS by modelling summary statistics from multiple ancestries jointly through a shared prior while allowing population-specific effect sizes and ancestry-matched LD panels, improving prediction in underrepresented populations relative to applying European-derived weights.^16^

We used PRS-CSx v1.1.0 for the 17 conditions with ancestry-matched summary statistics in two or more ancestry groups, and PRS-CS v1.1.0 for the three conditions with a single discovery panel available (Addison disease, dermatitis herpetiformis, urethritis). PRS-CSx was run with *--meta=FALSE*, returning population-specific posterior effect sizes rather than a single meta-analyzed set, so that each ancestry subsample was scored using weights derived from its own matched discovery population rather than a cross-population average dominated by the largest contributing GWAS. Sample sizes were supplied per discovery population via *--n_gwas*. We ran 10,000 Markov chain Monte Carlo (MCMC) iterations with 5,000 burn-in steps which have been shown to improve the estimate stability between runs.^17^ The thinning factor and all other parameters were left at defaults. Scores were generated per chromosome.

The degree of shrinkage is controlled by the global scaling parameter φ, set to 1, applying minimal shrinkage genome-wide under an assumption of high polygenicity, following its application to multi-biobank prediction of schizophrenia,^18^ a polygenic neurodevelopmental disorder. A single value was applied across immune conditions to keep scores comparable, rather than tuning φ per condition due to no independent validation sample available. φ = 1 is less appropriate for conditions whose architecture is concentrated in few large-effect loci rather than infinitesimal, and for conditions with small discovery samples, where minimal shrinkage yields noisier posterior effect estimates.

3.3 Score calculation and standardization

Posterior effect sizes were applied to the TOPMed-imputed genotype data. For each individual *i*, the score was the sum across all *j* autosomal variants of the posterior effect size (β̂ⱼ) multiplied by that individual's genotype (xᵢⱼ), coded 0, 1, or 2 copies of the effect allele under an additive model:

PGSᵢ = Σⱼ β̂ⱼ · xᵢⱼ

Scores were computed in PLINK2 with the *--score sum* flag and summed across autosomes (chromosomes 1–22). Sex chromosomes were not scored. Because the imputed data were converted to hard calls at a certainty threshold of 0.9 (supplemental methods 1.2), scoring used best-guess genotypes rather than dosages.

Scores were standardized to mean 0 and standard deviation 1 separately within each ancestry subsample, so that estimates are interpretable as change in outcome per standard deviation of ancestry-specific polygenic liability. Standardizing within rather than across ancestry prevents mean differences in raw score between groups, which reflect allele frequency differences rather than liability differences, from being read as differences in risk.^3^ Distributional summaries by condition and ancestry are given in Table S4.

For the conditions with a single GWAS discovery panel available, European-derived weights were applied across all five subsamples. Predictive performance in non-European participants is expected to be attenuated owing to differences in linkage disequilibrium structure, allele frequency, and causal effect size,^19^ and these estimates should be interpreted accordingly.

3.4 Cross-validated GWAS panel selection for unmatched ancestries

For conditions with no ancestry-matched GWAS in a given ABCD subsample, applying a single unmatched panel by default would embed an arbitrary choice of discovery population. Instead, the panel was selected empirically. Within each affected subsample, 100 random half-splits were drawn. In each split, every available panel for that condition was used to score the full subsample; incremental Nagelkerke R^2^ against a covariates-only model was computed in one half, the best-performing panel selected, and the association with the outcome estimated in the held-out half. This separates panel selection from effect estimation, so the reported association is not optimistically biased by having chosen the panel on the same data.^20^

We applied this procedure in the African and admixed American subsamples. The East Asian and South Asian subsamples were too small to support reliable half-split cross-validation, and unmatched conditions were not estimated in them. Cross-validated estimates are reported as a sensitivity analysis and were corrected for multiple testing in a pool separate from the primary ancestry-matched analyses.

4. Conjunctional false discovery rate

Shared loci were localized with *cfdr.pleio* v0.0.0.9100,^21^ using the pre-processed reference data distributed with the package, derived from 1000 Genomes Phase 3 on GRCh37 (release 20130502). Summary statistics were therefore harmonized to GRCh37 for this analysis rather than GRCh38. Odds ratios were log-transformed to effect sizes before analysis.

For each pair, a pruning index was initialized over 100 iterations with a fixed random seed (154226) for reproducibility. The conditional FDR was then computed in both directions: the neurodevelopmental trait conditioned on the immune condition, and the immune condition conditioned on the neurodevelopmental trait. The conjunctional FDR is the maximum of the two conditional values at each variant, and is symmetric by construction, so neither trait is designated principal.^22,23^ Variants at conjFDR < 0.05 were taken as shared loci. Both conditional FDR values are retained in the output and are available for inspection of directional asymmetry.

Both neurodevelopmental GWAS draw on the same iPSYCH case–cohort (ASD from births 1981–2005,^24^ ADHD from 1981–2008^25^), with controls randomly sampled from the same nationwide birth cohort. The two principal traits are therefore not independent, and a locus or pathway appearing for both outcomes should not necessarily be treated as two independent observations.

5. Pathway polygenic scores

5.1 Gene set derivation

Gene sets were derived with MAGMA v1.10^26^ as implemented in FUMA v1.8.3,^27^ using MSigDB v2023.1Hs, a ±10 kb gene window, and the 1000 Genomes Phase 3 European panel. Sets were derived both from the full condition GWAS (gene-set p < 0.05) and from the conjunctional FDR shared loci (p < 0.01, stricter given the constrained input). The ±10 kb window applies to this MAGMA step only, not to variant-to-set assignment in PRSet (supplemental methods 5.2). The MAGMA analysis included protein coding genes and did not exclude the MHC region.

Because the conjunctional FDR output is on GRCh37 and PRSet scoring uses the GRCh38 target data, shared loci were lifted to GRCh38 before gene set construction.

5.2 Score construction

PRSet, implemented in PRSice-2, partitions genetic liability into set-specific components by restricting score construction to variants annotated to the genes in a given set.^28^ Unlike the genome-wide scores in supplemental methods 3.3, PRSet uses clumped raw GWAS effect sizes (β̂ⱼ^GWAS) rather than continuous-shrinkage posteriors, and clumps within each gene set separately rather than genome-wide. For gene set *S* and individual *i*:

PGS(S)ᵢ = Σ{j∈S} β̂ⱼ^GWAS · xᵢⱼ

Variants were assigned to sets by physical position against Ensembl GRCh38 release 113 annotations, using the exon, gene, protein coding, and CDS features. No flanking window was applied, so assignment is to annotated feature boundaries. Variants annotated to genes appearing in more than one set contribute to each; pathway scores are therefore not independent, and overlapping sets yield correlated scores.

Clumping was performed at r² < 0.1 within 1000 kb with no p-value pre-filter (*--clump-p 1*), against the ABCD European subsample as its own LD reference, no external panel having been supplied. Clumping against the target sample makes the retained variant set sample-dependent and slightly optimistic. All clumped variants annotated to a set were retained regardless of association strength (*--bar-levels 1*), since PRSet is designed for set-level rather than threshold-optimized scoring.

Scores were generated in two passes: a first pass with *--no-regress* to write the deduplicated variant list, and a second pass restricted to that list with *--extract*. Only deduplicated variants entered the scores. Pathway scores were analyzed on the raw summed scale returned by PRSet. Regression coefficients are therefore not comparable across pathways, since their magnitude scales with the number of variants in the set; incremental Nagelkerke R^2^ is the comparable quantity and is reported alongside.

5.3 Association testing

Competitive p-values were computed over 10,000 permutations against size-matched random genic sets, with incremental Nagelkerke R^2^ reported against a covariates-only model. Associations were estimated within PRSet by logistic regression on age, sex, and the first five PC-AiR components, in European-ancestry participants only. Participants missing the outcome at a given occasion were coded missing and excluded from that occasion.

6. Mendelian randomization

6.1 Instruments

Analyses were two-sample and bidirectional, using the source GWAS documented in Table S3 rather than ABCD participants. Every condition was tested against both outcomes in each direction. Testing was not restricted to pairs associated at the polygenic stage. Summary statistics were on GRCh37, and clumping used a 1000 Genomes Phase 3 European reference panel on the same build.

Instruments were independent genome-wide significant variants (p < 5×10^-8^) clumped at r^2^ < 0.001 within 10,000 kb using *TwoSampleMR* v0.7.4^29^ and *ieugwasr* v1.1.0^30^ We performed clumping locally with PLINK2 against the 1000 Genomes Phase 3 European reference panel. Effect allele frequencies missing from source files were imputed from the reference panel. Where PLINK produced no output file because too few variants survived clumping (arising when a condition has very few genome-wide significant variants), independence was instead established directly from the pairwise LD matrix computed against the same reference panel, retaining variants greedily in order of significance at r² < 0.001. Palindromic variants with MAF ≥ 0.42 were set to missing during harmonization. Harmonization followed *TwoSampleMR* defaults.^29,31^

Instrument strength was assessed by the per-variant Wald F statistic, the square of the ratio of each variant's estimated effect on the exposure (β) to its standard error (SE), or (β/SE)^2^, with instruments at F ≤ 10 removed. The F > 10 convention derives from the weak-instrument literature. We applied this per variant, noting that the 1/F bias approximation is derived for the joint regression of exposure on instruments rather than for individual variants.^32^ An R^2^-based F statistic was also computed and is reported in Table S15D but was not used for filtering. Sample sizes were supplied from Table S3 where absent from the summary statistics file, using the effective sample size 4/(1/n_cases_ + 1/n_controls_) rather than the raw total, since case–control ratios ranged from approximately 1:2 (Crohn disease) to approximately 1:11,750 (Behçet syndrome) and the raw total inflates apparent variance explained in unbalanced designs. Steiger filtering retained instruments explaining more variance in the exposure than the outcome.^33^ Pairs with fewer than three instruments after filtering were not analyzed.

*TwoSampleMR* harmonization excludes variants with multiallelic suffixed identifiers or non-ACGT alleles. In the ASD summary statistics this removed 13 genome-wide significant variants (2 and 11, respectively; Table S15H). Two independent ASD instruments survived clumping, so the ASD-to-condition direction could not be tested. This reflects both the number of loci detectable in the discovery GWAS and these exclusions, and should not be read as evidence of absent effect.

6.2 Estimators and their assumptions

Mendelian randomization identifies a causal effect only under relevance, independence (exchangeability), and exclusion restriction.^34^ Only relevance is directly testable.^35^ F statistics were computed for all instruments and every instrument exceeded the conventional threshold of 10, as expected given selection at p < 5×10^-8^; no instrument was removed on this basis.

Independence cannot be verified; population stratification, one route to violation, was addressed by restricting analyses to European-ancestry samples and, where reported by the source GWAS, adjustment for principal components (Table S3). Exclusion restriction likewise cannot be verified directly and was instead addressed by examining sensitivity to different forms of violation using the estimators and diagnostics below.

Each estimator identifies a causal effect under a different condition on exclusion restriction. Inverse-variance weighting assumes all instruments are valid, or that pleiotropic effects average to zero.^36^ The weighted median is consistent when at least half the weight comes from valid instruments^37^ and the weighted mode when the largest cluster of instrument-wise estimates arises from valid instruments.^38^ MR-Egger allows directional pleiotropy provided instrument strength is independent of direct effects (InSIDE),^36^ and additionally assumes the SNP–exposure associations are known without measurement error (NOME). NOME violation attenuates the Egger slope toward the null and inflates its intercept, and Egger has low power and is sensitive to instrument count.^36,39^ NOME was assessed by I^2^_GX_,^39^ computed from the SNP–exposure estimates with effects oriented positive as in Egger regression; values approaching 1 indicate negligible dilution. Per-pair I^2^_GX_ values are given in Table S15A and S15B. MR-PRESSO assumes a valid majority, and its outlier test assumes pleiotropic variants are a detectable minority whose removal recovers a consistent estimate.^40^ CAUSE models correlated pleiotropy through a shared factor acting on an estimated proportion *q* of variants, and distinguishes this from causation, under which the shared effect acts on all variants.^41^ Steiger filtering concerns the direction of effect rather than instrument validity, and assumes variance explained is estimated comparably in both samples.^33^ Because these conditions differ, a spurious association would have to survive violations of a different kind in each; MR-PRESSO is reported as the primary estimate, with the remaining estimators reported alongside it to bound sensitivity rather than as alternatives to be selected among. MR-PRESSO requires at least four instruments and was not estimated for pairs with three. MR-Egger and the weighted mode return estimates at three instruments, but with one residual degree of freedom the Egger estimate is uninformative (for example, ADHD to Behçet syndrome: β = 2.13, SE = 49.1), and these should not be read as evidence of effect.

CAUSE reports a posterior for the causal effect γ alongside a comparison of the sharing and causal models. These answer different questions. The causal model is the sharing model with γ freed, so the posterior for γ is conditional on the causal model holding, and its credible interval may exclude zero while the model comparison provides no evidence that the causal model predicts the data better than a shared factor acting on a proportion q of variants. Ankylosing spondylitis to ADHD illustrates this: the causal model gives γ = −0.01 (95% CI −0.02, −0.004), but the sharing model explains the same data with η = −0.01 (−0.02, −0.01) acting on q = 0.73 of variants, and the expected log pointwise predictive density does not distinguish them (p = 0.089). The model comparison is therefore the inferential quantity throughout, and γ credible intervals are reported in Table S15A and S15B as a description of effect magnitude under the causal model rather than as a test of a non-zero effect.

6.3 Primary and secondary estimation

The primary estimator was MR-PRESSO v1.0, run with 10,000 simulated distributions, outlier and distortion tests enabled, and a significance threshold of 0.05. Both the raw and outlier-corrected estimates are reported; the corrected estimate is the primary result where the global test was significant.

CAUSE v1.2.0 was run on its own variant set rather than the clumped instruments, as the method requires variants across the effect-size distribution to estimate the pleiotropy mixture. Overlapping variants between exposure and outcome were merged, nuisance parameters estimated from a random genome-wide sample of up to one million variants (seed 2026), and the remainder filtered to p < 1×10⁻³ and LD-pruned at r² = 0.1 within 10,000 kb against the same European panel. Pairs with fewer than 100 overlapping variants, or fewer than three genome-wide significant instruments, were not analyzed. CAUSE was run with priors qalpha = 1 and qbeta = 2, in place of the package default and the Beta(1, 10) prior used by Morrison and colleagues. This places more prior mass on a large proportion of variants acting through a shared factor (prior median q = 0.29 versus 0.07 under the default). Because the sharing model can only account for effect-size correlation through a shared factor acting on a proportion q of variants, a more permissive prior on q makes the sharing model a stronger competitor and the comparison in favour of the causal model correspondingly more demanding. Pairs reported here as consistent with a causal effect therefore did so under a conservative specification. The converse also holds: pairs reported as showing no evidence for the causal model were assessed under a prior that favours the sharing model, and this applies with most force to the six pairs whose posterior median q under the sharing model exceeded 0.5. Posterior medians of q under the causal model lay close to the prior median for nearly all pairs, indicating that q was weakly identified, and these values are reported as model output rather than as estimates of the extent of correlated pleiotropy.

Cochran's Q was computed for all pairs to test heterogeneity among instrument-wise estimates, and leave-one-out IVW estimates were computed for all analyzed pairs (Table S15E) to identify whether individual variants drove heterogeneity or the overall estimate.

6.4 Multiple testing

Benjamini-Hochberg correction was applied within each direction across all analyzed condition–outcome pairs (21 condition-to-outcome and 15 ADHD-to-condition), to a single primary estimate per pair: the MR-PRESSO outlier-corrected estimate where the global test was significant and outliers were identified, the raw MR-PRESSO estimate otherwise, or the IVW estimate where MR-PRESSO could not be estimated (fewer than four instruments). CAUSE model comparisons were corrected separately. Correction pools the two neurodevelopmental outcomes within a direction. Tests within a direction are not fully independent. In the ADHD-to-condition direction, all pairs share a single set of 26 instruments and therefore a common set of SNP–exposure estimates, and several of the outcome phenotypes are potentially clinically overlapping presentations (abdominal pain, dysuria, polyuria, cystitis, urinary tract infection). Benjamini-Hochberg control is valid under positive dependence of this kind, so no adjustment to the reported q values is required, but the effective number of independent tests is smaller than the nominal count and the two surviving associations should not be treated as fully separate findings.

6.5 Sample overlap

We assume that no cohort contributes to both an exposure and an outcome GWAS, given that the immune conditions derive from veteran, volunteer, and hospital biobanks in the UK and the US, while the neurodevelopmental outcomes from Danish and Icelandic registry samples and the PGC. Participant overlap, which biases two-sample estimates toward the confounded observational association, is therefore not expected.

**Table S2.** Swedish adaptation of the International Classification of Diseases, Tenth Revision (ICD-10-SE) codes used to define parental prenatal autoimmune disorder exposures in the Swedish National Patient Register.

| **Organ System** | **Disorder** | **ICD-10-SE Codes** |
| --- | --- | --- |
| **Endocrine, Nutritional, and Metabolic** | | |
|  | Type 1 diabetes mellitus | E10 |
|  | Hypothyroidism / autoimmune thyroiditis myxoedema | E03.5, E03.9 |
|  | Thyrotoxicosis (Graves disease) | E05, E05.5, E05.9 |
|  | Thyroiditis | E06.3, E06.5 |
|  | Addison’s disease | E27.1, E27.2 |
|  | Autoimmune polyglandular syndrome | E31 |
| **Musculoskeletal and Connective Tissue** | | |
|  | Reactive arthritis | M02.3, M02.8, M02.9 |
|  | Rheumatoid arthritis, seropositive | M05 |
|  | Rheumatoid arthritis, seronegative | M06 |
|  | Juvenile idiopathic arthritis | M08, M08.1, M08.2, M08.3, M08.4 |
|  | Ankylosing spondylitis | M45 |
|  | Polyarteritis nodosa and related conditions | M30, M30.1, M30.2, M30.3, M30.8 |
|  | Necrotizing vasculopathies (including Wegener granulomatosis, microscopic polyangiitis) | M31.1, M31.3, M31.7 |
|  | Giant cell arteritis | M31.5, M31.6, M35.3 |
|  | Systemic lupus erythematosus | M32 |
|  | Polymyositis and dermatomyositis | M33, M33.1, M33.2, M33.9 |
|  | Systemic sclerosis | M34, M34.1, M34.2, M34.8, M34.9 |
|  | Sjögren syndrome | M35 |
|  | Mixed connective tissue disease | M35.1 |
|  | Behçet syndrome | M35.2 |
| **Dermatological** | | |
|  | Pemphigus vulgaris | L10 |
|  | Bullous pemphigoid | L12, L12.1, L12.2, L12.3, L12.8, L12.9 |
|  | Dermatitis herpetiformis | L13 |
|  | Psoriasis | L40, L40.1, L40.2, L40.3, L40.4, L40.5, L40.8, L40.9 |
|  | Alopecia areata | L64, L64.8 |
|  | Vitiligo | L80 |
| **Haematological** | | |
|  | Pernicious anemia | D51 |
|  | Autoimmune hemolytic anemia | D59, D59.1 |
|  | Immune thrombocytopenic purpura | D69.3 |
|  | Henoch-Schönlein purpura | D69 |
|  | Sarcoidosis | D86, D86.1, D86.2, D86.3, D86.8, D86.9 |
| **Neurological** | | |
|  | Acute disseminated encephalomyelitis | G04, G04.1, G04.2, G04.8, G04.9 |
|  | Anti-NMDA receptor encephalitis | G13.1 |
|  | Multiple sclerosis | G35 |
|  | Neuromyelitis optica | G36, G36.1, G36.8, G36.9 |
|  | Guillain-Barré syndrome | G61, G61.1, G61.8, G61.9 |
|  | Myasthenia gravis | G70 |
| **Digestive** | | |
|  | Primary biliary cirrhosis | K74.3 |
|  | Crohn disease | K50, K50.1, K50.8, K50.9 |
|  | Ulcerative colitis | K51, K51.2, K51.3, K51.4, K51.5, K51.8, K51.9 |
|  | Celiac disease | K90 |
| **Circulatory** | | |
|  | Acute rheumatic fever | I00 |
|  | Rheumatic fever with heart involvement | I01, I01.1, I01.2, I01.8, I01.9 |
|  | Rheumatic chorea | I02, I02.9 |
| **Urinary** | | |
|  | IgA nephropathy, acute nephritic syndrome | N00 |
|  | IgA nephropathy, rapidly progressive nephritic syndrome | N01 |
|  | IgA nephropathy, chronic nephritic syndrome | N03 |
|  | IgA nephropathy, unspecified nephritic syndrome | N05 |
|  | Cystitis | N30, N30.1, N30.2, N30.3, N30.4, N30.8, N30.9 |
|  | Neuromuscular dysfunction of bladder | N31, N31.1, N31.2, N31.8, N31.9 |
|  | Other disorders of bladder | N32, N32.1, N32.2, N32.3, N32.4, N32.8, N32.9 |
|  | Bladder disorders in diseases classified elsewhere | N33, N33.8 |
|  | Urethritis and urethral syndrome | N34, N34.1, N34.2, N34.3 |
|  | Urethral stricture | N35, N35.1, N35.8, N35.9 |
|  | Other disorders of urethra and urinary tract | N36, N36.1, N36.2, N36.3, N36.8, N36.9 |
|  | Urethral disorders in diseases classified elsewhere | N37, N37.8 |
|  | Other disorders of urinary system | N39, N39.1, N39.2, N39.3, N39.4, N39.8, N39.9 |
| **Male Genital** | | |
|  | Hyperplasia of prostate | N40 |
|  | Inflammatory diseases of prostate | N41, N41.1, N41.2, N41.3, N41.8, N41.9 |
| **Abdominal and Pelvic Pain** | | |
|  | Abdominal and pelvic pain | R10.2, R10.3 |
| **Symptoms Involving the Urinary System** | | |
|  | Dysuria | R30, R30.1 |
|  | Hematuria | R31 |
|  | Urinary incontinence, unspecified | R32 |
|  | Retention of urine | R33 |
|  | Anuria and oliguria | R34 |
|  | Polyuria | R35 |
|  | Urethral discharge | R36 |
|  | Other and unspecified urinary symptoms | R39, R39.1, R39.2, R39.8 |

ICD-10-SE, Swedish adaptation of the International Classification of Diseases, Tenth Revision.

**Table S3.** Genome-wide association study summary statistics used for study analyses, by condition and ancestry, with source population and covariate adjustment.

| **Condition** | **Parental diagnosis (register analysis)** | **Phenotype family** | **GWAS phenotype ascertainment** | **Ancestry (as reported in source)** | **Cohort** | **Source population and setting** | **Year** | **Cases (N)** | **Controls (N)** | **Covariates in source GWAS** |
| --- | --- | --- | --- | --- | --- | --- | --- | --- | --- | --- |
| **Dermatitis herpetiformis** | Maternal | Dermatological | ICD-10 L12 | European | [FinnGen](https://r12.finngen.fi/pheno/L12_DERMATHERP) | Finnish biobank participants with national registry linkage (2017–2023); median age 53 y; 56% women | 2024 | 661 | 497,946 | Age, sex, 10 PCs, genotyping batch |
| **Polyuria** | Maternal | Urinary symptoms | Phecode 599.5 | European | [MVP, UKB](https://platlas.cels.anl.gov/gwas/Phe_599_5) | MVP: US veterans in VHA care, launched 2011; 8.8% women; mean age 61.9 y. UKB: volunteers aged 40–69 recruited across England, Scotland and Wales (2006–2010); 54% women; 86% urban-resident; healthy-volunteer bias | 2025 | 36,252 | 777,820 | MVP: age, sex, 10 population-specific PCs. UKB: not reported in source |
|  |  |  |  | African | [MVP, UKB](https://platlas.cels.anl.gov/gwas/Phe_599_5) | MVP: US veterans in VHA care, launched 2011; 8.8% women; mean age 61.9 y. UKB: volunteers aged 40–69 recruited across England, Scotland and Wales (2006–2010); 54% women; 86% urban-resident; healthy-volunteer bias | 2025 | 10,195 | 106,562 | MVP: age, sex, 10 population-specific PCs. UKB: not reported in source |
|  |  |  |  | East Asian | [TPMI](https://pheweb.ibms.sinica.edu.tw/pheno/599.5) | Hospital-based recruitment at 16 medical centers across Taiwan from July 2019; Han Chinese; EMR-linked. Analysis sample 486,956 (55% women); mean age 57.4 y (men), 54.9 y (women) | 2025 | 10,510 | 306,175 | Sex, standardized age, standardized age², age × sex, age² × sex, recruitment site, genotyping array, log_10_(EMR record count), 10 PC-AiR PCs |
| **Hypothyroidism** | Maternal | Endocrine, nutritional and metabolic | Phecode 244 | European | [MVP, UKB](https://platlas.cels.anl.gov/gwas/Phe_244) | MVP: US veterans in VHA care, launched 2011; 8.8% women; mean age 61.9 y. UKB: volunteers aged 40–69 recruited across England, Scotland and Wales (2006–2010); 54% women; 86% urban-resident; healthy-volunteer bias | 2025 | 81,218 | 777,355 | MVP: age, sex, 10 population-specific PCs. UKB: not reported in source |
|  |  |  |  | African | [MVP, UKB](https://platlas.cels.anl.gov/gwas/Phe_244) | MVP: US veterans in VHA care, launched 2011; 8.8% women; mean age 61.9 y. UKB: volunteers aged 40–69 recruited across England, Scotland and Wales (2006–2010); 54% women; 86% urban-resident; healthy-volunteer bias | 2025 | 7,747 | 118,556 | MVP: age, sex, 10 population-specific PCs. UKB: not reported in source |
|  |  |  |  | East Asian | [TPMI](https://pheweb.ibms.sinica.edu.tw/pheno/244) | Hospital-based recruitment at 16 medical centers across Taiwan from July 2019; Han Chinese; EMR-linked. Analysis sample 486,956 (55% women); mean age 57.4 y (men), 54.9 y (women) | 2025 | 8,179 | 302,327 | Sex, standardized age, standardized age², age × sex, age² × sex, recruitment site, genotyping array, log₁₀(EMR record count), 10 PC-AiR PCs |
| **Abdominal and pelvic pain** | Maternal and paternal | Digestive system and abdomen | Phecode 785 | European | [MVP, UKB](https://platlas.cels.anl.gov/gwas/Phe_785) | MVP: US veterans in VHA care, launched 2011; 8.8% women; mean age 61.9 y. UKB: volunteers aged 40–69 recruited across England, Scotland and Wales (2006–2010); 54% women; 86% urban-resident; healthy-volunteer bias | 2025 | 136,557 | 672,289 | MVP: age, sex, 10 population-specific PCs. UKB: not reported in source |
|  |  |  |  | African | [MVP, UKB](https://platlas.cels.anl.gov/gwas/Phe_785) | MVP: US veterans in VHA care, launched 2011; 8.8% women; mean age 61.9 y. UKB: volunteers aged 40–69 recruited across England, Scotland and Wales (2006–2010); 54% women; 86% urban-resident; healthy-volunteer bias | 2025 | 31,169 | 78,247 | MVP: age, sex, 10 population-specific PCs. UKB: not reported in source |
|  |  |  |  | East Asian | [TPMI](https://pheweb.ibms.sinica.edu.tw/pheno/785) | Hospital-based recruitment at 16 medical centers across Taiwan from July 2019; Han Chinese; EMR-linked. Analysis sample 486,956 (55% women); mean age 57.4 y (men), 54.9 y (women) | 2025 | 20,374 | 306,261 | Sex, standardized age, standardized age², age × sex, age² × sex, recruitment site, genotyping array, log₁₀(EMR record count), 10 PC-AiR PCs |
|  |  |  |  | Admixed American | [MVP, UKB](https://platlas.cels.anl.gov/gwas/Phe_785) | MVP: US veterans in VHA care, launched 2011; 8.8% women; mean age 61.9 y. UKB: volunteers aged 40–69 recruited across England, Scotland and Wales (2006–2010); 54% women; 86% urban-resident; healthy-volunteer bias | 2025 | 13,989 | 37,735 | MVP: age, sex, 10 population-specific PCs. UKB: not reported in source |
|  |  |  | ICD-10 R10 | South Asian | [Pan-UKB](https://gwas.mrcieu.ac.uk/datasets/ukb-e-R10_CSA/) | UK Biobank participants (recruited 2006–2010, aged 40–69, 54% women), ancestry-stratified reanalysis (2020) | 2020 | 958 | 7,918 | Age, sex, age × sex, age², age² × sex, first 10 genotype PCs |
| **Other disorders of urinary system** | Maternal | Urinary | Phecode 599 | European | [MVP, UKB](http://platlas.cels.anl.gov/gwas/Phe_599) | MVP: US veterans in VHA care, launched 2011; 8.8% women; mean age 61.9 y. UKB: volunteers aged 40–69 recruited across England, Scotland and Wales (2006–2010); 54% women; 86% urban-resident; healthy-volunteer bias | 2025 | 97,273 | 708,146 | MVP: age, sex, 10 population-specific PCs. UKB: not reported in source |
|  |  |  |  | African | [MVP, UKB](http://platlas.cels.anl.gov/gwas/Phe_599) | MVP: US veterans in VHA care, launched 2011; 8.8% women; mean age 61.9 y. UKB: volunteers aged 40–69 recruited across England, Scotland and Wales (2006–2010); 54% women; 86% urban-resident; healthy-volunteer bias | 2025 | 25,714 | 85,402 | MVP: age, sex, 10 population-specific PCs. UKB: not reported in source |
|  |  |  |  | East Asian | [TPMI](https://pheweb.ibms.sinica.edu.tw/pheno/599) | Hospital-based recruitment at 16 medical centers across Taiwan from July 2019; Han Chinese; EMR-linked. Analysis sample 486,956 (55% women); mean age 57.4 y (men), 54.9 y (women) | 2025 | 25,289 | 306,175 | Sex, standardized age, standardized age², age × sex, age² × sex, recruitment site, genotyping array, log₁₀(EMR record count), 10 PC-AiR PCs |
| **Type 1 diabetes mellitus** | Maternal and paternal | Endocrine, nutritional and metabolic | Phecode 250.1 | European | [MVP, UKB](https://platlas.cels.anl.gov/gwas/Phe_250_1) | MVP: US veterans in VHA care, launched 2011; 8.8% women; mean age 61.9 y. UKB: volunteers aged 40–69 recruited across England, Scotland and Wales (2006–2010); 54% women; 86% urban-resident; healthy-volunteer bias | 2025 | 20,221 | 814,948 | MVP: age, sex, 10 population-specific PCs. UKB: not reported in source |
|  |  |  |  | African | [MVP, UKB](https://platlas.cels.anl.gov/gwas/Phe_250_1) | MVP: US veterans in VHA care, launched 2011; 8.8% women; mean age 61.9 y. UKB: volunteers aged 40–69 recruited across England, Scotland and Wales (2006–2010); 54% women; 86% urban-resident; healthy-volunteer bias | 2025 | 6,573 | 115,203 | MVP: age, sex, 10 population-specific PCs. UKB: not reported in source |
|  |  |  | ICD-10 E10 | East Asian | [BBJ](https://pheweb.jp/pheno/T1D) | Hospital-based Japanese patients with ≥1 of 47 target diseases; not a general-population sample | 2021 | 1,219 | 132,032 | Age, age², sex, age × sex, age² × sex, top 20 principal components |
|  |  |  | Phecode 250.1 | Hispanic or Latin American | [MVP](https://www.ebi.ac.uk/gwas/studies/GCST90475659) | US veterans in Veterans Health Administration care; launched 2011; 8.8% women by clinical records; mean age 61.9 y | 2024 | 2,295 | 55,134 | Age, sex, 10 population-specific PCs |
| **Psoriasis** | Maternal | Dermatological | UKB composite: self-report (FID 20002: 1453, 1477); medication (FID 20003, ~170 codes); HES ICD-10 L40 (all subcodes); primary care Read v2 (M16 chapter + M07y0, M143., Myu3., Myu30, N0452) and CTV3 (M-codes, X506T–X506v, X701t–X7028, Xa-codes). Full lists in source [Supplementary Data 23](https://media.springernature.com/original/springer-static/esm/art%3A10.1038%2Fs41467-025-56719-8/MediaObjects/41467_2025_56719_MOESM3_ESM.xlsx). | European | [Psoriasis multi-cohortᶜ](https://www.ebi.ac.uk/gwas/studies/GCST90472771) | Clinically ascertained and biobank psoriasis cases; multinational | 2025 | 36,466 | 458,078 | Contributing cohorts analyzed separately with cohort-specific covariates (1–20 genotype PCs; some additionally site indicators, imputation batch, array type, sex or birth year); see note d |
|  |  |  | Phecode 696 | African American or Afro-Caribbean | [MVP](https://www.ebi.ac.uk/gwas/studies/GCST90478799) | US veterans in Veterans Health Administration care; launched 2011; 8.8% women by clinical records; mean age 61.9 y | 2024 | 1,955 | 118,482 | Age, sex, 10 population-specific PCs |
|  |  |  | Phecode 696.4 | East Asian | [TPMI](https://pheweb.ibms.sinica.edu.tw/pheno/696.4) | Hospital-based recruitment at 16 medical centers across Taiwan from July 2019; Han Chinese; EMR-linked. Analysis sample 486,956 (55% women); mean age 57.4 y (men), 54.9 y (women) | 2025 | 4,166 | 302,625 | Sex, standardized age, standardized age², age × sex, age² × sex, recruitment site, genotyping array, log₁₀(EMR record count), 10 PC-AiR PCs |
|  |  |  | Phecode 696.4 | Hispanic or Latin American | [MVP](https://www.ebi.ac.uk/gwas/studies/GCST90478800) | US veterans in Veterans Health Administration care; launched 2011; 8.8% women by clinical records; mean age 61.9 y | 2024 | 1,845 | 57,348 | Age, sex, 10 population-specific PCs |
|  |  |  | Psoriatic arthritis (MIM: 6075074) ascertained by a rheumatologist | South Asian | [South Asia Biobank](https://www.ebi.ac.uk/gwas/studies/GCST90019015) | Indian, Pakistani | 2021 | 2,590 | 1,720 | Principal components (number not stated in source) and geographic cohort indicators |
| **Cystitis** | Maternal | Urinary | Phecode 592.1 | European | [MVP, UKB](https://platlas.cels.anl.gov/gwas/Phe_592_1) | MVP: US veterans in VHA care, launched 2011; 8.8% women; mean age 61.9 y. UKB: volunteers aged 40–69 recruited across England, Scotland and Wales (2006–2010); 54% women; 86% urban-resident; healthy-volunteer bias | 2025 | 8,634 | 822,057 | MVP: age, sex, 10 population-specific PCs. UKB: not reported in source |
|  |  |  |  | African | [MVP, UKB](https://platlas.cels.anl.gov/gwas/Phe_592_1) | MVP: US veterans in VHA care, launched 2011; 8.8% women; mean age 61.9 y. UKB: volunteers aged 40–69 recruited across England, Scotland and Wales (2006–2010); 54% women; 86% urban-resident; healthy-volunteer bias | 2025 | 1,472 | 123,063 | MVP: age, sex, 10 population-specific PCs. UKB: not reported in source |
|  |  |  |  | East Asian | [TPMI](https://pheweb.ibms.sinica.edu.tw/pheno/592.1) | Hospital-based recruitment at 16 medical centers across Taiwan from July 2019; Han Chinese; EMR-linked. Analysis sample 486,956 (55% women); mean age 57.4 y (men), 54.9 y (women) | 2025 | 4,971 | 292,964 | Sex, standardized age, standardized age², age × sex, age² × sex, recruitment site, genotyping array, log₁₀(EMR record count), 10 PC-AiR PCs |
|  |  |  |  | Hispanic or Latin American | [MVP](https://www.ebi.ac.uk/gwas/studies/GCST90478552) | US veterans in Veterans Health Administration care; launched 2011; 8.8% women by clinical records; mean age 61.9 y | 2024 | 564 | 57,900 | Age, sex, 10 population-specific PCs |
| **Ulcerative colitis** | Maternal and paternal | Digestive system and abdomen | Phecode 555.2 | European | [MVP, UKB](https://platlas.cels.anl.gov/gwas/Phe_555_2) | MVP: US veterans in VHA care, launched 2011; 8.8% women; mean age 61.9 y. UKB: volunteers aged 40–69 recruited across England, Scotland and Wales (2006–2010); 54% women; 86% urban-resident; healthy-volunteer bias | 2025 | 8,899 | 772,372 | MVP: age, sex, 10 population-specific PCs. UKB: not reported in source |
|  |  |  | Clinical diagnosis; self-report | African American | [Brant et al.](https://dataverse.harvard.edu/dataset.xhtml?persistentId=doi:10.7910/DVN/2QZBFR) | African American pediatric and adult IBD cases and controls; United States | 2016 | 583 | 5,002 | First 10 principal components |
|  |  |  | ECCO–ESGAR Guideline for Diagnostic Assessment in IBD | East Asian | [IBD Genetics](https://drive.google.com/drive/folders/1MbjKuYp77SQEb1Q06nQG2Asq7gt6kGLO) | Clinically ascertained IBD cases; multinational (Japan, Korea, Hong Kong) | 2023 | 6,862 | 15,456 | Logistic regression with first 10 principal components (autosomes); sex additionally included for chromosome X, with dosage compensation in males |
| **Dysuria** | Paternal | Urinary symptoms | Phecode 599.3 | European | [MVP, UKB](https://platlas.cels.anl.gov/gwas/Phe_599_3) | MVP: US veterans in VHA care, launched 2011; 8.8% women; mean age 61.9 y. UKB: volunteers aged 40–69 recruited across England, Scotland and Wales (2006–2010); 54% women; 86% urban-resident; healthy-volunteer bias | 2025 | 9,723 | 817,437 | MVP: age, sex, 10 population-specific PCs. UKB: not reported in source |
|  |  |  |  | African American or Afro-Caribbean | [MVP](https://www.ebi.ac.uk/gwas/studies/GCST90478597) | US veterans in Veterans Health Administration care; launched 2011; 8.8% women by clinical records; mean age 61.9 y | 2024 | 3,393 | 110,818 | Age, sex, 10 population-specific PCs |
|  |  |  |  | East Asian | [TPMI](https://pheweb.ibms.sinica.edu.tw/pheno/599.3) | Hospital-based recruitment at 16 medical centers across Taiwan from July 2019; Han Chinese; EMR-linked. Analysis sample 486,956 (55% women); mean age 57.4 y (men), 54.9 y (women) | 2025 | 2,201 | 306,175 | Sex, standardized age, standardized age², age × sex, age² × sex, recruitment site, genotyping array, log₁₀(EMR record count), 10 PC-AiR PCs |
|  |  |  |  | Hispanic or Latin American | [MVP](https://www.ebi.ac.uk/gwas/studies/GCST90478596) | US veterans in Veterans Health Administration care; launched 2011; 8.8% women by clinical records; mean age 61.9 y | 2024 | 1,230 | 55,577 | Age, sex, 10 population-specific PCs |
| **Hematuria** | Paternal | Urinary symptoms | Phecode 593 | European | [MVP, UKB](https://platlas.cels.anl.gov/gwas/Phe_593) | MVP: US veterans in VHA care, launched 2011; 8.8% women; mean age 61.9 y. UKB: volunteers aged 40–69 recruited across England, Scotland and Wales (2006–2010); 54% women; 86% urban-resident; healthy-volunteer bias | 2025 | 58,149 | 771,739 | MVP: age, sex, 10 population-specific PCs. UKB: not reported in source |
|  |  |  |  | African | [MVP, UKB](https://platlas.cels.anl.gov/gwas/Phe_593) | MVP: US veterans in VHA care, launched 2011; 8.8% women; mean age 61.9 y. UKB: volunteers aged 40–69 recruited across England, Scotland and Wales (2006–2010); 54% women; 86% urban-resident; healthy-volunteer bias | 2025 | 12,557 | 107,393 | MVP: age, sex, 10 population-specific PCs. UKB: not reported in source |
|  |  |  |  | East Asian | [TPMI](https://pheweb.ibms.sinica.edu.tw/pheno/593) | Hospital-based recruitment at 16 medical centers across Taiwan from July 2019; Han Chinese; EMR-linked. Analysis sample 486,956 (55% women); mean age 57.4 y (men), 54.9 y (women) | 2025 | 11,930 | 292,964 | Sex, standardized age, standardized age², age × sex, age² × sex, recruitment site, genotyping array, log₁₀(EMR record count), 10 PC-AiR PCs |
|  |  |  |  | Hispanic or Latin American | [MVP](https://www.ebi.ac.uk/gwas/studies/GCST90478558) | US veterans in Veterans Health Administration care; launched 2011; 8.8% women by clinical records; mean age 61.9 y | 2024 | 4,831 | 51,551 | Age, sex, 10 population-specific PCs |
|  |  |  |  | South Asian | [Pan-UKB](https://gwas.mrcieu.ac.uk/datasets/ukb-e-593_CSA/) | UK Biobank participants (recruited 2006–2010, aged 40–69, 54% women), ancestry-stratified reanalysis (2020) | 2020 | 350 | 8,166 | Age, sex, age × sex, age², age² × sex, first 10 genotype PCs |
| **Crohn disease** | Paternal | Digestive system and abdomen | Endoscopy with biopsy; radiologic and histologic diagnosis at tertiary IBD centers and registries; medical-record review or national register linkage | European | [WES meta (Nextera + Twist)](https://github.com/iibdgc/Crohn-s-Disease-WES-meta/blob/main/twist.nextera.CD.metal.tsv) | Exome-sequenced cases and controls; coding variants onlyᵇ | 2022 | 17,234 | 31,209 | 10 principal components computed on well-genotyped common SNPs excluding known long-range LD regions, to control residual ancestry and sequencing heterogeneity |
|  |  |  | Clinical diagnosis; self-report | African American | [Brant et al.](https://dataverse.harvard.edu/dataset.xhtml?persistentId=doi:10.7910/DVN/2QZBFR) | African American pediatric and adult IBD cases and controls; United States | 2016 | 1,646 | 5,002 | Logistic regression with first 10 principal components |
|  |  |  | ECCO–ESGAR Guideline for Diagnostic Assessment in IBD | East Asian | [IBD Genetics Consortium](https://www.ebi.ac.uk/gwas/studies/GCST90446793) | Clinically ascertained IBD cases; multinational (Japan, Korea, Hong Kong) | 2023 | 7,372 | 15,456 | Logistic regression with first 10 principal components (autosomes); sex additionally included for chromosome X, with dosage compensation in males |
| **Addison disease** | Paternal | Endocrine, nutritional and metabolic | Phecode 255.2 | European and African American or Afro-Caribbean (transancestral)ᵃ | [MVP (transancestral meta-analysis)](https://www.ebi.ac.uk/gwas/studies/GCST90479903) | US veterans in Veterans Health Administration care; launched 2011; 8.8% women by clinical records; mean age 61.9 y | 2024 | 1,939 | 569,624 | Age, sex, 10 population-specific PCs |
| **Ankylosing spondylitis** | Paternal | Musculoskeletal and connective tissue | Phecode 715.2 | European | [MVP, UKB](https://platlas.cels.anl.gov/gwas/Phe_715_2) | MVP: US veterans in VHA care, launched 2011; 8.8% women; mean age 61.9 y. UKB: volunteers aged 40–69 recruited across England, Scotland and Wales (2006–2010); 54% women; 86% urban-resident; healthy-volunteer bias | 2025 | 2,132 | 820,231 | MVP: age, sex, 10 population-specific PCs. UKB: not reported in source |
|  |  |  |  | East Asian | [TPMI](https://pheweb.ibms.sinica.edu.tw/pheno/715.2) | Hospital-based recruitment at 16 medical centers across Taiwan from July 2019; Han Chinese; EMR-linked. Analysis sample 486,956 (55% women); mean age 57.4 y (men), 54.9 y (women) | 2025 | 4,058 | 318,177 | Sex, standardized age, standardized age², age × sex, age² × sex, recruitment site, genotyping array, log₁₀(EMR record count), 10 PC-AiR PCs |
| **Urethritis** | Paternal | Urinary | Phecode 592.2 | European | [MVP, UKB](https://platlas.cels.anl.gov/gwas/Phe_592_2) | MVP: US veterans in VHA care, launched 2011; 8.8% women; mean age 61.9 y. UKB: volunteers aged 40–69 recruited across England, Scotland and Wales (2006–2010); 54% women; 86% urban-resident; healthy-volunteer bias | 2025 | 768 | 834,952 | MVP: age, sex, 10 population-specific PCs. UKB: not reported in source |
| **Sjögren syndrome** | Paternal | Musculoskeletal and connective tissue | Phecode 709.2 | European | [MVP](https://www.ebi.ac.uk/gwas/studies/GCST90478853) | US veterans in Veterans Health Administration care; launched 2011; 8.8% women by clinical records; mean age 61.9 y | 2024 | 1,080 | 448,272 | Age, sex, 10 population-specific PCs |
|  |  |  | ICD-9 code 710.2 or the ICD-10 codes M35.00, M35.01, M35.02, M35.03, M35.04, or M35.09 | East Asian | [CMUH](https://my.locuszoom.org/gwas/199883/?token=e1a048b9f2384b9c92683f14a35bd17e) | Hospital-based recruitment, Taiwan; Han Taiwanese. Base cohort 11,390 cases (83.4% women; mean age 46.3 y) and 113,900 controls (53.0% women; mean age 50.7 y) | 2024 | 11,390 | 113,900 | Sex and age |
| **Behçet syndrome** | Paternal | Musculoskeletal and connective tissue | ICD10:  M35.2; phecode  711.3 | European | [UKB](https://opengwas.io/datasets/ebi-a-GCST90018798) | UK Biobank volunteers aged 40–69 recruited across England, Scotland and Wales (2006–2010); 54% women; 86% urban-resident; healthy-volunteer bias | 2021 | 27 | 317,225 | UKB: not reported in source |
|  |  |  | ICD10:  M35.2; phecode  711.3 | East Asian | [BBJ](https://opengwas.io/datasets/ebi-a-GCST90018578) | Hospital-based Japanese patients with ≥1 of 47 target diseases; not a general-population sample | 2021 | 78 | 171,966 | Age, age², sex, age × sex, age² × sex, top 20 principal components |
| **Glomerulonephritis** | Paternal | Urinary | Phecode 580.1 | European | [MVP, UKB](https://platlas.cels.anl.gov/gwas/Phe_580_1) | MVP: US veterans in VHA care, launched 2011; 8.8% women; mean age 61.9 y. UKB: volunteers aged 40–69 recruited across England, Scotland and Wales (2006–2010); 54% women; 86% urban-resident; healthy-volunteer bias | 2025 | 2,299 | 850,947 | MVP: age, sex, 10 population-specific PCs. UKB: not reported in source |
|  |  |  |  | African American or Afro-Caribbean | [MVP](https://www.ebi.ac.uk/gwas/studies/GCST90476113) | US veterans in Veterans Health Administration care; launched 2011; 8.8% women by clinical records; mean age 61.9 y | 2024 | 775 | 120,581 | Age, sex, 10 population-specific PCs |
|  |  |  |  | East Asian | [TPMI](https://pheweb.ibms.sinica.edu.tw/pheno/580.1) | Hospital-based recruitment at 16 medical centers across Taiwan from July 2019; Han Chinese; EMR-linked. Analysis sample 486,956 (55% women); mean age 57.4 y (men), 54.9 y (women) | 2025 | 5,508 | 294,706 | Sex, standardized age, standardized age², age × sex, age² × sex, recruitment site, genotyping array, log₁₀(EMR record count), 10 PC-AiR PCs |
| **Alopecia areata** | Paternal | Dermatological | ICD-10 L63 | European | [UKB](https://www.ebi.ac.uk/gwas/studies/GCST90473957) | UK Biobank volunteers aged 40–69 recruited across England, Scotland and Wales (2006–2010); 54% women; 86% urban-resident; healthy-volunteer bias | 2024 | 800 | 457,640 | Genotype-derived sex, age at baseline, sequencing center, and the first 20 genotype ancestry principal components, plus REGENIE Step 1 LOCO predictors (REGENIE; Step 1 on LD-pruned common variants, --maf 0.01 --indep-pairwise 1000kb 0.1) |
|  |  |  | Phecode 704.11 | African American or Afro-Caribbean | [MVP](https://www.ebi.ac.uk/gwas/studies/GCST90478823) | US veterans in Veterans Health Administration care; launched 2011; 8.8% women by clinical records; mean age 61.9 y | 2024 | 627 | 120,788 | Age, sex, 10 population-specific PCs |
| **Vitiligo** | Maternal and paternal | Dermatological | Diagnostic criteria of the Vitiligo European Task Force | European | [Jin et al.](https://www.ebi.ac.uk/gwas/studies/GCST004785) | Non-Hispanic/non-Latino European-derived white ancestry from North America and Europe | 2016 | 2,853 | 37,405 | Significant principal components per contributing GWAS, derived using GemTools (number varies by GWAS) |
|  |  |  | Phecode 694.1 | African American or Afro-Caribbean | [MVP](https://www.ebi.ac.uk/gwas/studies/GCST90478788) | US veterans in Veterans Health Administration care; launched 2011; 8.8% women by clinical records; mean age 61.9 y | 2024 | 645 | 120,867 | Age, sex, 10 population-specific PCs |
|  |  |  | Diagnostic criteria of the Vitiligo European Task Force | East Asian | [AMU](https://zenodo.org/records/10477015) | Han Chinese | 2024 | 3,323 | 7,186 | Matched on age, sex and race |
|  |  |  | Phecode 694 | Hispanic or Latin American | [MVP](https://www.ebi.ac.uk/gwas/studies/GCST90478786) | US veterans in Veterans Health Administration care; launched 2011; 8.8% women by clinical records; mean age 61.9 y | 2024 | 1,756 | 55,360 | Age, sex, 10 population-specific PCs |
| **Autism spectrum disorder** | N/A; analysis outcome | Neurodevelopmental | iPSYCH: psychiatrist-assigned ICD-10 F84.0, F84.1, F84.5, F84.8, or F84.9 recorded by 2013. PGC: clinically ascertained ASD probands analyzed as case–pseudo-control trios | European | PGC, iPSYCH | iPSYCH: Danish population-based case–cohort of singletons born 1981–2005 and resident at age one, cases from the Danish Psychiatric Central Research Register and controls randomly sampled from the remainder; DNA from neonatal dried blood spots, genotyped in 23 waves. PGC: five trio collections (ACE, AGP, AGRE, MONBOS, SSC) | 2019 | 18,381 | 27,969 | iPSYCH: first four principal components, plus any further components significantly associated with ASD in the sample. PGC: none, as case–pseudo-control trios are internally matched for ancestry |
| **Attention deficit/hyperactivity disorder** | N/A; analysis outcome | Neurodevelopmental | iPSYCH: psychiatrist-assigned ICD-10 F90.0, F90.1, or F98.8 recorded by 2016. deCODE: same ICD-10 codes, or prescription of ADHD-specific medication (ATC N06BA). PGC: psychiatrist- or clinician-assigned ADHD across 10 European cohorts, ascertainment varying by cohort | European | [PGC, iPSYCH, deCODE](https://doi.org/10.6084/m9.figshare.22564390) | iPSYCH: Danish population-based case–cohort of singletons born 1981–2008 and resident at age one, cases from the Danish Psychiatric Central Research Register and National Patient Register, controls randomly sampled from the same birth cohort; analyzed in two waves (n = 38,899 and 24,144). deCODE: Icelandic population sample, controls free of schizophrenia, bipolar disorder, ASD, and self-reported ADHD. PGC: 10 European cohorts of the 12 aggregated in Demontis et al. 2019, the two non-European cohorts excluded | 2023 | 38,691 | 186,843 | iPSYCH: first 10 principal components. deCODE: sex, year of birth, county of origin, with test statistics divided by an LD-score inflation factor of 1.23. PGC: cohort-specific, as described in [Demontis et al. (2019)](https://doi.org/10.1038/s41588-018-0269-7) |

Abbreviations: AMU, Anhui Medical University; BBJ, BioBank Japan; BSTOP, Biomarkers of Systemic Treatment Outcomes in Psoriasis; CASP, Collaborative Association Study of Psoriasis; CMUH, China Medical University Hospital; ECCO–ESGAR, European Crohn's and Colitis Organisation – European Society of Gastrointestinal and Abdominal Radiology; HES, hospital episode statistics; IBD, inflammatory bowel disease; ICD-10, International Classification of Diseases 10th revision; iPSYCH, The Lundbeck Foundation Initiative for Integrative Psychiatric Research; MVP, Million Veteran Program; Pan-UKB, pan-ancestry genetic analysis of the UK Biobank; PC, principal component; PGC, Psychiatric Genomics Consortium; TPMI, Taiwan Precision Medicine Initiative; UKB, UK Biobank; VHA, Veterans Health Administration; WES, whole-exome sequencing; WTCCC2, Wellcome Trust Case Control Consortium 2.

Ancestry labels are reproduced as reported in the source. Sources differ in nomenclature: some report “Hispanic or Latin American” and others “admixed American” for comparable groups, and some report “African” and others “African American or Afro-Caribbean”. Labels were mapped to the five ADMIXTURE-derived ABCD ancestry groups as described in the Supplemental Material and Methods; the mapping does not imply equivalence of the underlying sampled populations.

The parental diagnosis column records whether the condition was ascertained in mothers, fathers, or both in the preliminary register-based analyses that informed panel selection (not reported here). Source GWAS were not stratified by sex assigned at birth or by gender, and no sex-specific summary statistics were used; the parental designation therefore describes the register analysis only and does not correspond to any feature of the GWAS data.

Because exposure and outcome estimates derive from separately published GWAS, covariate adjustment could not be harmonized across samples; each set of summary statistics reflects the adjustments applied in its source study. Where a contributing study did not report its covariate adjustment, this is recorded as “not reported in source”.

ᵃ The Addison disease GWAS (GCST90479903) is a single transancestral meta-analysis comprising 1,500 European and 439 African or African American cases; the total reflects the combined sample. It is therefore not a European-ancestry-only source.

ᵇ The European Crohn disease source is a whole-exome sequencing meta-analysis rather than a genome-wide genotyping array study, and provides coding variants only. Polygenic scores derived from it are not genome-wide and are not directly comparable with those derived from array-based GWAS.

ᶜ Psoriasis multi-cohort comprises BSTOP, CASP, Erlangen, Estonian Biobank, Genizon, HUNT, Kiel, Manchester, Michigan, Newfoundland, PsA, Scotland, Toronto, UCSF, UK Biobank and WTCCC2.

ᵈ Covariate adjustment in the contributing psoriasis cohorts, as reported in the source meta-analysis: logistic regression in PLINK v2.00 adjusting for 1, 2, 5, 10 or 20 genotype principal components, with site indicator variables (1, 2 or 4) in five cohorts, five imputation batches in one, and array type in one; SNPTEST (v2.5.2 or v2.5.4-beta3) frequentist additive score tests adjusting for 3 or 10 principal components in four cohorts; and SAIGE v0.29 adjusting for four ancestry principal components in two cohorts, one of which additionally adjusted for sex, birth year and genotyping batch. Adjustment for age or sex was not applied in most contributing cohorts. Assignment of covariate sets to named cohorts is not recoverable from the summary statistics and should be taken from the source publication.

Phenotype ascertainment is reported separately for each contributing sample. Where a single cell spans all ancestry rows for a condition, the same case definition was applied across every contributing sample; where ascertainment differs between samples, it is given per row.

TPMI phecodes are derived from ICD codes recorded in participants’ electronic medical records. The TPMI association model additionally adjusts for log₁₀(number of EMR records) to account for differential healthcare utilisation, an adjustment not applied in the other phecode-based sources; case definitions are therefore not strictly equivalent across cohorts even where the same phecode is used.

All 20 conditions contributed to the polygenic score analyses in every ancestry subsample for which a matched panel was available. The conjunctional false discovery rate, pathway polygenic score, and Mendelian randomization analyses were restricted to European-ancestry summary statistics.

**Table S4.** Descriptive statistics for immune-related condition polygenic scores in the ABCD Study, by genetic ancestry group.

Polygenic scores were standardized to mean = 0 and SD = 1 within each ancestry group prior to analysis; mean and SD are therefore ≈0 and ≈1 by construction. The informative distributional columns are min, max, range, skewness, and excess kurtosis. A perfect normal distribution has skewness = 0 and excess kurtosis = 0. Values flagged in red have |skewness| > 1 or |excess kurtosis| > 3.

**African (AFR)**

| **Disorder** | **N** | **Mean** | **SD** | **Min** | **Median** | **Max** | **Range** | **Skewness** | **Excess kurtosis** |
| --- | --- | --- | --- | --- | --- | --- | --- | --- | --- |
| Abdominal and pelvic pain | 2055 | 0.000 | 1.000 | -3.15 | -0.01 | 3.74 | 6.89 | 0.112 | 0.237 |
| Alopecia areata | 2055 | 0.000 | 1.000 | -4.42 | -0.02 | 3.12 | 7.53 | 0.038 | 0.175 |
| Ankylosing spondylitis | CVᵇ | — | — | — | — | — | — | — | — |
| Behçet syndrome | CVᵇ | — | — | — | — | — | — | — | — |
| Crohn disease | 2055 | 0.000 | 1.000 | -3.67 | 0.03 | 3.46 | 7.13 | -0.149 | 0.194 |
| Cystitis | 2055 | 0.000 | 1.000 | -3.33 | 0.01 | 4.01 | 7.34 | 0.105 | 0.227 |
| Dysuria | 2055 | 0.000 | 1.000 | -4.08 | 0.02 | 3.32 | 7.40 | -0.105 | 0.230 |
| Glomerulonephritis | 2055 | 0.000 | 1.000 | -3.60 | 0.00 | 3.65 | 7.25 | 0.084 | 0.089 |
| Hematuria | 2055 | 0.000 | 1.000 | -4.09 | 0.01 | 3.27 | 7.36 | -0.016 | 0.170 |
| Hypothyroidism | 2055 | 0.000 | 1.000 | -3.08 | 0.02 | 3.53 | 6.61 | 0.066 | -0.050 |
| Other urinary system disorders | 2055 | 0.000 | 1.000 | -4.15 | 0.01 | 3.00 | 7.15 | -0.078 | -0.025 |
| Polyuria | 2055 | 0.000 | 1.000 | -4.17 | 0.02 | 3.26 | 7.43 | -0.082 | 0.210 |
| Psoriasis | 2055 | 0.000 | 1.000 | -3.59 | 0.00 | 3.50 | 7.09 | -0.037 | 0.139 |
| Sjögren syndrome | CVᵇ | — | — | — | — | — | — | — | — |
| Type 1 diabetes mellitus | 2055 | 0.000 | 1.000 | -3.85 | -0.00 | 4.09 | 7.93 | -0.006 | 0.164 |
| Ulcerative colitis | 2055 | 0.000 | 1.000 | -3.69 | 0.01 | 3.38 | 7.07 | -0.072 | 0.129 |
| Vitiligo | 2055 | 0.000 | 1.000 | -3.55 | -0.02 | 3.60 | 7.15 | 0.055 | 0.065 |
| Addison’s disease | EUR onlyᵇ | — | — | — | — | — | — | — | — |
| Dermatitis herpetiformis | EUR onlyᵇ | — | — | — | — | — | — | — | — |
| Urethritis | EUR onlyᵇ | — | — | — | — | — | — | — | — |

**Admixed American (AMR)**

| **Disorder** | **N** | **Mean** | **SD** | **Min** | **Median** | **Max** | **Range** | **Skewness** | **Excess kurtosis** |
| --- | --- | --- | --- | --- | --- | --- | --- | --- | --- |
| Abdominal and pelvic pain | 2789 | 0.000 | 1.000 | -3.85 | -0.02 | 4.50 | 8.35 | 0.141 | 0.203 |
| Alopecia areata | CVᵇ | — | — | — | — | — | — | — | — |
| Ankylosing spondylitis | CVᵇ | — | — | — | — | — | — | — | — |
| Behçet syndrome | CVᵇ | — | — | — | — | — | — | — | — |
| Crohn disease | CVᵇ | — | — | — | — | — | — | — | — |
| Cystitis | 2789 | 0.000 | 1.000 | -4.37 | -0.02 | 3.82 | 8.20 | 0.063 | 0.272 |
| Dysuria | 2789 | 0.000 | 1.000 | -3.32 | 0.04 | 4.00 | 7.32 | -0.004 | 0.077 |
| Glomerulonephritis | CVᵇ | — | — | — | — | — | — | — | — |
| Hematuria | 2789 | 0.000 | 1.000 | -3.19 | 0.01 | 3.45 | 6.64 | 0.120 | 0.127 |
| Hypothyroidism | CVᵇ | — | — | — | — | — | — | — | — |
| Other urinary system disorders | CVᵇ | — | — | — | — | — | — | — | — |
| Polyuria | CVᵇ | — | — | — | — | — | — | — | — |
| Psoriasis | 2789 | 0.000 | 1.000 | -3.30 | -0.01 | 5.18 | 8.48 | 0.150 | 0.431 |
| Sjögren syndrome | CVᵇ | — | — | — | — | — | — | — | — |
| Type 1 diabetes mellitus | 2789 | 0.000 | 1.000 | -3.66 | -0.01 | 3.47 | 7.12 | -0.046 | 0.143 |
| Ulcerative colitis | CVᵇ | — | — | — | — | — | — | — | — |
| Vitiligo | 2789 | 0.000 | 1.000 | -4.02 | 0.03 | 3.18 | 7.20 | -0.112 | 0.129 |
| Addison’s disease | EUR onlyᵇ | — | — | — | — | — | — | — | — |
| Dermatitis herpetiformis | EUR onlyᵇ | — | — | — | — | — | — | — | — |
| Urethritis | EUR onlyᵇ | — | — | — | — | — | — | — | — |

**East Asian (EAS)**

| **Disorder** | **N** | **Mean** | **SD** | **Min** | **Median** | **Max** | **Range** | **Skewness** | **Excess kurtosis** |
| --- | --- | --- | --- | --- | --- | --- | --- | --- | --- |
| Abdominal and pelvic pain | 161 | 0.000 | 1.000 | -2.20 | 0.00 | 2.37 | 4.56 | 0.146 | -0.348 |
| Alopecia areata | CVᵇ | — | — | — | — | — | — | — | — |
| Ankylosing spondylitis | 161 | 0.000 | 1.000 | -3.05 | -0.02 | 2.80 | 5.85 | 0.030 | 0.664 |
| Behçet syndrome | 161 | 0.000 | 1.000 | -2.32 | 0.01 | 2.96 | 5.28 | 0.107 | 0.045 |
| Crohn disease | 161 | 0.000 | 1.000 | -2.14 | -0.01 | 2.93 | 5.07 | 0.408 | -0.040 |
| Cystitis | 161 | 0.000 | 1.000 | -2.96 | 0.02 | 2.83 | 5.79 | -0.065 | 0.240 |
| Dysuria | CVᵇ | — | — | — | — | — | — | — | — |
| Glomerulonephritis | 161 | 0.000 | 1.000 | -3.39 | 0.01 | 2.83 | 6.23 | -0.019 | 0.119 |
| Hematuria | 161 | 0.000 | 1.000 | -2.61 | -0.03 | 2.43 | 5.05 | 0.076 | -0.331 |
| Hypothyroidism | 161 | 0.000 | 1.000 | -2.95 | -0.01 | 2.72 | 5.67 | -0.159 | 0.123 |
| Other urinary system disorders | 161 | 0.000 | 1.000 | -2.67 | 0.02 | 2.32 | 4.99 | -0.188 | -0.142 |
| Polyuria | 161 | 0.000 | 1.000 | -2.36 | -0.11 | 2.73 | 5.09 | 0.204 | -0.317 |
| Psoriasis | 161 | 0.000 | 1.000 | -2.96 | 0.02 | 2.94 | 5.90 | 0.039 | -0.160 |
| Sjögren syndrome | 161 | 0.000 | 1.000 | -9.61 | 0.15 | 1.80 | 11.40 | -5.616 | 51.114 |
| Type 1 diabetes mellitus | 161 | 0.000 | 1.000 | -2.92 | -0.14 | 2.83 | 5.75 | 0.026 | -0.021 |
| Ulcerative colitis | CVᵇ | — | — | — | — | — | — | — | — |
| Vitiligo | 161 | 0.000 | 1.000 | -1.77 | -0.12 | 2.10 | 3.88 | 0.259 | -1.079 |
| Addison’s disease | EUR onlyᵇ | — | — | — | — | — | — | — | — |
| Dermatitis herpetiformis | EUR onlyᵇ | — | — | — | — | — | — | — | — |
| Urethritis | EUR onlyᵇ | — | — | — | — | — | — | — | — |

**European (EUR)**

| **Disorder** | **N** | **Mean** | **SD** | **Min** | **Median** | **Max** | **Range** | **Skewness** | **Excess kurtosis** |
| --- | --- | --- | --- | --- | --- | --- | --- | --- | --- |
| Abdominal and pelvic pain | 5649 | 0.000 | 1.000 | -3.53 | -0.02 | 4.38 | 7.91 | 0.068 | 0.124 |
| Alopecia areata | 5649 | 0.000 | 1.000 | -4.09 | -0.00 | 3.69 | 7.77 | -0.025 | 0.108 |
| Ankylosing spondylitis | 5649 | 0.000 | 1.000 | -4.27 | -0.04 | 4.23 | 8.50 | 0.125 | 0.181 |
| Behçet syndrome | 5649 | 0.000 | 1.000 | -3.55 | 0.01 | 3.26 | 6.81 | -0.019 | -0.030 |
| Crohn disease | 5649 | 0.000 | 1.000 | -4.35 | -0.02 | 4.04 | 8.39 | 0.009 | 0.154 |
| Cystitis | 5649 | 0.000 | 1.000 | -3.69 | -0.00 | 3.33 | 7.02 | -0.033 | -0.086 |
| Dysuria | 5649 | 0.000 | 1.000 | -3.73 | 0.00 | 4.34 | 8.07 | 0.044 | 0.099 |
| Glomerulonephritis | 5649 | 0.000 | 1.000 | -3.74 | -0.01 | 3.52 | 7.26 | 0.035 | 0.039 |
| Hematuria | 5649 | 0.000 | 1.000 | -3.64 | 0.02 | 3.70 | 7.33 | -0.036 | 0.009 |
| Hypothyroidism | 5649 | 0.000 | 1.000 | -3.40 | -0.01 | 3.64 | 7.04 | 0.008 | -0.034 |
| Other urinary system disorders | 5649 | 0.000 | 1.000 | -3.35 | -0.00 | 3.94 | 7.29 | -0.019 | 0.129 |
| Polyuria | 5649 | 0.000 | 1.000 | -3.85 | 0.02 | 3.99 | 7.84 | -0.074 | 0.062 |
| Psoriasis | 5649 | 0.000 | 1.000 | -4.78 | 0.07 | 3.22 | 8.00 | -0.514 | 0.769 |
| Sjögren syndrome | 5649 | 0.000 | 1.000 | -3.62 | 0.01 | 3.76 | 7.38 | -0.012 | 0.070 |
| Type 1 diabetes mellitus | 5649 | 0.000 | 1.000 | -3.89 | -0.01 | 3.97 | 7.86 | 0.032 | 0.025 |
| Ulcerative colitis | 5649 | 0.000 | 1.000 | -4.03 | -0.01 | 3.80 | 7.82 | 0.003 | 0.072 |
| Vitiligo | 5649 | 0.000 | 1.000 | -3.29 | -0.06 | 4.45 | 7.74 | 0.394 | 0.653 |
| Addison’s disease | EUR onlyᵇ | — | — | — | — | — | — | — | — |
| Dermatitis herpetiformis | EUR onlyᵇ | — | — | — | — | — | — | — | — |
| Urethritis | EUR onlyᵇ | — | — | — | — | — | — | — | — |

**South Asian (SAS)**

| **Disorder** | **N** | **Mean** | **SD** | **Min** | **Median** | **Max** | **Range** | **Skewness** | **Excess kurtosis** |
| --- | --- | --- | --- | --- | --- | --- | --- | --- | --- |
| Abdominal and pelvic pain | 51 | 0.000 | 1.000 | -2.27 | 0.05 | 2.36 | 4.64 | -0.016 | -0.253 |
| Alopecia areata | CVᵇ | — | — | — | — | — | — | — | — |
| Ankylosing spondylitis | CVᵇ | — | — | — | — | — | — | — | — |
| Behçet syndrome | CVᵇ | — | — | — | — | — | — | — | — |
| Crohn disease | CVᵇ | — | — | — | — | — | — | — | — |
| Cystitis | CVᵇ | — | — | — | — | — | — | — | — |
| Dysuria | CVᵇ | — | — | — | — | — | — | — | — |
| Glomerulonephritis | CVᵇ | — | — | — | — | — | — | — | — |
| Hematuria | 51 | 0.000 | 1.000 | -2.13 | 0.06 | 1.91 | 4.04 | -0.225 | -0.567 |
| Hypothyroidism | CVᵇ | — | — | — | — | — | — | — | — |
| Other urinary system disorders | CVᵇ | — | — | — | — | — | — | — | — |
| Polyuria | CVᵇ | — | — | — | — | — | — | — | — |
| Psoriasis | 51 | 0.000 | 1.000 | -2.09 | -0.02 | 2.34 | 4.44 | 0.047 | -0.161 |
| Sjögren syndrome | CVᵇ | — | — | — | — | — | — | — | — |
| Type 1 diabetes mellitus | CVᵇ | — | — | — | — | — | — | — | — |
| Ulcerative colitis | CVᵇ | — | — | — | — | — | — | — | — |
| Vitiligo | CVᵇ | — | — | — | — | — | — | — | — |
| Addison’s disease | EUR onlyᵇ | — | — | — | — | — | — | — | — |
| Dermatitis herpetiformis | EUR onlyᵇ | — | — | — | — | — | — | — | — |
| Urethritis | EUR onlyᵇ | — | — | — | — | — | — | — | — |

AFR, African; AMR, admixed American; CV, cross-validation (no ancestry-matched GWAS; best-performing panel selected via 100 random half-splits); EAS, East Asian; EUR, European; EUR only, polygenic score derived from European-ancestry GWAS summary statistics only (PRScs) and applied to all five ancestry groups; SD, standard deviation; SAS, South Asian; —, no polygenic score available for this disorder–ancestry combination.

ᵇ For CV and EUR-only cells, descriptives are computed from the single PGS file loaded for this ancestry (the most frequently selected GWAS panel for CV ancestries, or the EUR-derived file for EUR-only disorders). These reflect one fixed set of weights applied to the full sample, not an average across cross-validation folds.

**Table S5.** Availability of ancestry-matched genome-wide association study (GWAS) summary statistics for polygenic scoring, by autoimmune condition and ABCD ancestry group.

| **Disorder** | **AFR** | **AMR** | **EAS** | **EUR** | **SAS** |
| --- | --- | --- | --- | --- | --- |
| Abdominal and pelvic pain | Matched | Matched | Matched | Matched | Matchedᵇ |
| Alopecia areata | Matched | CV | — | Matched | — |
| Ankylosing spondylitis | CV | CV | Matched | Matched | — |
| Behçet syndrome | CV | CV | Matched | Matched | — |
| Crohn disease | Matched | CV | Matched | Matched | — |
| Cystitis | Matched | Matched | Matched | Matched | — |
| Dysuria | Matched | Matched | — | Matched | — |
| Glomerulonephritis | Matched | CV | Matched | Matched | — |
| Hematuria | Matched | Matched | Matched | Matched | Matchedᵇ |
| Hypothyroidism | Matched | CV | Matched | Matched | — |
| Other urinary system disorders | Matched | CV | Matched | Matched | — |
| Polyuria | Matched | CV | Matched | Matched | — |
| Psoriasis | Matched | Matched | Matched | Matched | Matchedᵇ |
| Sjögren syndrome | CV | CV | Matched | Matched | — |
| Type 1 diabetes mellitus | Matched | Matched | Matched | Matched | — |
| Ulcerative colitis | Matched | CV | — | Matched | — |
| Vitiligo | Matched | Matched | Matched | Matched | — |
| Addison’s disease | *EUR only* | *EUR only* | *EUR only* | *EUR only* | — |
| Dermatitis herpetiformis | *EUR only* | *EUR only* | *EUR only* | *EUR only* | — |
| Urethritis | *EUR only* | *EUR only* | *EUR only* | *EUR only* | — |

AFR, African; AMR, admixed American; CV, cross-validation (no ancestry-matched GWAS available; best-performing panel selected via 100 random half-splits); EAS, East Asian; EUR, European; EUR only, polygenic score computed from European-ancestry GWAS only, applied to all five ancestry groups (effect sizes in non-European participants may be attenuated); GWAS, genome-wide association study; SAS, South Asian; —, no GWAS available for this ancestry.

ᵇ Matched GWAS available but n < 10 cases; results not reported.

**Table S6. Analytic sample sizes and neurodevelopmental outcome case counts by genetic ancestry and timepoint in the ABCD Study.**

Values are N (cases; %).

**A. ADHD**

|  | **ADHD diagnosis (K-SADS)** | | | | | **ADHD symptoms (CBCL)ᵃ** | | | | |
| --- | --- | --- | --- | --- | --- | --- | --- | --- | --- | --- |
| **Genetic ancestry** | **Baseline** | **Year 1** | **Year 2** | **Year 3** | **Year 4** | **Baseline** | **Year 1** | **Year 2** | **Year 3** | **Year 4** |
| African (AFR) | 1,383 (116; 8.4%) | 1,229 (114; 9.3%) | 1,184 (51; 4.3%) | — | — | 1,386 (132; 9.5%) | 1,230 (84; 6.8%) | 1,185 (76; 6.4%) | 1,069 (64; 6.0%) | 417 (25; 6.0%) |
| Admixed American (AMR) | 1,708 (96; 5.6%) | 1,564 (110; 7.0%) | 1,513 (71; 4.7%) | — | — | 1,711 (107; 6.3%) | 1,569 (92; 5.9%) | 1,515 (95; 6.3%) | 1,512 (94; 6.2%) | 723 (29; 4.0%) |
| East Asian (EAS) | 144 (3; 2.1%) | 138 (6; 4.3%) | 134 (1; 0.7%) | — | — | 145 (5; 3.4%) | 138 (7; 5.1%) | 134 (2; 1.5%) | 128 (4; 3.1%) | 64 (2; 3.1%) |
| European (EUR) | 4,394 (359; 8.2%) | 4,262 (415; 9.7%) | 4,145 (292; 7.0%) | — | — | 4,400 (274; 6.2%) | 4,272 (280; 6.6%) | 4,145 (271; 6.5%) | 4,024 (305; 7.6%) | 1,939 (132; 6.8%) |
| South Asian (SAS) | 48 (1; 2.1%) | 43 (1; 2.3%) | 39 (0; 0.0%) | — | — | 48 (2; 4.2%) | 43 (1; 2.3%) | 39 (0; 0.0%) | 42 (1; 2.4%) | 19 (1; 5.3%) |
| **Total** | **7,677 (575; 7.5%)** | **7,236 (646; 8.9%)** | **7,015 (415; 5.9%)** | **—** | **—** | **7,690 (520; 6.8%)** | **7,252 (464; 6.4%)** | **7,018 (444; 6.3%)** | **6,775 (468; 6.9%)** | **3,162 (189; 6.0%)** |

**B. ASD**

|  | **ASD (CBCL)** | | | | | **ASD (screener)** |
| --- | --- | --- | --- | --- | --- | --- |
| **Genetic ancestry** | **Baseline** | **Year 1** | **Year 2** | **Year 3** | **Year 4** | **Cross-sectional** |
| African (AFR) | 1,399 (76; 5.4%) | 1,242 (42; 3.4%) | 1,206 (41; 3.4%) | 1,042 (39; 3.7%) | 411 (18; 4.4%) | 1,399 (23; 1.6%) |
| Admixed American (AMR) | 1,738 (56; 3.2%) | 1,592 (46; 2.9%) | 1,540 (57; 3.7%) | 1,475 (55; 3.7%) | 701 (24; 3.4%) | 1,737 (20; 1.2%) |
| East Asian (EAS) | 146 (2; 1.4%) | 138 (5; 3.6%) | 136 (1; 0.7%) | 122 (2; 1.6%) | 63 (2; 3.2%) | 146 (3; 2.1%) |
| European (EUR) | 4,435 (149; 3.4%) | 4,304 (171; 4.0%) | 4,194 (138; 3.3%) | 3,959 (144; 3.6%) | 1,920 (71; 3.7%) | 4,422 (76; 1.7%) |
| South Asian (SAS) | 48 (0; 0.0%) | 45 (1; 2.2%) | 41 (0; 0.0%) | 39 (1; 2.6%) | 19 (1; 5.3%) | 48 (2; 4.2%) |
| **Total** | **7,766 (283; 3.6%)** | **7,321 (265; 3.6%)** | **7,117 (237; 3.3%)** | **6,637 (241; 3.6%)** | **3,114 (116; 3.7%)** | **7,752 (124; 1.6%)** |

ADHD, attention-deficit/hyperactivity disorder; ASD, autism spectrum disorder; CBCL, Child Behavior Checklist; K-SADS, Kiddie Schedule for Affective Disorders and Schizophrenia; —, not available at this timepoint. Percentages are calculated within the N with outcome data at each timepoint. Year 4 reflects a partial data release.

ADHD diagnosis: parent-reported K-SADS-COMP ADHD diagnosis; not available at Years 3 and 4, as ABCD adopted K-SADS 2.0 at the 3-year follow-up, which did not provide this diagnosis.

ᵃ ADHD symptoms: parent-rated CBCL DSM-5 ADHD scale T ≥ 65, or K-SADS ADHD diagnosis with no bipolar disorder, mania, hypomania, or psychosis, teacher-rated Brief Problem Monitor attention T ≥ 65, and parent-rated CBCL attention problems T ≥ 65. At Years 3 and 4, cases were defined by the CBCL DSM-5 ADHD criterion only (supplemental methods 2).

ASD (CBCL): summed CBCL Withdrawn/Depressed, Social Problems, and Thought Problems T-scores ≥ 195. ASD (screener): cross-sectional parent-reported lifetime ASD diagnosis.

**Table S7.** Associations between autoimmune polygenic scores and neurodevelopmental outcomes in the ABCD Study: full primary (matched polygenic score) results by ancestry and neurodevelopmental outcome.

OR (95% CI); p = p value; q = false discovery rate (FDR) estimated by the Benjamini-Hochberg procedure; n = total (cases). Bold/shaded: FDR q < 0.05. —: insufficient N or no matched PGS.

**AFR – ADHD diagnosis**

| **Disorder** | **Baseline** | **Year 1** | **Year 2** | **Year 3** | **Year 4** |
| --- | --- | --- | --- | --- | --- |
| Abdominal and pelvic pain | 1.18 (0.97–1.44)  p = 0.103; q = 0.878  n = 1383 (116) | 0.96 (0.78–1.17)  p = 0.655; q = 0.928  n = 1229 (114) | 1.28 (0.96–1.71)  p = 0.098; q = 0.624  n = 1184 (51) | — | — |
| Alopecia areata | 0.97 (0.78–1.19)  p = 0.746; q = 0.899  n = 1383 (116) | 0.91 (0.74–1.13)  p = 0.404; q = 0.917  n = 1229 (114) | 0.90 (0.66–1.22)  p = 0.499; q = 0.932  n = 1184 (51) | — | — |
| Ankylosing spondylitis | — | — | — | — | — |
| Behçet syndrome | — | — | — | — | — |
| Crohn disease | 0.84 (0.69–1.02)  p = 0.084; q = 0.878  n = 1383 (116) | 1.01 (0.83–1.23)  p = 0.935; q = 0.996  n = 1229 (114) | 1.05 (0.79–1.41)  p = 0.720; q = 0.932  n = 1184 (51) | — | — |
| Cystitis | 1.05 (0.86–1.29)  p = 0.631; q = 0.899  n = 1383 (116) | 0.99 (0.81–1.22)  p = 0.945; q = 0.996  n = 1229 (114) | 0.89 (0.65–1.20)  p = 0.429; q = 0.932  n = 1184 (51) | — | — |
| Dysuria | 1.05 (0.86–1.28)  p = 0.608; q = 0.899  n = 1383 (116) | 0.91 (0.74–1.10)  p = 0.327; q = 0.917  n = 1229 (114) | 1.01 (0.76–1.36)  p = 0.932; q = 0.932  n = 1184 (51) | — | — |
| Glomerulonephritis | 1.07 (0.88–1.31)  p = 0.475; q = 0.899  n = 1383 (116) | 0.93 (0.76–1.14)  p = 0.492; q = 0.917  n = 1229 (114) | 0.98 (0.73–1.30)  p = 0.876; q = 0.932  n = 1184 (51) | — | — |
| Hematuria | 0.98 (0.79–1.20)  p = 0.813; q = 0.899  n = 1383 (116) | 1.12 (0.91–1.37)  p = 0.299; q = 0.917  n = 1229 (114) | 1.09 (0.80–1.48)  p = 0.570; q = 0.932  n = 1184 (51) | — | — |
| Hypothyroidism | 0.88 (0.72–1.07)  p = 0.199; q = 0.899  n = 1383 (116) | 1.00 (0.82–1.22)  p = 0.996; q = 0.996  n = 1229 (114) | 0.98 (0.73–1.31)  p = 0.881; q = 0.932  n = 1184 (51) | — | — |
| Other urinary system disorders | 1.00 (0.82–1.21)  p = 0.983; q = 0.983  n = 1383 (116) | 1.23 (1.01–1.50)  p = 0.040; q = 0.551  n = 1229 (114) | 0.97 (0.73–1.29)  p = 0.830; q = 0.932  n = 1184 (51) | — | — |
| Polyuria | 0.98 (0.80–1.20)  p = 0.846; q = 0.899  n = 1383 (116) | 1.07 (0.87–1.32)  p = 0.507; q = 0.917  n = 1229 (114) | 0.96 (0.71–1.29)  p = 0.782; q = 0.932  n = 1184 (51) | — | — |
| Psoriasis | 0.95 (0.77–1.16)  p = 0.607; q = 0.899  n = 1383 (116) | 1.06 (0.86–1.30)  p = 0.598; q = 0.924  n = 1229 (114) | 1.28 (0.95–1.72)  p = 0.110; q = 0.624  n = 1184 (51) | — | — |
| Sjögren syndrome | — | — | — | — | — |
| Type 1 diabetes mellitus | 1.05 (0.87–1.28)  p = 0.612; q = 0.899  n = 1383 (116) | 0.94 (0.78–1.14)  p = 0.540; q = 0.917  n = 1229 (114) | 1.03 (0.78–1.37)  p = 0.830; q = 0.932  n = 1184 (51) | — | — |
| Ulcerative colitis | 1.03 (0.84–1.25)  p = 0.797; q = 0.899  n = 1383 (116) | 0.98 (0.80–1.19)  p = 0.812; q = 0.986  n = 1229 (114) | 0.93 (0.69–1.24)  p = 0.607; q = 0.932  n = 1184 (51) | — | — |
| Vitiligo | 0.90 (0.74–1.10)  p = 0.303; q = 0.899  n = 1383 (116) | 1.02 (0.85–1.24)  p = 0.803; q = 0.986  n = 1229 (114) | 1.31 (0.98–1.75)  p = 0.065; q = 0.624  n = 1184 (51) | — | — |

**AFR – ADHD symptoms**

| **Disorder** | **Baseline** | **Year 1** | **Year 2** | **Year 3** | **Year 4** |
| --- | --- | --- | --- | --- | --- |
| Abdominal and pelvic pain | 1.09 (0.91–1.32)  p = 0.357; q = 0.937  n = 1386 (132) | 1.07 (0.85–1.35)  p = 0.544; q = 0.969  n = 1230 (84) | 0.97 (0.76–1.23)  p = 0.779; q = 0.928  n = 1185 (76) | 0.85 (0.65–1.11)  p = 0.237; q = 0.479  n = 1069 (64) | 0.79 (0.52–1.21)  p = 0.280; q = 0.791  n = 417 (25) |
| Alopecia areata | 0.90 (0.74–1.09)  p = 0.293; q = 0.937  n = 1386 (132) | 0.98 (0.77–1.24)  p = 0.837; q = 0.969  n = 1230 (84) | 1.06 (0.82–1.36)  p = 0.667; q = 0.928  n = 1185 (76) | 1.03 (0.78–1.35)  p = 0.845; q = 0.995  n = 1069 (64) | 1.51 (0.95–2.38)  p = 0.078; q = 0.704  n = 417 (25) |
| Ankylosing spondylitis | — | — | — | — | — |
| Behçet syndrome | — | — | — | — | — |
| Crohn disease | 0.91 (0.76–1.09)  p = 0.292; q = 0.937  n = 1386 (132) | 1.05 (0.84–1.31)  p = 0.690; q = 0.969  n = 1230 (84) | 0.91 (0.72–1.16)  p = 0.454; q = 0.928  n = 1185 (76) | 0.72 (0.55–0.93)  p = 0.014; q = 0.236  n = 1069 (64) | 0.86 (0.58–1.28)  p = 0.465; q = 0.791  n = 417 (25) |
| Cystitis | 0.96 (0.79–1.16)  p = 0.661; q = 0.937  n = 1386 (132) | 0.99 (0.79–1.25)  p = 0.965; q = 0.969  n = 1230 (84) | 0.82 (0.64–1.05)  p = 0.113; q = 0.928  n = 1185 (76) | 0.77 (0.59–1.01)  p = 0.055; q = 0.472  n = 1069 (64) | 0.90 (0.59–1.38)  p = 0.631; q = 0.906  n = 417 (25) |
| Dysuria | 0.94 (0.79–1.13)  p = 0.533; q = 0.937  n = 1386 (132) | 0.99 (0.79–1.24)  p = 0.952; q = 0.969  n = 1230 (84) | 0.86 (0.68–1.09)  p = 0.222; q = 0.928  n = 1185 (76) | 1.00 (0.77–1.31)  p = 0.983; q = 0.995  n = 1069 (64) | 0.82 (0.55–1.23)  p = 0.343; q = 0.791  n = 417 (25) |
| Glomerulonephritis | 0.99 (0.83–1.19)  p = 0.945; q = 0.945  n = 1386 (132) | 1.05 (0.84–1.31)  p = 0.648; q = 0.969  n = 1230 (84) | 0.99 (0.78–1.25)  p = 0.902; q = 0.928  n = 1185 (76) | 1.11 (0.86–1.44)  p = 0.429; q = 0.663  n = 1069 (64) | 1.18 (0.77–1.81)  p = 0.459; q = 0.791  n = 417 (25) |
| Hematuria | 0.94 (0.78–1.14)  p = 0.514; q = 0.937  n = 1386 (132) | 0.86 (0.68–1.08)  p = 0.194; q = 0.969  n = 1230 (84) | 0.92 (0.72–1.19)  p = 0.533; q = 0.928  n = 1185 (76) | 0.85 (0.64–1.12)  p = 0.240; q = 0.479  n = 1069 (64) | 0.93 (0.60–1.44)  p = 0.746; q = 0.906  n = 417 (25) |
| Hypothyroidism | 0.97 (0.81–1.17)  p = 0.774; q = 0.945  n = 1386 (132) | 0.89 (0.71–1.12)  p = 0.324; q = 0.969  n = 1230 (84) | 0.79 (0.62–1.02)  p = 0.066; q = 0.928  n = 1185 (76) | 0.85 (0.64–1.11)  p = 0.233; q = 0.479  n = 1069 (64) | 0.79 (0.51–1.22)  p = 0.281; q = 0.791  n = 417 (25) |
| Other urinary system disorders | 1.01 (0.85–1.22)  p = 0.879; q = 0.945  n = 1386 (132) | 1.00 (0.80–1.24)  p = 0.969; q = 0.969  n = 1230 (84) | 1.15 (0.90–1.45)  p = 0.260; q = 0.928  n = 1185 (76) | 0.90 (0.68–1.17)  p = 0.427; q = 0.663  n = 1069 (64) | 1.19 (0.78–1.80)  p = 0.421; q = 0.791  n = 417 (25) |
| Polyuria | 0.99 (0.82–1.20)  p = 0.930; q = 0.945  n = 1386 (132) | 0.92 (0.73–1.16)  p = 0.483; q = 0.969  n = 1230 (84) | 0.99 (0.77–1.27)  p = 0.928; q = 0.928  n = 1185 (76) | 0.83 (0.63–1.10)  p = 0.195; q = 0.479  n = 1069 (64) | 1.41 (0.91–2.17)  p = 0.124; q = 0.704  n = 417 (25) |
| Psoriasis | 0.96 (0.79–1.16)  p = 0.657; q = 0.937  n = 1386 (132) | 1.02 (0.80–1.29)  p = 0.878; q = 0.969  n = 1230 (84) | 1.07 (0.83–1.36)  p = 0.617; q = 0.928  n = 1185 (76) | 0.96 (0.73–1.26)  p = 0.755; q = 0.995  n = 1069 (64) | 1.42 (0.92–2.18)  p = 0.113; q = 0.704  n = 417 (25) |
| Sjögren syndrome | — | — | — | — | — |
| Type 1 diabetes mellitus | 1.06 (0.88–1.26)  p = 0.553; q = 0.937  n = 1386 (132) | 0.90 (0.72–1.13)  p = 0.369; q = 0.969  n = 1230 (84) | 1.03 (0.81–1.30)  p = 0.821; q = 0.928  n = 1185 (76) | 1.18 (0.91–1.54)  p = 0.211; q = 0.479  n = 1069 (64) | 1.07 (0.72–1.59)  p = 0.722; q = 0.906  n = 417 (25) |
| Ulcerative colitis | 0.84 (0.70–1.01)  p = 0.058; q = 0.496  n = 1386 (132) | 0.98 (0.78–1.22)  p = 0.834; q = 0.969  n = 1230 (84) | 0.92 (0.72–1.17)  p = 0.489; q = 0.928  n = 1185 (76) | 0.86 (0.66–1.12)  p = 0.253; q = 0.479  n = 1069 (64) | 0.93 (0.61–1.42)  p = 0.737; q = 0.906  n = 417 (25) |
| Vitiligo | 0.99 (0.82–1.18)  p = 0.880; q = 0.945  n = 1386 (132) | 1.03 (0.83–1.29)  p = 0.761; q = 0.969  n = 1230 (84) | 0.93 (0.74–1.19)  p = 0.578; q = 0.928  n = 1185 (76) | 1.01 (0.78–1.31)  p = 0.947; q = 0.995  n = 1069 (64) | 0.97 (0.65–1.43)  p = 0.870; q = 0.976  n = 417 (25) |

**AFR – ASD (CBCL)**

| **Disorder** | **Baseline** | **Year 1** | **Year 2** | **Year 3** | **Year 4** |
| --- | --- | --- | --- | --- | --- |
| Abdominal and pelvic pain | 0.93 (0.73–1.18)  p = 0.545; q = 0.934  n = 1399 (76) | 1.17 (0.85–1.61)  p = 0.346; q = 0.683  n = 1242 (42) | 0.94 (0.68–1.30)  p = 0.704; q = 0.921  n = 1206 (41) | 0.84 (0.60–1.19)  p = 0.329; q = 0.706  n = 1042 (39) | 0.67 (0.40–1.12)  p = 0.127; q = 0.758  n = 411 (18) |
| Alopecia areata | 0.98 (0.76–1.26)  p = 0.881; q = 0.934  n = 1399 (76) | 1.24 (0.89–1.73)  p = 0.212; q = 0.671  n = 1242 (42) | 1.12 (0.80–1.56)  p = 0.512; q = 0.897  n = 1206 (41) | 1.24 (0.87–1.76)  p = 0.238; q = 0.706  n = 1042 (39) | 0.96 (0.56–1.65)  p = 0.885; q = 0.996  n = 411 (18) |
| Ankylosing spondylitis | — | — | — | — | — |
| Behçet syndrome | — | — | — | — | — |
| Crohn disease | 0.96 (0.76–1.22)  p = 0.744; q = 0.934  n = 1399 (76) | 0.84 (0.61–1.15)  p = 0.267; q = 0.671  n = 1242 (42) | 0.85 (0.62–1.16)  p = 0.307; q = 0.652  n = 1206 (41) | 0.96 (0.69–1.34)  p = 0.813; q = 0.942  n = 1042 (39) | 0.91 (0.59–1.41)  p = 0.673; q = 0.880  n = 411 (18) |
| Cystitis | 0.92 (0.72–1.18)  p = 0.524; q = 0.934  n = 1399 (76) | 1.09 (0.79–1.51)  p = 0.609; q = 0.796  n = 1242 (42) | 0.65 (0.47–0.91)  p = 0.011; q = 0.182  n = 1206 (41) | 1.17 (0.83–1.65)  p = 0.362; q = 0.706  n = 1042 (39) | 0.81 (0.49–1.33)  p = 0.401; q = 0.758  n = 411 (18) |
| Dysuria | 0.96 (0.76–1.21)  p = 0.728; q = 0.934  n = 1399 (76) | 0.87 (0.64–1.20)  p = 0.402; q = 0.683  n = 1242 (42) | 1.01 (0.73–1.39)  p = 0.947; q = 0.947  n = 1206 (41) | 0.89 (0.64–1.23)  p = 0.484; q = 0.706  n = 1042 (39) | 0.74 (0.46–1.20)  p = 0.227; q = 0.758  n = 411 (18) |
| Glomerulonephritis | 0.92 (0.73–1.16)  p = 0.483; q = 0.934  n = 1399 (76) | 0.87 (0.63–1.20)  p = 0.392; q = 0.683  n = 1242 (42) | 0.78 (0.57–1.07)  p = 0.117; q = 0.498  n = 1206 (41) | 0.83 (0.60–1.16)  p = 0.284; q = 0.706  n = 1042 (39) | 0.68 (0.40–1.14)  p = 0.142; q = 0.758  n = 411 (18) |
| Hematuria | 1.04 (0.81–1.34)  p = 0.747; q = 0.934  n = 1399 (76) | 1.02 (0.74–1.43)  p = 0.886; q = 0.890  n = 1242 (42) | 0.80 (0.57–1.12)  p = 0.190; q = 0.535  n = 1206 (41) | 0.75 (0.53–1.07)  p = 0.118; q = 0.706  n = 1042 (39) | 0.75 (0.45–1.25)  p = 0.268; q = 0.758  n = 411 (18) |
| Hypothyroidism | 1.02 (0.80–1.30)  p = 0.854; q = 0.934  n = 1399 (76) | 0.98 (0.71–1.35)  p = 0.890; q = 0.890  n = 1242 (42) | 0.81 (0.59–1.13)  p = 0.220; q = 0.535  n = 1206 (41) | 0.99 (0.70–1.40)  p = 0.942; q = 0.942  n = 1042 (39) | 0.84 (0.49–1.42)  p = 0.510; q = 0.788  n = 411 (18) |
| Other urinary system disorders | 0.99 (0.78–1.26)  p = 0.934; q = 0.934  n = 1399 (76) | 1.21 (0.88–1.67)  p = 0.238; q = 0.671  n = 1242 (42) | 1.02 (0.74–1.40)  p = 0.904; q = 0.947  n = 1206 (41) | 1.13 (0.80–1.59)  p = 0.498; q = 0.706  n = 1042 (39) | 1.74 (1.04–2.92)  p = 0.035; q = 0.599  n = 411 (18) |
| Polyuria | 0.99 (0.77–1.27)  p = 0.923; q = 0.934  n = 1399 (76) | 0.94 (0.67–1.31)  p = 0.709; q = 0.860  n = 1242 (42) | 0.80 (0.57–1.11)  p = 0.184; q = 0.535  n = 1206 (41) | 0.88 (0.62–1.24)  p = 0.459; q = 0.706  n = 1042 (39) | 1.06 (0.64–1.77)  p = 0.812; q = 0.986  n = 411 (18) |
| Psoriasis | 1.22 (0.95–1.56)  p = 0.118; q = 0.934  n = 1399 (76) | 0.73 (0.52–1.02)  p = 0.067; q = 0.566  n = 1242 (42) | 1.04 (0.74–1.45)  p = 0.831; q = 0.947  n = 1206 (41) | 0.93 (0.66–1.32)  p = 0.699; q = 0.915  n = 1042 (39) | 0.88 (0.53–1.46)  p = 0.630; q = 0.880  n = 411 (18) |
| Sjögren syndrome | — | — | — | — | — |
| Type 1 diabetes mellitus | 1.04 (0.82–1.31)  p = 0.764; q = 0.934  n = 1399 (76) | 0.90 (0.66–1.23)  p = 0.508; q = 0.784  n = 1242 (42) | 1.38 (1.00–1.91)  p = 0.048; q = 0.406  n = 1206 (41) | 1.13 (0.81–1.58)  p = 0.462; q = 0.706  n = 1042 (39) | 1.24 (0.78–1.96)  p = 0.369; q = 0.758  n = 411 (18) |
| Ulcerative colitis | 0.95 (0.75–1.21)  p = 0.690; q = 0.934  n = 1399 (76) | 0.96 (0.70–1.33)  p = 0.814; q = 0.890  n = 1242 (42) | 0.76 (0.55–1.05)  p = 0.095; q = 0.498  n = 1206 (41) | 0.82 (0.58–1.15)  p = 0.255; q = 0.706  n = 1042 (39) | 1.00 (0.61–1.64)  p = 0.996; q = 0.996  n = 411 (18) |
| Vitiligo | 1.03 (0.81–1.30)  p = 0.821; q = 0.934  n = 1399 (76) | 1.23 (0.91–1.68)  p = 0.181; q = 0.671  n = 1242 (42) | 1.02 (0.74–1.40)  p = 0.910; q = 0.947  n = 1206 (41) | 1.27 (0.91–1.76)  p = 0.164; q = 0.706  n = 1042 (39) | 0.79 (0.50–1.27)  p = 0.335; q = 0.758  n = 411 (18) |

**AFR – ASD (screener)**

| **Disorder** | **Baseline** | **Year 1** | **Year 2** | **Year 3** | **Year 4** |
| --- | --- | --- | --- | --- | --- |
| Abdominal and pelvic pain | 0.95 (0.62–1.47)  p = 0.833; q = 0.922  n = 1399 (23) | 0.96 (0.62–1.47)  p = 0.837; q = 0.943  n = 1399 (23) | 0.93 (0.60–1.45)  p = 0.761; q = 0.959  n = 1399 (23) | 0.80 (0.48–1.33)  p = 0.392; q = 0.741  n = 1399 (23) | 0.80 (0.35–1.83)  p = 0.600; q = 0.927  n = 1399 (23) |
| Alopecia areata | 0.75 (0.48–1.18)  p = 0.209; q = 0.575  n = 1399 (23) | 0.75 (0.48–1.19)  p = 0.223; q = 0.569  n = 1399 (23) | 0.78 (0.49–1.24)  p = 0.289; q = 0.622  n = 1399 (23) | 0.68 (0.40–1.14)  p = 0.146; q = 0.606  n = 1399 (23) | 0.31 (0.10–0.94)  p = 0.039; q = 0.219  n = 1399 (23) |
| Ankylosing spondylitis | — | — | — | — | — |
| Behçet syndrome | — | — | — | — | — |
| Crohn disease | 1.11 (0.72–1.70)  p = 0.645; q = 0.914  n = 1399 (23) | 1.09 (0.71–1.67)  p = 0.690; q = 0.893  n = 1399 (23) | 1.04 (0.67–1.62)  p = 0.853; q = 0.959  n = 1399 (23) | 1.13 (0.69–1.87)  p = 0.621; q = 0.813  n = 1399 (23) | 1.03 (0.42–2.50)  p = 0.954; q = 0.954  n = 1399 (23) |
| Cystitis | 1.11 (0.72–1.72)  p = 0.630; q = 0.914  n = 1399 (23) | 1.10 (0.71–1.71)  p = 0.666; q = 0.893  n = 1399 (23) | 1.04 (0.66–1.63)  p = 0.865; q = 0.959  n = 1399 (23) | 1.21 (0.73–2.02)  p = 0.458; q = 0.748  n = 1399 (23) | 0.77 (0.32–1.85)  p = 0.558; q = 0.927  n = 1399 (23) |
| Dysuria | 0.94 (0.62–1.44)  p = 0.778; q = 0.922  n = 1399 (23) | 0.93 (0.61–1.43)  p = 0.736; q = 0.893  n = 1399 (23) | 0.99 (0.64–1.53)  p = 0.959; q = 0.959  n = 1399 (23) | 1.18 (0.70–1.97)  p = 0.536; q = 0.759  n = 1399 (23) | 1.41 (0.58–3.41)  p = 0.453; q = 0.927  n = 1399 (23) |
| Glomerulonephritis | 1.11 (0.73–1.69)  p = 0.620; q = 0.914  n = 1399 (23) | 1.10 (0.72–1.68)  p = 0.660; q = 0.893  n = 1399 (23) | 1.07 (0.70–1.64)  p = 0.744; q = 0.959  n = 1399 (23) | 0.95 (0.59–1.55)  p = 0.852; q = 0.885  n = 1399 (23) | 0.61 (0.22–1.68)  p = 0.337; q = 0.927  n = 1399 (23) |
| Hematuria | 1.31 (0.84–2.06)  p = 0.235; q = 0.575  n = 1399 (23) | 1.31 (0.84–2.04)  p = 0.234; q = 0.569  n = 1399 (23) | 1.27 (0.80–2.01)  p = 0.309; q = 0.622  n = 1399 (23) | 1.11 (0.65–1.89)  p = 0.698; q = 0.848  n = 1399 (23) | 1.11 (0.40–3.05)  p = 0.841; q = 0.935  n = 1399 (23) |
| Hypothyroidism | 0.75 (0.49–1.14)  p = 0.180; q = 0.575  n = 1399 (23) | 0.76 (0.50–1.17)  p = 0.220; q = 0.569  n = 1399 (23) | 0.72 (0.46–1.12)  p = 0.145; q = 0.622  n = 1399 (23) | 0.74 (0.44–1.23)  p = 0.241; q = 0.683  n = 1399 (23) | 0.65 (0.25–1.71)  p = 0.381; q = 0.927  n = 1399 (23) |
| Other urinary system disorders | 1.22 (0.80–1.86)  p = 0.349; q = 0.741  n = 1399 (23) | 1.21 (0.79–1.83)  p = 0.379; q = 0.716  n = 1399 (23) | 1.27 (0.82–1.95)  p = 0.281; q = 0.622  n = 1399 (23) | 1.20 (0.72–1.97)  p = 0.484; q = 0.748  n = 1399 (23) | 0.93 (0.37–2.35)  p = 0.880; q = 0.935  n = 1399 (23) |
| Polyuria | 0.69 (0.45–1.07)  p = 0.098; q = 0.575  n = 1399 (23) | 0.69 (0.44–1.06)  p = 0.090; q = 0.569  n = 1399 (23) | 0.72 (0.46–1.12)  p = 0.140; q = 0.622  n = 1399 (23) | 0.66 (0.39–1.13)  p = 0.128; q = 0.606  n = 1399 (23) | 0.31 (0.10–0.93)  p = 0.036; q = 0.219  n = 1399 (23) |
| Psoriasis | 1.08 (0.70–1.67)  p = 0.736; q = 0.922  n = 1399 (23) | 1.09 (0.70–1.70)  p = 0.698; q = 0.893  n = 1399 (23) | 1.02 (0.65–1.60)  p = 0.943; q = 0.959  n = 1399 (23) | 0.96 (0.57–1.63)  p = 0.885; q = 0.885  n = 1399 (23) | 0.92 (0.37–2.30)  p = 0.862; q = 0.935  n = 1399 (23) |
| Sjögren syndrome | — | — | — | — | — |
| Type 1 diabetes mellitus | 1.30 (0.85–2.01)  p = 0.226; q = 0.575  n = 1399 (23) | 1.31 (0.86–2.01)  p = 0.207; q = 0.569  n = 1399 (23) | 1.30 (0.84–2.03)  p = 0.238; q = 0.622  n = 1399 (23) | 1.60 (0.97–2.66)  p = 0.066; q = 0.562  n = 1399 (23) | 1.34 (0.57–3.14)  p = 0.506; q = 0.927  n = 1399 (23) |
| Ulcerative colitis | 1.30 (0.84–2.02)  p = 0.237; q = 0.575  n = 1399 (23) | 1.31 (0.85–2.03)  p = 0.225; q = 0.569  n = 1399 (23) | 1.31 (0.83–2.06)  p = 0.246; q = 0.622  n = 1399 (23) | 1.42 (0.85–2.36)  p = 0.178; q = 0.606  n = 1399 (23) | 4.13 (1.37–12.42)  p = 0.012; q = 0.196  n = 1399 (23) |
| Vitiligo | 0.99 (0.66–1.50)  p = 0.981; q = 0.981  n = 1399 (23) | 1.01 (0.67–1.51)  p = 0.979; q = 0.979  n = 1399 (23) | 1.10 (0.72–1.67)  p = 0.670; q = 0.959  n = 1399 (23) | 0.95 (0.59–1.53)  p = 0.832; q = 0.885  n = 1399 (23) | 0.69 (0.29–1.63)  p = 0.392; q = 0.927  n = 1399 (23) |

**AMR – ADHD diagnosis**

| **Disorder** | **Baseline** | **Year 1** | **Year 2** | **Year 3** | **Year 4** |
| --- | --- | --- | --- | --- | --- |
| Abdominal and pelvic pain | 1.26 (1.02–1.55)  p = 0.029; q = 0.146  n = 1708 (96) | 1.32 (1.08–1.61)  p = 0.006; q = 0.057  n = 1564 (110) | 0.95 (0.74–1.21)  p = 0.676; q = 0.845  n = 1513 (71) | — | — |
| Alopecia areata | — | — | — | — | — |
| Ankylosing spondylitis | — | — | — | — | — |
| Behçet syndrome | — | — | — | — | — |
| Crohn disease | — | — | — | — | — |
| Cystitis | 0.94 (0.76–1.15)  p = 0.523; q = 0.926  n = 1708 (96) | 1.00 (0.82–1.21)  p = 0.983; q = 0.983  n = 1564 (110) | 1.02 (0.80–1.29)  p = 0.893; q = 0.893  n = 1513 (71) | — | — |
| Dysuria | 0.94 (0.76–1.15)  p = 0.545; q = 0.926  n = 1708 (96) | 0.91 (0.75–1.10)  p = 0.323; q = 0.645  n = 1564 (110) | 0.91 (0.72–1.16)  p = 0.469; q = 0.845  n = 1513 (71) | — | — |
| Glomerulonephritis | — | — | — | — | — |
| Hematuria | 1.00 (0.82–1.23)  p = 0.982; q = 0.982  n = 1708 (96) | 0.95 (0.78–1.15)  p = 0.610; q = 0.727  n = 1564 (110) | 1.11 (0.87–1.42)  p = 0.390; q = 0.845  n = 1513 (71) | — | — |
| Hypothyroidism | — | — | — | — | — |
| Other urinary system disorders | — | — | — | — | — |
| Polyuria | — | — | — | — | — |
| Psoriasis | 0.99 (0.80–1.21)  p = 0.891; q = 0.982  n = 1708 (96) | 0.95 (0.78–1.16)  p = 0.622; q = 0.727  n = 1564 (110) | 0.82 (0.64–1.05)  p = 0.108; q = 0.845  n = 1513 (71) | — | — |
| Sjögren syndrome | — | — | — | — | — |
| Type 1 diabetes mellitus | 0.96 (0.78–1.18)  p = 0.683; q = 0.975  n = 1708 (96) | 0.88 (0.73–1.07)  p = 0.207; q = 0.517  n = 1564 (110) | 1.15 (0.90–1.46)  p = 0.252; q = 0.845  n = 1513 (71) | — | — |
| Ulcerative colitis | — | — | — | — | — |
| Vitiligo | 1.31 (1.06–1.61)  p = 0.012; q = 0.122  n = 1708 (96) | 1.15 (0.94–1.40)  p = 0.169; q = 0.517  n = 1564 (110) | 1.12 (0.87–1.43)  p = 0.375; q = 0.845  n = 1513 (71) | — | — |

**AMR – ADHD symptoms**

| **Disorder** | **Baseline** | **Year 1** | **Year 2** | **Year 3** | **Year 4** |
| --- | --- | --- | --- | --- | --- |
| Abdominal and pelvic pain | 1.28 (1.05–1.55)  p = 0.015; q = 0.145  n = 1711 (107) | 1.08 (0.87–1.34)  p = 0.481; q = 0.627  n = 1569 (92) | 1.35 (1.09–1.66)  p = 0.005; q = 0.051  n = 1515 (95) | 1.01 (0.82–1.25)  p = 0.893; q = 0.939  n = 1512 (94) | 1.08 (0.75–1.56)  p = 0.665; q = 0.831  n = 723 (29) |
| Alopecia areata | — | — | — | — | — |
| Ankylosing spondylitis | — | — | — | — | — |
| Behçet syndrome | — | — | — | — | — |
| Crohn disease | — | — | — | — | — |
| Cystitis | 0.93 (0.77–1.13)  p = 0.462; q = 0.660  n = 1711 (107) | 1.07 (0.86–1.32)  p = 0.564; q = 0.627  n = 1569 (92) | 1.01 (0.82–1.24)  p = 0.954; q = 0.954  n = 1515 (95) | 1.10 (0.89–1.35)  p = 0.380; q = 0.780  n = 1512 (94) | 1.02 (0.70–1.47)  p = 0.928; q = 0.970  n = 723 (29) |
| Dysuria | 0.99 (0.81–1.20)  p = 0.907; q = 0.959  n = 1711 (107) | 1.06 (0.85–1.31)  p = 0.611; q = 0.627  n = 1569 (92) | 0.84 (0.68–1.03)  p = 0.090; q = 0.450  n = 1515 (95) | 0.99 (0.81–1.22)  p = 0.939; q = 0.939  n = 1512 (94) | 0.91 (0.63–1.32)  p = 0.625; q = 0.831  n = 723 (29) |
| Glomerulonephritis | — | — | — | — | — |
| Hematuria | 0.95 (0.78–1.15)  p = 0.592; q = 0.740  n = 1711 (107) | 1.21 (0.98–1.50)  p = 0.081; q = 0.431  n = 1569 (92) | 0.95 (0.77–1.17)  p = 0.642; q = 0.861  n = 1515 (95) | 0.94 (0.76–1.16)  p = 0.570; q = 0.932  n = 1512 (94) | 1.01 (0.70–1.45)  p = 0.970; q = 0.970  n = 723 (29) |
| Hypothyroidism | — | — | — | — | — |
| Other urinary system disorders | — | — | — | — | — |
| Polyuria | — | — | — | — | — |
| Psoriasis | 1.09 (0.89–1.32)  p = 0.402; q = 0.660  n = 1711 (107) | 0.87 (0.70–1.08)  p = 0.197; q = 0.493  n = 1569 (92) | 0.90 (0.73–1.11)  p = 0.333; q = 0.841  n = 1515 (95) | 0.91 (0.74–1.12)  p = 0.390; q = 0.780  n = 1512 (94) | 1.40 (0.97–2.04)  p = 0.076; q = 0.379  n = 723 (29) |
| Sjögren syndrome | — | — | — | — | — |
| Type 1 diabetes mellitus | 0.99 (0.82–1.21)  p = 0.959; q = 0.959  n = 1711 (107) | 1.06 (0.85–1.32)  p = 0.585; q = 0.627  n = 1569 (92) | 0.97 (0.79–1.19)  p = 0.778; q = 0.864  n = 1515 (95) | 1.05 (0.85–1.29)  p = 0.652; q = 0.932  n = 1512 (94) | 0.81 (0.56–1.19)  p = 0.293; q = 0.732  n = 723 (29) |
| Ulcerative colitis | — | — | — | — | — |
| Vitiligo | 1.21 (0.99–1.47)  p = 0.058; q = 0.289  n = 1711 (107) | 1.21 (0.97–1.50)  p = 0.086; q = 0.431  n = 1569 (92) | 1.11 (0.90–1.37)  p = 0.337; q = 0.841  n = 1515 (95) | 1.25 (1.01–1.55)  p = 0.038; q = 0.327  n = 1512 (94) | 1.25 (0.84–1.85)  p = 0.277; q = 0.732  n = 723 (29) |

**AMR – ASD (CBCL)**

| **Disorder** | **Baseline** | **Year 1** | **Year 2** | **Year 3** | **Year 4** |
| --- | --- | --- | --- | --- | --- |
| Abdominal and pelvic pain | 1.10 (0.85–1.43)  p = 0.476; q = 0.529  n = 1738 (56) | 1.09 (0.80–1.47)  p = 0.588; q = 0.943  n = 1592 (46) | 1.08 (0.83–1.41)  p = 0.545; q = 0.545  n = 1540 (57) | 0.98 (0.75–1.29)  p = 0.893; q = 0.940  n = 1475 (55) | 0.95 (0.63–1.43)  p = 0.802; q = 0.858  n = 701 (24) |
| Alopecia areata | — | — | — | — | — |
| Ankylosing spondylitis | — | — | — | — | — |
| Behçet syndrome | — | — | — | — | — |
| Crohn disease | — | — | — | — | — |
| Cystitis | 0.72 (0.55–0.93)  p = 0.012; q = 0.122  n = 1738 (56) | 0.78 (0.58–1.06)  p = 0.109; q = 0.589  n = 1592 (46) | 0.90 (0.69–1.17)  p = 0.423; q = 0.543  n = 1540 (57) | 0.96 (0.73–1.24)  p = 0.734; q = 0.918  n = 1475 (55) | 0.76 (0.51–1.15)  p = 0.193; q = 0.848  n = 701 (24) |
| Dysuria | 0.81 (0.62–1.06)  p = 0.124; q = 0.247  n = 1738 (56) | 0.95 (0.70–1.28)  p = 0.720; q = 0.943  n = 1592 (46) | 0.89 (0.68–1.15)  p = 0.361; q = 0.543  n = 1540 (57) | 1.13 (0.87–1.47)  p = 0.376; q = 0.627  n = 1475 (55) | 1.21 (0.81–1.83)  p = 0.351; q = 0.848  n = 701 (24) |
| Glomerulonephritis | — | — | — | — | — |
| Hematuria | 0.93 (0.72–1.21)  p = 0.591; q = 0.591  n = 1738 (56) | 1.07 (0.80–1.44)  p = 0.651; q = 0.943  n = 1592 (46) | 0.91 (0.70–1.18)  p = 0.477; q = 0.543  n = 1540 (57) | 0.88 (0.67–1.14)  p = 0.330; q = 0.627  n = 1475 (55) | 0.88 (0.59–1.31)  p = 0.525; q = 0.848  n = 701 (24) |
| Hypothyroidism | — | — | — | — | — |
| Other urinary system disorders | — | — | — | — | — |
| Polyuria | — | — | — | — | — |
| Psoriasis | 1.11 (0.86–1.45)  p = 0.422; q = 0.529  n = 1738 (56) | 0.99 (0.73–1.33)  p = 0.931; q = 0.943  n = 1592 (46) | 0.78 (0.60–1.01)  p = 0.058; q = 0.505  n = 1540 (57) | 0.92 (0.70–1.20)  p = 0.526; q = 0.751  n = 1475 (55) | 1.15 (0.76–1.74)  p = 0.516; q = 0.848  n = 701 (24) |
| Sjögren syndrome | — | — | — | — | — |
| Type 1 diabetes mellitus | 0.81 (0.62–1.05)  p = 0.110; q = 0.247  n = 1738 (56) | 0.96 (0.71–1.29)  p = 0.772; q = 0.943  n = 1592 (46) | 0.80 (0.62–1.04)  p = 0.101; q = 0.505  n = 1540 (57) | 0.83 (0.64–1.09)  p = 0.185; q = 0.507  n = 1475 (55) | 1.29 (0.85–1.97)  p = 0.233; q = 0.848  n = 701 (24) |
| Ulcerative colitis | — | — | — | — | — |
| Vitiligo | 1.31 (1.00–1.71)  p = 0.046; q = 0.232  n = 1738 (56) | 0.99 (0.73–1.34)  p = 0.943; q = 0.943  n = 1592 (46) | 1.19 (0.91–1.56)  p = 0.194; q = 0.543  n = 1540 (57) | 1.20 (0.91–1.57)  p = 0.203; q = 0.507  n = 1475 (55) | 1.22 (0.78–1.89)  p = 0.383; q = 0.848  n = 701 (24) |

**AMR – ASD (screener)**

| **Disorder** | **Baseline** | **Year 1** | **Year 2** | **Year 3** | **Year 4** |
| --- | --- | --- | --- | --- | --- |
| Abdominal and pelvic pain | 1.13 (0.73–1.75)  p = 0.585; q = 0.750  n = 1737 (20) | 1.20 (0.76–1.87)  p = 0.436; q = 0.603  n = 1737 (20) | 1.35 (0.83–2.19)  p = 0.229; q = 0.458  n = 1737 (20) | 1.25 (0.78–2.00)  p = 0.346; q = 0.693  n = 1737 (20) | 1.92 (0.96–3.84)  p = 0.064; q = 0.318  n = 1737 (20) |
| Alopecia areata | — | — | — | — | — |
| Ankylosing spondylitis | — | — | — | — | — |
| Behçet syndrome | — | — | — | — | — |
| Crohn disease | — | — | — | — | — |
| Cystitis | 0.70 (0.45–1.08)  p = 0.109; q = 0.309  n = 1737 (20) | 0.69 (0.44–1.08)  p = 0.103; q = 0.302  n = 1737 (20) | 0.74 (0.45–1.20)  p = 0.218; q = 0.458  n = 1737 (20) | 0.73 (0.45–1.17)  p = 0.192; q = 0.480  n = 1737 (20) | 0.89 (0.46–1.72)  p = 0.732; q = 0.871  n = 1737 (20) |
| Dysuria | 0.73 (0.47–1.13)  p = 0.155; q = 0.309  n = 1737 (20) | 0.72 (0.46–1.13)  p = 0.151; q = 0.302  n = 1737 (20) | 0.59 (0.36–0.97)  p = 0.039; q = 0.349  n = 1737 (20) | 0.66 (0.41–1.05)  p = 0.080; q = 0.350  n = 1737 (20) | 0.72 (0.39–1.34)  p = 0.300; q = 0.665  n = 1737 (20) |
| Glomerulonephritis | — | — | — | — | — |
| Hematuria | 1.05 (0.67–1.63)  p = 0.840; q = 0.840  n = 1737 (20) | 1.01 (0.64–1.58)  p = 0.978; q = 0.978  n = 1737 (20) | 0.79 (0.48–1.30)  p = 0.356; q = 0.535  n = 1737 (20) | 0.90 (0.56–1.47)  p = 0.680; q = 0.699  n = 1737 (20) | 0.76 (0.39–1.45)  p = 0.399; q = 0.665  n = 1737 (20) |
| Hypothyroidism | — | — | — | — | — |
| Other urinary system disorders | — | — | — | — | — |
| Polyuria | — | — | — | — | — |
| Psoriasis | 0.68 (0.44–1.07)  p = 0.093; q = 0.309  n = 1737 (20) | 0.63 (0.40–0.99)  p = 0.047; q = 0.302  n = 1737 (20) | 0.67 (0.41–1.09)  p = 0.105; q = 0.349  n = 1737 (20) | 0.63 (0.39–1.02)  p = 0.060; q = 0.350  n = 1737 (20) | 0.46 (0.21–0.97)  p = 0.042; q = 0.318  n = 1737 (20) |
| Sjögren syndrome | — | — | — | — | — |
| Type 1 diabetes mellitus | 0.89 (0.57–1.38)  p = 0.598; q = 0.750  n = 1737 (20) | 0.85 (0.54–1.34)  p = 0.482; q = 0.603  n = 1737 (20) | 0.81 (0.50–1.33)  p = 0.411; q = 0.535  n = 1737 (20) | 0.87 (0.54–1.41)  p = 0.574; q = 0.699  n = 1737 (20) | 0.57 (0.29–1.13)  p = 0.111; q = 0.368  n = 1737 (20) |
| Ulcerative colitis | — | — | — | — | — |
| Vitiligo | 1.41 (0.90–2.21)  p = 0.129; q = 0.309  n = 1737 (20) | 1.46 (0.92–2.32)  p = 0.108; q = 0.302  n = 1737 (20) | 1.06 (0.64–1.73)  p = 0.828; q = 0.828  n = 1737 (20) | 1.10 (0.68–1.79)  p = 0.699; q = 0.699  n = 1737 (20) | 1.41 (0.68–2.91)  p = 0.356; q = 0.665  n = 1737 (20) |

**EAS – ADHD diagnosis**

| **Disorder** | **Baseline** | **Year 1** | **Year 2** | **Year 3** | **Year 4** |
| --- | --- | --- | --- | --- | --- |
| Abdominal and pelvic pain | — | 1.27 (0.44–3.65)  p = 0.661; q = 0.905  n = 138 (6) | — | — | — |
| Alopecia areata | — | — | — | — | — |
| Ankylosing spondylitis | — | 1.36 (0.61–3.04)  p = 0.455; q = 0.868  n = 138 (6) | — | — | — |
| Behçet syndrome | — | 0.34 (0.10–1.18)  p = 0.090; q = 0.455  n = 138 (6) | — | — | — |
| Crohn disease | — | 0.89 (0.30–2.64)  p = 0.829; q = 0.905  n = 138 (6) | — | — | — |
| Cystitis | — | 3.92 (1.06–14.55)  p = 0.041; q = 0.455  n = 138 (6) | — | — | — |
| Dysuria | — | — | — | — | — |
| Glomerulonephritis | — | 0.76 (0.32–1.82)  p = 0.539; q = 0.905  n = 138 (6) | — | — | — |
| Hematuria | — | 0.91 (0.32–2.56)  p = 0.852; q = 0.905  n = 138 (6) | — | — | — |
| Hypothyroidism | — | 1.70 (0.66–4.39)  p = 0.275; q = 0.668  n = 138 (6) | — | — | — |
| Other urinary system disorders | — | 2.21 (0.67–7.24)  p = 0.192; q = 0.556  n = 138 (6) | — | — | — |
| Polyuria | — | 0.31 (0.08–1.18)  p = 0.086; q = 0.455  n = 138 (6) | — | — | — |
| Psoriasis | — | 0.67 (0.23–1.96)  p = 0.459; q = 0.868  n = 138 (6) | — | — | — |
| Sjögren syndrome | — | 0.26 (0.03–2.01)  p = 0.196; q = 0.556  n = 138 (6) | — | — | — |
| Type 1 diabetes mellitus | — | 3.21 (0.78–13.24)  p = 0.107; q = 0.455  n = 138 (6) | — | — | — |
| Ulcerative colitis | — | — | — | — | — |
| Vitiligo | — | 0.80 (0.08–7.75)  p = 0.849; q = 0.905  n = 138 (6) | — | — | — |

**EAS – ADHD symptoms**

| **Disorder** | **Baseline** | **Year 1** | **Year 2** | **Year 3** | **Year 4** |
| --- | --- | --- | --- | --- | --- |
| Abdominal and pelvic pain | 0.15 (0.03–0.88)  p = 0.035; q = 0.298  n = 145 (5) | 1.23 (0.50–3.03)  p = 0.651; q = 0.922  n = 138 (7) | — | — | — |
| Alopecia areata | — | — | — | — | — |
| Ankylosing spondylitis | 1.39 (0.48–4.02)  p = 0.544; q = 0.835  n = 145 (5) | 1.32 (0.53–3.30)  p = 0.553; q = 0.854  n = 138 (7) | — | — | — |
| Behçet syndrome | 0.48 (0.13–1.80)  p = 0.280; q = 0.596  n = 145 (5) | 0.44 (0.16–1.22)  p = 0.114; q = 0.620  n = 138 (7) | — | — | — |
| Crohn disease | 1.15 (0.36–3.68)  p = 0.816; q = 0.840  n = 145 (5) | 0.84 (0.31–2.26)  p = 0.735; q = 0.937  n = 138 (7) | — | — | — |
| Cystitis | 1.12 (0.37–3.34)  p = 0.840; q = 0.840  n = 145 (5) | 1.08 (0.39–2.98)  p = 0.881; q = 0.947  n = 138 (7) | — | — | — |
| Dysuria | — | — | — | — | — |
| Glomerulonephritis | 1.66 (0.46–5.99)  p = 0.441; q = 0.833  n = 145 (5) | 1.40 (0.55–3.54)  p = 0.479; q = 0.854  n = 138 (7) | — | — | — |
| Hematuria | 2.15 (0.60–7.73)  p = 0.242; q = 0.596  n = 145 (5) | 2.21 (0.76–6.41)  p = 0.144; q = 0.620  n = 138 (7) | — | — | — |
| Hypothyroidism | 1.46 (0.49–4.34)  p = 0.498; q = 0.835  n = 145 (5) | 1.04 (0.37–2.93)  p = 0.943; q = 0.947  n = 138 (7) | — | — | — |
| Other urinary system disorders | 0.46 (0.12–1.75)  p = 0.257; q = 0.596  n = 145 (5) | 1.52 (0.53–4.37)  p = 0.440; q = 0.854  n = 138 (7) | — | — | — |
| Polyuria | 1.24 (0.35–4.42)  p = 0.737; q = 0.835  n = 145 (5) | 0.73 (0.29–1.85)  p = 0.510; q = 0.854  n = 138 (7) | — | — | — |
| Psoriasis | 0.72 (0.20–2.56)  p = 0.613; q = 0.835  n = 145 (5) | 0.97 (0.35–2.64)  p = 0.947; q = 0.947  n = 138 (7) | — | — | — |
| Sjögren syndrome | 1.55 (0.17–14.36)  p = 0.702; q = 0.835  n = 145 (5) | 4.49 (0.61–33.06)  p = 0.140; q = 0.620  n = 138 (7) | — | — | — |
| Type 1 diabetes mellitus | 2.25 (0.63–8.11)  p = 0.213; q = 0.596  n = 145 (5) | 0.54 (0.20–1.49)  p = 0.237; q = 0.690  n = 138 (7) | — | — | — |
| Ulcerative colitis | — | — | — | — | — |
| Vitiligo | 14.14 (0.37–534.77)  p = 0.153; q = 0.596  n = 145 (5) | 4.69 (0.58–37.67)  p = 0.146; q = 0.620  n = 138 (7) | — | — | — |

**EAS – ASD (CBCL)**

| **Disorder** | **Baseline** | **Year 1** | **Year 2** | **Year 3** | **Year 4** |
| --- | --- | --- | --- | --- | --- |
| Abdominal and pelvic pain | — | 0.43 (0.13–1.36)  p = 0.149; q = 0.684  n = 138 (5) | — | — | — |
| Alopecia areata | — | — | — | — | — |
| Ankylosing spondylitis | — | 1.45 (0.65–3.21)  p = 0.364; q = 0.721  n = 138 (5) | — | — | — |
| Behçet syndrome | — | 0.54 (0.18–1.61)  p = 0.270; q = 0.684  n = 138 (5) | — | — | — |
| Crohn disease | — | 0.75 (0.26–2.15)  p = 0.594; q = 0.721  n = 138 (5) | — | — | — |
| Cystitis | — | 0.85 (0.35–2.09)  p = 0.725; q = 0.771  n = 138 (5) | — | — | — |
| Dysuria | — | — | — | — | — |
| Glomerulonephritis | — | 1.34 (0.54–3.35)  p = 0.527; q = 0.721  n = 138 (5) | — | — | — |
| Hematuria | — | 0.52 (0.18–1.46)  p = 0.213; q = 0.684  n = 138 (5) | — | — | — |
| Hypothyroidism | — | 1.33 (0.49–3.56)  p = 0.575; q = 0.721  n = 138 (5) | — | — | — |
| Other urinary system disorders | — | 2.59 (0.73–9.21)  p = 0.141; q = 0.684  n = 138 (5) | — | — | — |
| Polyuria | — | 0.65 (0.24–1.80)  p = 0.409; q = 0.721  n = 138 (5) | — | — | — |
| Psoriasis | — | 1.96 (0.72–5.32)  p = 0.185; q = 0.684  n = 138 (5) | — | — | — |
| Sjögren syndrome | — | 2.56 (0.46–14.25)  p = 0.282; q = 0.684  n = 138 (5) | — | — | — |
| Type 1 diabetes mellitus | — | 0.75 (0.30–1.89)  p = 0.545; q = 0.721  n = 138 (5) | — | — | — |
| Ulcerative colitis | — | — | — | — | — |
| Vitiligo | — | 1.49 (0.21–10.58)  p = 0.687; q = 0.771  n = 138 (5) | — | — | — |

**EAS – ASD (screener)**

| **Disorder** | **Baseline** | **Year 1** | **Year 2** | **Year 3** | **Year 4** |
| --- | --- | --- | --- | --- | --- |
| Abdominal and pelvic pain | — | — | — | — | — |
| Alopecia areata | — | — | — | — | — |
| Ankylosing spondylitis | — | — | — | — | — |
| Behçet syndrome | — | — | — | — | — |
| Crohn disease | — | — | — | — | — |
| Cystitis | — | — | — | — | — |
| Dysuria | — | — | — | — | — |
| Glomerulonephritis | — | — | — | — | — |
| Hematuria | — | — | — | — | — |
| Hypothyroidism | — | — | — | — | — |
| Other urinary system disorders | — | — | — | — | — |
| Polyuria | — | — | — | — | — |
| Psoriasis | — | — | — | — | — |
| Sjögren syndrome | — | — | — | — | — |
| Type 1 diabetes mellitus | — | — | — | — | — |
| Ulcerative colitis | — | — | — | — | — |
| Vitiligo | — | — | — | — | — |

**EUR – ADHD diagnosis**

| **Disorder** | **Baseline** | **Year 1** | **Year 2** | **Year 3** | **Year 4** |
| --- | --- | --- | --- | --- | --- |
| Abdominal and pelvic pain | 1.11 (0.99–1.24)  p = 0.076; q = 0.472  n = 4394 (359) | **1.19 (1.07–1.32)**  p = 0.001; q = 0.027  n = 4262 (415) | **1.23 (1.08–1.39)**  p = 0.001; q = 0.011  n = 4145 (292) | — | — |
| Alopecia areata | 1.06 (0.95–1.18)  p = 0.328; q = 0.728  n = 4394 (359) | 0.95 (0.86–1.05)  p = 0.331; q = 0.735  n = 4262 (415) | 1.06 (0.94–1.19)  p = 0.361; q = 0.902  n = 4145 (292) | — | — |
| Ankylosing spondylitis | 0.92 (0.82–1.03)  p = 0.142; q = 0.472  n = 4394 (359) | 0.97 (0.87–1.07)  p = 0.507; q = 0.774  n = 4262 (415) | 1.02 (0.90–1.15)  p = 0.787; q = 0.919  n = 4145 (292) | — | — |
| Behçet syndrome | 1.01 (0.91–1.13)  p = 0.825; q = 0.952  n = 4394 (359) | 1.06 (0.95–1.17)  p = 0.291; q = 0.729  n = 4262 (415) | 1.02 (0.91–1.16)  p = 0.691; q = 0.919  n = 4145 (292) | — | — |
| Crohn disease | 0.92 (0.83–1.03)  p = 0.141; q = 0.472  n = 4394 (359) | 0.92 (0.83–1.02)  p = 0.114; q = 0.474  n = 4262 (415) | 0.96 (0.85–1.08)  p = 0.473; q = 0.919  n = 4145 (292) | — | — |
| Cystitis | 1.06 (0.95–1.19)  p = 0.262; q = 0.654  n = 4394 (359) | 0.97 (0.88–1.07)  p = 0.561; q = 0.774  n = 4262 (415) | 1.01 (0.89–1.14)  p = 0.885; q = 0.919  n = 4145 (292) | — | — |
| Dysuria | 1.02 (0.91–1.13)  p = 0.765; q = 0.952  n = 4394 (359) | 0.97 (0.88–1.08)  p = 0.580; q = 0.774  n = 4262 (415) | 0.97 (0.86–1.10)  p = 0.670; q = 0.919  n = 4145 (292) | — | — |
| Glomerulonephritis | 0.96 (0.86–1.07)  p = 0.449; q = 0.748  n = 4394 (359) | 0.95 (0.86–1.06)  p = 0.369; q = 0.737  n = 4262 (415) | 0.98 (0.87–1.11)  p = 0.794; q = 0.919  n = 4145 (292) | — | — |
| Hematuria | 1.02 (0.91–1.14)  p = 0.742; q = 0.952  n = 4394 (359) | 0.99 (0.89–1.09)  p = 0.802; q = 0.844  n = 4262 (415) | 1.07 (0.95–1.21)  p = 0.266; q = 0.897  n = 4145 (292) | — | — |
| Hypothyroidism | 1.02 (0.92–1.14)  p = 0.672; q = 0.952  n = 4394 (359) | 1.06 (0.96–1.17)  p = 0.260; q = 0.729  n = 4262 (415) | 1.01 (0.90–1.14)  p = 0.889; q = 0.919  n = 4145 (292) | — | — |
| Other urinary system disorders | 1.00 (0.90–1.11)  p = 0.990; q = 0.990  n = 4394 (359) | 0.96 (0.87–1.07)  p = 0.457; q = 0.774  n = 4262 (415) | 1.06 (0.94–1.20)  p = 0.314; q = 0.897  n = 4145 (292) | — | — |
| Polyuria | 0.88 (0.79–0.98)  p = 0.021; q = 0.411  n = 4394 (359) | 0.94 (0.85–1.05)  p = 0.277; q = 0.729  n = 4262 (415) | 0.94 (0.83–1.06)  p = 0.293; q = 0.897  n = 4145 (292) | — | — |
| Psoriasis | 0.91 (0.82–1.02)  p = 0.100; q = 0.472  n = 4394 (359) | 0.89 (0.80–0.99)  p = 0.029; q = 0.293  n = 4262 (415) | **0.81 (0.72–0.91)**  p = 6.22e-4; q = 0.011  n = 4145 (292) | — | — |
| Sjögren syndrome | 1.00 (0.90–1.11)  p = 0.990; q = 0.990  n = 4394 (359) | 0.98 (0.89–1.09)  p = 0.701; q = 0.823  n = 4262 (415) | 1.01 (0.90–1.14)  p = 0.884; q = 0.919  n = 4145 (292) | — | — |
| Type 1 diabetes mellitus | 1.04 (0.94–1.16)  p = 0.441; q = 0.748  n = 4394 (359) | 1.10 (0.99–1.21)  p = 0.075; q = 0.474  n = 4262 (415) | 1.03 (0.91–1.16)  p = 0.660; q = 0.919  n = 4145 (292) | — | — |
| Ulcerative colitis | 1.07 (0.96–1.19)  p = 0.233; q = 0.654  n = 4394 (359) | 1.02 (0.92–1.13)  p = 0.741; q = 0.823  n = 4262 (415) | 0.94 (0.83–1.06)  p = 0.285; q = 0.897  n = 4145 (292) | — | — |
| Vitiligo | 0.95 (0.83–1.08)  p = 0.425; q = 0.748  n = 4394 (359) | 1.00 (0.88–1.12)  p = 0.942; q = 0.942  n = 4262 (415) | 1.01 (0.87–1.16)  p = 0.919; q = 0.919  n = 4145 (292) | — | — |

**EUR – ADHD symptoms**

| **Disorder** | **Baseline** | **Year 1** | **Year 2** | **Year 3** | **Year 4** |
| --- | --- | --- | --- | --- | --- |
| Abdominal and pelvic pain | 1.12 (0.99–1.27)  p = 0.073; q = 0.312  n = 4400 (274) | 1.16 (1.02–1.31)  p = 0.021; q = 0.296  n = 4272 (280) | 1.16 (1.02–1.31)  p = 0.024; q = 0.245  n = 4145 (271) | 1.13 (1.00–1.27)  p = 0.051; q = 0.438  n = 4024 (305) | 1.10 (0.91–1.32)  p = 0.317; q = 0.574  n = 1939 (132) |
| Alopecia areata | 1.01 (0.89–1.14)  p = 0.881; q = 0.976  n = 4400 (274) | 0.96 (0.85–1.08)  p = 0.463; q = 0.865  n = 4272 (280) | 1.02 (0.90–1.16)  p = 0.719; q = 0.846  n = 4145 (271) | 0.96 (0.85–1.08)  p = 0.463; q = 0.876  n = 4024 (305) | 1.21 (1.01–1.45)  p = 0.036; q = 0.574  n = 1939 (132) |
| Ankylosing spondylitis | 1.00 (0.88–1.13)  p = 0.976; q = 0.976  n = 4400 (274) | 1.07 (0.94–1.20)  p = 0.307; q = 0.768  n = 4272 (280) | 0.94 (0.83–1.07)  p = 0.368; q = 0.602  n = 4145 (271) | 1.03 (0.91–1.16)  p = 0.662; q = 0.883  n = 4024 (305) | 0.96 (0.80–1.16)  p = 0.696; q = 0.774  n = 1939 (132) |
| Behçet syndrome | 0.99 (0.88–1.12)  p = 0.874; q = 0.976  n = 4400 (274) | 0.97 (0.86–1.10)  p = 0.637; q = 0.865  n = 4272 (280) | 1.12 (0.99–1.27)  p = 0.069; q = 0.345  n = 4145 (271) | 1.00 (0.89–1.13)  p = 0.935; q = 0.965  n = 4024 (305) | 1.09 (0.91–1.30)  p = 0.345; q = 0.574  n = 1939 (132) |
| Crohn disease | 0.92 (0.81–1.04)  p = 0.168; q = 0.419  n = 4400 (274) | 0.87 (0.77–0.99)  p = 0.030; q = 0.296  n = 4272 (280) | 0.97 (0.86–1.10)  p = 0.643; q = 0.803  n = 4145 (271) | 0.99 (0.88–1.12)  p = 0.898; q = 0.965  n = 4024 (305) | 1.01 (0.85–1.20)  p = 0.918; q = 0.935  n = 1939 (132) |
| Cystitis | 0.99 (0.88–1.12)  p = 0.928; q = 0.976  n = 4400 (274) | 1.08 (0.95–1.21)  p = 0.243; q = 0.768  n = 4272 (280) | 1.06 (0.93–1.20)  p = 0.372; q = 0.602  n = 4145 (271) | 1.03 (0.92–1.16)  p = 0.592; q = 0.883  n = 4024 (305) | 1.10 (0.92–1.32)  p = 0.298; q = 0.574  n = 1939 (132) |
| Dysuria | 1.07 (0.94–1.21)  p = 0.316; q = 0.526  n = 4400 (274) | 0.91 (0.80–1.02)  p = 0.115; q = 0.767  n = 4272 (280) | 1.00 (0.88–1.13)  p = 0.985; q = 0.985  n = 4145 (271) | 0.91 (0.81–1.02)  p = 0.110; q = 0.438  n = 4024 (305) | 0.86 (0.72–1.02)  p = 0.084; q = 0.574  n = 1939 (132) |
| Glomerulonephritis | 0.93 (0.82–1.05)  p = 0.231; q = 0.477  n = 4400 (274) | 1.01 (0.89–1.14)  p = 0.908; q = 0.908  n = 4272 (280) | 1.08 (0.95–1.23)  p = 0.217; q = 0.486  n = 4145 (271) | 1.02 (0.91–1.15)  p = 0.717; q = 0.897  n = 4024 (305) | 1.12 (0.94–1.33)  p = 0.221; q = 0.574  n = 1939 (132) |
| Hematuria | 0.93 (0.82–1.05)  p = 0.262; q = 0.477  n = 4400 (274) | 1.03 (0.91–1.17)  p = 0.606; q = 0.865  n = 4272 (280) | 1.11 (0.98–1.26)  p = 0.094; q = 0.374  n = 4145 (271) | 1.08 (0.96–1.21)  p = 0.219; q = 0.624  n = 4024 (305) | 1.06 (0.89–1.27)  p = 0.492; q = 0.656  n = 1939 (132) |
| Hypothyroidism | 1.11 (0.99–1.26)  p = 0.082; q = 0.312  n = 4400 (274) | 1.01 (0.90–1.14)  p = 0.857; q = 0.902  n = 4272 (280) | 1.09 (0.96–1.23)  p = 0.185; q = 0.486  n = 4145 (271) | 1.11 (0.99–1.24)  p = 0.087; q = 0.438  n = 4024 (305) | 1.13 (0.95–1.35)  p = 0.155; q = 0.574  n = 1939 (132) |
| Other urinary system disorders | 0.91 (0.81–1.03)  p = 0.154; q = 0.419  n = 4400 (274) | 1.02 (0.90–1.15)  p = 0.796; q = 0.902  n = 4272 (280) | 1.05 (0.92–1.19)  p = 0.462; q = 0.617  n = 4145 (271) | 0.96 (0.85–1.08)  p = 0.482; q = 0.876  n = 4024 (305) | 0.99 (0.83–1.19)  p = 0.935; q = 0.935  n = 1939 (132) |
| Polyuria | **0.80 (0.70–0.90)**  p = 2.37e-4; q = 0.005  n = 4400 (274) | 0.92 (0.81–1.04)  p = 0.171; q = 0.768  n = 4272 (280) | 0.92 (0.82–1.05)  p = 0.209; q = 0.486  n = 4145 (271) | 0.90 (0.80–1.01)  p = 0.082; q = 0.438  n = 4024 (305) | 0.93 (0.78–1.11)  p = 0.421; q = 0.601  n = 1939 (132) |
| Psoriasis | **0.84 (0.74–0.94)**  p = 0.003; q = 0.034  n = 4400 (274) | 0.93 (0.82–1.05)  p = 0.248; q = 0.768  n = 4272 (280) | 0.92 (0.81–1.05)  p = 0.219; q = 0.486  n = 4145 (271) | 0.91 (0.81–1.03)  p = 0.132; q = 0.438  n = 4024 (305) | 0.89 (0.75–1.06)  p = 0.206; q = 0.574  n = 1939 (132) |
| Sjögren syndrome | 0.98 (0.87–1.11)  p = 0.802; q = 0.976  n = 4400 (274) | 1.07 (0.94–1.20)  p = 0.299; q = 0.768  n = 4272 (280) | 1.01 (0.89–1.14)  p = 0.916; q = 0.985  n = 4145 (271) | 1.10 (0.98–1.24)  p = 0.111; q = 0.438  n = 4024 (305) | 0.91 (0.76–1.09)  p = 0.316; q = 0.574  n = 1939 (132) |
| Type 1 diabetes mellitus | 1.11 (0.98–1.25)  p = 0.094; q = 0.312  n = 4400 (274) | 1.01 (0.90–1.14)  p = 0.851; q = 0.902  n = 4272 (280) | 1.07 (0.95–1.21)  p = 0.272; q = 0.543  n = 4145 (271) | 1.07 (0.95–1.20)  p = 0.281; q = 0.701  n = 4024 (305) | 1.11 (0.93–1.33)  p = 0.248; q = 0.574  n = 1939 (132) |
| Ulcerative colitis | 1.02 (0.90–1.15)  p = 0.773; q = 0.976  n = 4400 (274) | 0.98 (0.87–1.11)  p = 0.783; q = 0.902  n = 4272 (280) | 1.12 (0.99–1.27)  p = 0.068; q = 0.345  n = 4145 (271) | 1.00 (0.89–1.13)  p = 0.965; q = 0.965  n = 4024 (305) | 1.08 (0.91–1.29)  p = 0.373; q = 0.574  n = 1939 (132) |
| Vitiligo | 0.92 (0.79–1.06)  p = 0.258; q = 0.477  n = 4400 (274) | 1.03 (0.89–1.20)  p = 0.649; q = 0.865  n = 4272 (280) | 1.07 (0.92–1.24)  p = 0.391; q = 0.602  n = 4145 (271) | 0.99 (0.86–1.14)  p = 0.920; q = 0.965  n = 4024 (305) | 1.15 (0.93–1.42)  p = 0.204; q = 0.574  n = 1939 (132) |

**EUR – ASD (CBCL)**

| **Disorder** | **Baseline** | **Year 1** | **Year 2** | **Year 3** | **Year 4** |
| --- | --- | --- | --- | --- | --- |
| Abdominal and pelvic pain | **1.49 (1.26–1.76)**  p = 3.78e-6; q = 7.56e-5  n = 4435 (149) | 1.03 (0.88–1.21)  p = 0.686; q = 0.895  n = 4304 (171) | **1.38 (1.16–1.65)**  p = 2.45e-4; q = 0.005  n = 4194 (138) | 1.26 (1.06–1.50)  p = 0.008; q = 0.158  n = 3959 (144) | **1.52 (1.19–1.95)**  p = 9.44e-4; q = 0.019  n = 1920 (71) |
| Alopecia areata | 0.90 (0.76–1.06)  p = 0.218; q = 0.435  n = 4435 (149) | 0.96 (0.82–1.12)  p = 0.574; q = 0.895  n = 4304 (171) | 0.95 (0.80–1.13)  p = 0.552; q = 0.912  n = 4194 (138) | 1.00 (0.85–1.18)  p = 0.986; q = 0.986  n = 3959 (144) | 1.20 (0.94–1.52)  p = 0.143; q = 0.626  n = 1920 (71) |
| Ankylosing spondylitis | 1.02 (0.87–1.21)  p = 0.794; q = 0.882  n = 4435 (149) | 0.86 (0.74–1.01)  p = 0.064; q = 0.518  n = 4304 (171) | 1.03 (0.87–1.23)  p = 0.705; q = 0.912  n = 4194 (138) | 1.01 (0.85–1.19)  p = 0.919; q = 0.968  n = 3959 (144) | 1.00 (0.78–1.28)  p = 0.997; q = 0.997  n = 1920 (71) |
| Behçet syndrome | 0.87 (0.74–1.03)  p = 0.106; q = 0.423  n = 4435 (149) | 1.01 (0.87–1.18)  p = 0.895; q = 0.895  n = 4304 (171) | 0.98 (0.83–1.16)  p = 0.838; q = 0.932  n = 4194 (138) | 0.96 (0.81–1.13)  p = 0.618; q = 0.877  n = 3959 (144) | 1.01 (0.80–1.28)  p = 0.912; q = 0.997  n = 1920 (71) |
| Crohn disease | 0.89 (0.75–1.05)  p = 0.157; q = 0.435  n = 4435 (149) | 0.88 (0.76–1.03)  p = 0.104; q = 0.518  n = 4304 (171) | 0.85 (0.72–1.01)  p = 0.063; q = 0.421  n = 4194 (138) | 0.95 (0.80–1.12)  p = 0.510; q = 0.877  n = 3959 (144) | 1.08 (0.86–1.37)  p = 0.499; q = 0.962  n = 1920 (71) |
| Cystitis | 1.01 (0.86–1.19)  p = 0.908; q = 0.908  n = 4435 (149) | 1.02 (0.87–1.19)  p = 0.801; q = 0.895  n = 4304 (171) | 0.98 (0.82–1.16)  p = 0.774; q = 0.912  n = 4194 (138) | 1.15 (0.97–1.35)  p = 0.113; q = 0.751  n = 3959 (144) | 1.07 (0.84–1.36)  p = 0.587; q = 0.962  n = 1920 (71) |
| Dysuria | 1.01 (0.86–1.20)  p = 0.871; q = 0.908  n = 4435 (149) | 1.25 (1.07–1.46)  p = 0.005; q = 0.100  n = 4304 (171) | 1.03 (0.86–1.22)  p = 0.756; q = 0.912  n = 4194 (138) | 0.94 (0.79–1.11)  p = 0.465; q = 0.877  n = 3959 (144) | 0.94 (0.74–1.20)  p = 0.624; q = 0.962  n = 1920 (71) |
| Glomerulonephritis | 1.10 (0.93–1.30)  p = 0.257; q = 0.454  n = 4435 (149) | 1.06 (0.91–1.24)  p = 0.439; q = 0.895  n = 4304 (171) | 1.13 (0.96–1.35)  p = 0.149; q = 0.426  n = 4194 (138) | 1.04 (0.88–1.23)  p = 0.669; q = 0.877  n = 3959 (144) | 1.05 (0.83–1.33)  p = 0.687; q = 0.962  n = 1920 (71) |
| Hematuria | 1.09 (0.92–1.28)  p = 0.318; q = 0.454  n = 4435 (149) | 1.03 (0.88–1.20)  p = 0.721; q = 0.895  n = 4304 (171) | **1.32 (1.11–1.57)**  p = 0.001; q = 0.015  n = 4194 (138) | 1.10 (0.93–1.30)  p = 0.280; q = 0.877  n = 3959 (144) | 1.21 (0.95–1.53)  p = 0.126; q = 0.626  n = 1920 (71) |
| Hypothyroidism | 1.15 (0.98–1.36)  p = 0.094; q = 0.423  n = 4435 (149) | 0.99 (0.85–1.15)  p = 0.888; q = 0.895  n = 4304 (171) | 1.06 (0.89–1.25)  p = 0.535; q = 0.912  n = 4194 (138) | 1.07 (0.91–1.26)  p = 0.424; q = 0.877  n = 3959 (144) | 1.21 (0.96–1.52)  p = 0.113; q = 0.626  n = 1920 (71) |
| Other urinary system disorders | 1.19 (1.01–1.40)  p = 0.039; q = 0.362  n = 4435 (149) | 1.05 (0.90–1.23)  p = 0.549; q = 0.895  n = 4304 (171) | 1.05 (0.88–1.25)  p = 0.605; q = 0.912  n = 4194 (138) | 1.06 (0.89–1.25)  p = 0.531; q = 0.877  n = 3959 (144) | 1.11 (0.87–1.41)  p = 0.399; q = 0.962  n = 1920 (71) |
| Polyuria | 1.08 (0.91–1.27)  p = 0.383; q = 0.510  n = 4435 (149) | 1.06 (0.91–1.24)  p = 0.444; q = 0.895  n = 4304 (171) | 0.88 (0.74–1.04)  p = 0.131; q = 0.426  n = 4194 (138) | 0.95 (0.80–1.12)  p = 0.515; q = 0.877  n = 3959 (144) | 1.01 (0.80–1.29)  p = 0.907; q = 0.997  n = 1920 (71) |
| Psoriasis | 0.85 (0.73–1.00)  p = 0.054; q = 0.362  n = 4435 (149) | 0.97 (0.83–1.14)  p = 0.739; q = 0.895  n = 4304 (171) | 0.88 (0.74–1.04)  p = 0.129; q = 0.426  n = 4194 (138) | 0.84 (0.71–0.99)  p = 0.037; q = 0.369  n = 3959 (144) | 1.08 (0.84–1.38)  p = 0.566; q = 0.962  n = 1920 (71) |
| Sjögren syndrome | 0.90 (0.76–1.06)  p = 0.193; q = 0.435  n = 4435 (149) | 0.97 (0.83–1.13)  p = 0.694; q = 0.895  n = 4304 (171) | 1.00 (0.84–1.19)  p = 0.999; q = 0.999  n = 4194 (138) | 1.11 (0.94–1.31)  p = 0.225; q = 0.877  n = 3959 (144) | 1.19 (0.94–1.52)  p = 0.157; q = 0.626  n = 1920 (71) |
| Type 1 diabetes mellitus | 1.13 (0.96–1.33)  p = 0.144; q = 0.435  n = 4435 (149) | 1.07 (0.92–1.25)  p = 0.371; q = 0.895  n = 4304 (171) | 1.01 (0.85–1.20)  p = 0.895; q = 0.942  n = 4194 (138) | 0.99 (0.84–1.17)  p = 0.901; q = 0.968  n = 3959 (144) | 1.05 (0.83–1.34)  p = 0.675; q = 0.962  n = 1920 (71) |
| Ulcerative colitis | 1.09 (0.92–1.29)  p = 0.303; q = 0.454  n = 4435 (149) | 1.04 (0.89–1.21)  p = 0.619; q = 0.895  n = 4304 (171) | 1.04 (0.88–1.24)  p = 0.626; q = 0.912  n = 4194 (138) | 0.89 (0.75–1.05)  p = 0.168; q = 0.840  n = 3959 (144) | 1.03 (0.81–1.31)  p = 0.798; q = 0.997  n = 1920 (71) |
| Vitiligo | 0.96 (0.79–1.17)  p = 0.676; q = 0.845  n = 4435 (149) | 0.94 (0.78–1.13)  p = 0.486; q = 0.895  n = 4304 (171) | 1.05 (0.86–1.29)  p = 0.637; q = 0.912  n = 4194 (138) | 0.96 (0.78–1.17)  p = 0.654; q = 0.877  n = 3959 (144) | 0.85 (0.64–1.14)  p = 0.279; q = 0.911  n = 1920 (71) |

**EUR – ASD (screener)**

| **Disorder** | **Baseline** | **Year 1** | **Year 2** | **Year 3** | **Year 4** |
| --- | --- | --- | --- | --- | --- |
| Abdominal and pelvic pain | 1.09 (0.86–1.38)  p = 0.481; q = 0.871  n = 4422 (76) | 1.04 (0.82–1.33)  p = 0.725; q = 0.906  n = 4422 (76) | 1.09 (0.85–1.40)  p = 0.506; q = 0.824  n = 4422 (76) | 1.03 (0.80–1.34)  p = 0.806; q = 0.932  n = 4422 (76) | 0.98 (0.66–1.46)  p = 0.924; q = 0.992  n = 4422 (76) |
| Alopecia areata | 1.11 (0.88–1.39)  p = 0.394; q = 0.871  n = 4422 (76) | 1.12 (0.88–1.42)  p = 0.367; q = 0.703  n = 4422 (76) | 1.07 (0.84–1.38)  p = 0.571; q = 0.824  n = 4422 (76) | 1.13 (0.88–1.46)  p = 0.339; q = 0.746  n = 4422 (76) | 1.47 (1.00–2.18)  p = 0.051; q = 0.514  n = 4422 (76) |
| Ankylosing spondylitis | 0.88 (0.70–1.12)  p = 0.299; q = 0.871  n = 4422 (76) | 0.86 (0.67–1.10)  p = 0.230; q = 0.703  n = 4422 (76) | 0.86 (0.67–1.10)  p = 0.227; q = 0.648  n = 4422 (76) | 0.82 (0.63–1.06)  p = 0.125; q = 0.627  n = 4422 (76) | 0.87 (0.58–1.30)  p = 0.484; q = 0.847  n = 4422 (76) |
| Behçet syndrome | 0.91 (0.73–1.15)  p = 0.441; q = 0.871  n = 4422 (76) | 0.91 (0.72–1.16)  p = 0.447; q = 0.703  n = 4422 (76) | 0.95 (0.74–1.21)  p = 0.658; q = 0.824  n = 4422 (76) | 0.93 (0.72–1.19)  p = 0.548; q = 0.746  n = 4422 (76) | 0.97 (0.66–1.43)  p = 0.893; q = 0.992  n = 4422 (76) |
| Crohn disease | 0.82 (0.65–1.02)  p = 0.080; q = 0.530  n = 4422 (76) | 0.82 (0.65–1.04)  p = 0.104; q = 0.490  n = 4422 (76) | 0.84 (0.66–1.07)  p = 0.161; q = 0.648  n = 4422 (76) | 0.81 (0.63–1.05)  p = 0.109; q = 0.627  n = 4422 (76) | 0.77 (0.53–1.12)  p = 0.175; q = 0.650  n = 4422 (76) |
| Cystitis | 0.96 (0.77–1.21)  p = 0.740; q = 0.871  n = 4422 (76) | 0.91 (0.72–1.16)  p = 0.457; q = 0.703  n = 4422 (76) | 0.95 (0.74–1.21)  p = 0.657; q = 0.824  n = 4422 (76) | 0.99 (0.77–1.27)  p = 0.910; q = 0.958  n = 4422 (76) | 0.83 (0.56–1.23)  p = 0.353; q = 0.784  n = 4422 (76) |
| Dysuria | 1.02 (0.81–1.29)  p = 0.837; q = 0.882  n = 4422 (76) | 1.00 (0.79–1.27)  p = 0.987; q = 0.987  n = 4422 (76) | 0.97 (0.75–1.24)  p = 0.783; q = 0.870  n = 4422 (76) | 0.93 (0.72–1.20)  p = 0.559; q = 0.746  n = 4422 (76) | 1.03 (0.70–1.53)  p = 0.863; q = 0.992  n = 4422 (76) |
| Glomerulonephritis | 1.01 (0.80–1.28)  p = 0.918; q = 0.918  n = 4422 (76) | 1.03 (0.81–1.31)  p = 0.819; q = 0.910  n = 4422 (76) | 1.06 (0.82–1.36)  p = 0.660; q = 0.824  n = 4422 (76) | 1.09 (0.85–1.41)  p = 0.487; q = 0.746  n = 4422 (76) | 0.95 (0.65–1.39)  p = 0.785; q = 0.992  n = 4422 (76) |
| Hematuria | 0.96 (0.76–1.20)  p = 0.704; q = 0.871  n = 4422 (76) | 0.92 (0.73–1.17)  p = 0.520; q = 0.742  n = 4422 (76) | 1.00 (0.78–1.29)  p = 0.978; q = 0.978  n = 4422 (76) | 0.97 (0.75–1.26)  p = 0.839; q = 0.932  n = 4422 (76) | 1.00 (0.69–1.46)  p = 0.992; q = 0.992  n = 4422 (76) |
| Hypothyroidism | 1.06 (0.84–1.33)  p = 0.641; q = 0.871  n = 4422 (76) | 1.03 (0.81–1.31)  p = 0.803; q = 0.910  n = 4422 (76) | 1.06 (0.83–1.36)  p = 0.629; q = 0.824  n = 4422 (76) | 1.00 (0.78–1.29)  p = 0.993; q = 0.993  n = 4422 (76) | 1.05 (0.72–1.54)  p = 0.797; q = 0.992  n = 4422 (76) |
| Other urinary system disorders | 1.09 (0.87–1.38)  p = 0.452; q = 0.871  n = 4422 (76) | 1.12 (0.88–1.42)  p = 0.363; q = 0.703  n = 4422 (76) | 1.04 (0.81–1.33)  p = 0.782; q = 0.870  n = 4422 (76) | 1.04 (0.80–1.34)  p = 0.787; q = 0.932  n = 4422 (76) | 1.14 (0.77–1.69)  p = 0.508; q = 0.847  n = 4422 (76) |
| Polyuria | 1.17 (0.93–1.47)  p = 0.186; q = 0.746  n = 4422 (76) | 1.22 (0.95–1.55)  p = 0.115; q = 0.490  n = 4422 (76) | 1.17 (0.91–1.50)  p = 0.221; q = 0.648  n = 4422 (76) | 1.11 (0.86–1.43)  p = 0.431; q = 0.746  n = 4422 (76) | 1.19 (0.80–1.76)  p = 0.393; q = 0.785  n = 4422 (76) |
| Psoriasis | 1.30 (1.02–1.67)  p = 0.035; q = 0.530  n = 4422 (76) | 1.29 (0.99–1.66)  p = 0.055; q = 0.490  n = 4422 (76) | 1.25 (0.96–1.62)  p = 0.105; q = 0.648  n = 4422 (76) | 1.28 (0.97–1.68)  p = 0.080; q = 0.627  n = 4422 (76) | 1.29 (0.86–1.94)  p = 0.215; q = 0.650  n = 4422 (76) |
| Sjögren syndrome | 0.95 (0.75–1.20)  p = 0.663; q = 0.871  n = 4422 (76) | 0.91 (0.72–1.16)  p = 0.449; q = 0.703  n = 4422 (76) | 0.91 (0.71–1.16)  p = 0.441; q = 0.824  n = 4422 (76) | 0.87 (0.68–1.13)  p = 0.297; q = 0.746  n = 4422 (76) | 0.98 (0.66–1.44)  p = 0.901; q = 0.992  n = 4422 (76) |
| Type 1 diabetes mellitus | 0.97 (0.77–1.22)  p = 0.810; q = 0.882  n = 4422 (76) | 0.93 (0.73–1.18)  p = 0.557; q = 0.742  n = 4422 (76) | 0.91 (0.71–1.16)  p = 0.435; q = 0.824  n = 4422 (76) | 0.89 (0.69–1.14)  p = 0.357; q = 0.746  n = 4422 (76) | 0.80 (0.54–1.20)  p = 0.280; q = 0.699  n = 4422 (76) |
| Ulcerative colitis | 1.19 (0.94–1.49)  p = 0.140; q = 0.700  n = 4422 (76) | 1.14 (0.90–1.45)  p = 0.268; q = 0.703  n = 4422 (76) | 1.12 (0.88–1.44)  p = 0.355; q = 0.824  n = 4422 (76) | 1.11 (0.86–1.44)  p = 0.409; q = 0.746  n = 4422 (76) | 1.28 (0.86–1.90)  p = 0.226; q = 0.650  n = 4422 (76) |
| Vitiligo | 1.08 (0.82–1.41)  p = 0.587; q = 0.871  n = 4422 (76) | 1.12 (0.85–1.47)  p = 0.439; q = 0.703  n = 4422 (76) | 1.22 (0.91–1.62)  p = 0.180; q = 0.648  n = 4422 (76) | 1.23 (0.92–1.65)  p = 0.168; q = 0.673  n = 4422 (76) | 1.72 (1.09–2.74)  p = 0.021; q = 0.415  n = 4422 (76) |

**SAS – ADHD diagnosis**

| **Disorder** | **Baseline** | **Year 1** | **Year 2** | **Year 3** | **Year 4** |
| --- | --- | --- | --- | --- | --- |
| Abdominal and pelvic pain | — | — | — | — | — |
| Alopecia areata | — | — | — | — | — |
| Ankylosing spondylitis | — | — | — | — | — |
| Behçet syndrome | — | — | — | — | — |
| Crohn disease | — | — | — | — | — |
| Cystitis | — | — | — | — | — |
| Dysuria | — | — | — | — | — |
| Glomerulonephritis | — | — | — | — | — |
| Hematuria | — | — | — | — | — |
| Hypothyroidism | — | — | — | — | — |
| Other urinary system disorders | — | — | — | — | — |
| Polyuria | — | — | — | — | — |
| Psoriasis | — | — | — | — | — |
| Sjögren syndrome | — | — | — | — | — |
| Type 1 diabetes mellitus | — | — | — | — | — |
| Ulcerative colitis | — | — | — | — | — |
| Vitiligo | — | — | — | — | — |

**SAS – ADHD symptoms**

| **Disorder** | **Baseline** | **Year 1** | **Year 2** | **Year 3** | **Year 4** |
| --- | --- | --- | --- | --- | --- |
| Abdominal and pelvic pain | — | — | — | — | — |
| Alopecia areata | — | — | — | — | — |
| Ankylosing spondylitis | — | — | — | — | — |
| Behçet syndrome | — | — | — | — | — |
| Crohn disease | — | — | — | — | — |
| Cystitis | — | — | — | — | — |
| Dysuria | — | — | — | — | — |
| Glomerulonephritis | — | — | — | — | — |
| Hematuria | — | — | — | — | — |
| Hypothyroidism | — | — | — | — | — |
| Other urinary system disorders | — | — | — | — | — |
| Polyuria | — | — | — | — | — |
| Psoriasis | — | — | — | — | — |
| Sjögren syndrome | — | — | — | — | — |
| Type 1 diabetes mellitus | — | — | — | — | — |
| Ulcerative colitis | — | — | — | — | — |
| Vitiligo | — | — | — | — | — |

**SAS – ASD (CBCL)**

| **Disorder** | **Baseline** | **Year 1** | **Year 2** | **Year 3** | **Year 4** |
| --- | --- | --- | --- | --- | --- |
| Abdominal and pelvic pain | — | — | — | — | — |
| Alopecia areata | — | — | — | — | — |
| Ankylosing spondylitis | — | — | — | — | — |
| Behçet syndrome | — | — | — | — | — |
| Crohn disease | — | — | — | — | — |
| Cystitis | — | — | — | — | — |
| Dysuria | — | — | — | — | — |
| Glomerulonephritis | — | — | — | — | — |
| Hematuria | — | — | — | — | — |
| Hypothyroidism | — | — | — | — | — |
| Other urinary system disorders | — | — | — | — | — |
| Polyuria | — | — | — | — | — |
| Psoriasis | — | — | — | — | — |
| Sjögren syndrome | — | — | — | — | — |
| Type 1 diabetes mellitus | — | — | — | — | — |
| Ulcerative colitis | — | — | — | — | — |
| Vitiligo | — | — | — | — | — |

**SAS – ASD (screener)**

| **Disorder** | **Baseline** | **Year 1** | **Year 2** | **Year 3** | **Year 4** |
| --- | --- | --- | --- | --- | --- |
| Abdominal and pelvic pain | — | — | — | — | — |
| Alopecia areata | — | — | — | — | — |
| Ankylosing spondylitis | — | — | — | — | — |
| Behçet syndrome | — | — | — | — | — |
| Crohn disease | — | — | — | — | — |
| Cystitis | — | — | — | — | — |
| Dysuria | — | — | — | — | — |
| Glomerulonephritis | — | — | — | — | — |
| Hematuria | — | — | — | — | — |
| Hypothyroidism | — | — | — | — | — |
| Other urinary system disorders | — | — | — | — | — |
| Polyuria | — | — | — | — | — |
| Psoriasis | — | — | — | — | — |
| Sjögren syndrome | — | — | — | — | — |
| Type 1 diabetes mellitus | — | — | — | — | — |
| Ulcerative colitis | — | — | — | — | — |
| Vitiligo | — | — | — | — | — |

FDR corrected jointly across all 20 disorders within each timepoint × ancestry × outcome stratum. PRS standardized to mean = 0, SD = 1 within ancestry. Covariates: age, sex assigned at birth, first 5 PC-AiR principal components.

**Table S8.** Associations between polygenic scores for Addison's disease, dermatitis herpetiformis, and urethritis and neurodevelopmental outcomes in the ABCD Study.

Addison’s disease, dermatitis herpetiformis, and urethritis: European-ancestry GWAS or a single transancestral meta-analyzed summary statistics available (calculated in PRScs with European ancestry LD panels), the same set of scores applied to all five ancestries. Effect sizes in non-European participants may be attenuated. Same format as Table S7.

**ADHD diagnosis**

| **Disorder / Ancestry** | **Baseline** | **Year 1** | **Year 2** | **Year 3** | **Year 4** |
| --- | --- | --- | --- | --- | --- |
| **Addison’s disease** |  |  |  |  |  |
| *– AFR* | 1.10 (0.89–1.35)  p = 0.382; q = 0.899  n = 1383 (116) | 1.20 (0.97–1.47)  p = 0.095; q = 0.551  n = 1229 (114) | 1.19 (0.88–1.60)  p = 0.249; q = 0.932  n = 1184 (51) | — | — |
| *– AMR* | 0.99 (0.81–1.23)  p = 0.960; q = 0.982  n = 1708 (96) | 0.96 (0.78–1.17)  p = 0.655; q = 0.727  n = 1564 (110) | 0.97 (0.76–1.24)  p = 0.823; q = 0.893  n = 1513 (71) | — | — |
| *– EAS* | — | 0.77 (0.27–2.21)  p = 0.625; q = 0.905  n = 138 (6) | — | — | — |
| *– EUR* | 1.01 (0.91–1.13)  p = 0.857; q = 0.952  n = 4394 (359) | 1.02 (0.93–1.14)  p = 0.639; q = 0.799  n = 4262 (415) | 1.03 (0.92–1.16)  p = 0.592; q = 0.919  n = 4145 (292) | — | — |
| *– SAS* | — | — | — | — | — |
| **Dermatitis herpetiformis** |  |  |  |  |  |
| *– AFR* | 0.93 (0.74–1.15)  p = 0.492; q = 0.899  n = 1383 (116) | 0.84 (0.68–1.03)  p = 0.097; q = 0.551  n = 1229 (114) | 0.91 (0.68–1.23)  p = 0.542; q = 0.932  n = 1184 (51) | — | — |
| *– AMR* | 0.94 (0.77–1.15)  p = 0.556; q = 0.926  n = 1708 (96) | 0.93 (0.77–1.12)  p = 0.458; q = 0.727  n = 1564 (110) | 0.95 (0.76–1.19)  p = 0.676; q = 0.845  n = 1513 (71) | — | — |
| *– EAS* | — | 0.94 (0.27–3.20)  p = 0.918; q = 0.918  n = 138 (6) | — | — | — |
| *– EUR* | 0.89 (0.80–1.00)  p = 0.042; q = 0.416  n = 4394 (359) | 0.92 (0.83–1.02)  p = 0.118; q = 0.474  n = 4262 (415) | 0.92 (0.82–1.03)  p = 0.161; q = 0.897  n = 4145 (292) | — | — |
| *– SAS* | — | — | — | — | — |
| **Urethritis** |  |  |  |  |  |
| *– AFR* | 1.05 (0.85–1.29)  p = 0.669; q = 0.899  n = 1383 (116) | 1.16 (0.94–1.43)  p = 0.157; q = 0.665  n = 1229 (114) | 1.09 (0.81–1.46)  p = 0.583; q = 0.932  n = 1184 (51) | — | — |
| *– AMR* | 1.12 (0.91–1.38)  p = 0.269; q = 0.896  n = 1708 (96) | 1.14 (0.94–1.38)  p = 0.196; q = 0.517  n = 1564 (110) | 1.07 (0.84–1.35)  p = 0.585; q = 0.845  n = 1513 (71) | — | — |
| *– EAS* | — | 0.87 (0.28–2.68)  p = 0.806; q = 0.905  n = 138 (6) | — | — | — |
| *– EUR* | 0.98 (0.88–1.09)  p = 0.732; q = 0.952  n = 4394 (359) | 1.04 (0.94–1.15)  p = 0.493; q = 0.774  n = 4262 (415) | 0.98 (0.87–1.11)  p = 0.747; q = 0.919  n = 4145 (292) | — | — |
| *– SAS* | — | — | — | — | — |

**ADHD symptoms**

| **Disorder / Ancestry** | **Baseline** | **Year 1** | **Year 2** | **Year 3** | **Year 4** |
| --- | --- | --- | --- | --- | --- |
| **Addison’s disease** |  |  |  |  |  |
| *– AFR* | 1.07 (0.88–1.29)  p = 0.498; q = 0.937  n = 1386 (132) | 0.89 (0.70–1.13)  p = 0.345; q = 0.969  n = 1230 (84) | 1.02 (0.79–1.30)  p = 0.890; q = 0.928  n = 1185 (76) | 1.04 (0.79–1.37)  p = 0.780; q = 0.995  n = 1069 (64) | 0.98 (0.61–1.56)  p = 0.918; q = 0.976  n = 417 (25) |
| *– AMR* | 0.90 (0.73–1.10)  p = 0.289; q = 0.660  n = 1711 (107) | 0.88 (0.70–1.10)  p = 0.250; q = 0.499  n = 1569 (92) | 0.94 (0.75–1.16)  p = 0.551; q = 0.861  n = 1515 (95) | 0.81 (0.65–1.01)  p = 0.065; q = 0.327  n = 1512 (94) | 0.64 (0.44–0.95)  p = 0.027; q = 0.269  n = 723 (29) |
| *– EAS* | 1.22 (0.40–3.75)  p = 0.725; q = 0.835  n = 145 (5) | 1.68 (0.62–4.56)  p = 0.312; q = 0.757  n = 138 (7) | — | — | — |
| *– EUR* | 1.03 (0.91–1.17)  p = 0.610; q = 0.889  n = 4400 (274) | 1.04 (0.92–1.18)  p = 0.490; q = 0.865  n = 4272 (280) | 1.05 (0.93–1.19)  p = 0.423; q = 0.604  n = 4145 (271) | 1.03 (0.92–1.16)  p = 0.579; q = 0.883  n = 4024 (305) | 1.04 (0.88–1.24)  p = 0.640; q = 0.753  n = 1939 (132) |
| *– SAS* | — | — | — | — | — |
| **Dermatitis herpetiformis** |  |  |  |  |  |
| *– AFR* | 0.95 (0.78–1.16)  p = 0.632; q = 0.937  n = 1386 (132) | 0.99 (0.76–1.28)  p = 0.936; q = 0.969  n = 1230 (84) | 0.88 (0.69–1.11)  p = 0.279; q = 0.928  n = 1185 (76) | 1.00 (0.74–1.35)  p = 0.995; q = 0.995  n = 1069 (64) | 1.00 (0.61–1.64)  p = 0.990; q = 0.990  n = 417 (25) |
| *– AMR* | 1.16 (0.94–1.42)  p = 0.165; q = 0.549  n = 1711 (107) | 0.86 (0.70–1.06)  p = 0.154; q = 0.493  n = 1569 (92) | 0.96 (0.78–1.18)  p = 0.689; q = 0.861  n = 1515 (95) | 0.87 (0.72–1.06)  p = 0.180; q = 0.601  n = 1512 (94) | 1.16 (0.78–1.73)  p = 0.452; q = 0.755  n = 723 (29) |
| *– EAS* | 0.33 (0.12–0.89)  p = 0.028; q = 0.298  n = 145 (5) | 1.16 (0.43–3.12)  p = 0.772; q = 0.937  n = 138 (7) | — | — | — |
| *– EUR* | 0.86 (0.76–0.97)  p = 0.015; q = 0.102  n = 4400 (274) | 1.04 (0.92–1.17)  p = 0.564; q = 0.865  n = 4272 (280) | 0.85 (0.76–0.96)  p = 0.011; q = 0.220  n = 4145 (271) | 0.96 (0.85–1.08)  p = 0.469; q = 0.876  n = 4024 (305) | 0.90 (0.76–1.07)  p = 0.234; q = 0.574  n = 1939 (132) |
| *– SAS* | — | — | — | — | — |
| **Urethritis** |  |  |  |  |  |
| *– AFR* | 1.26 (1.04–1.53)  p = 0.018; q = 0.308  n = 1386 (132) | 0.95 (0.75–1.21)  p = 0.688; q = 0.969  n = 1230 (84) | 1.08 (0.85–1.39)  p = 0.522; q = 0.928  n = 1185 (76) | 1.24 (0.93–1.65)  p = 0.138; q = 0.479  n = 1069 (64) | 1.24 (0.79–1.94)  p = 0.342; q = 0.791  n = 417 (25) |
| *– AMR* | 1.09 (0.89–1.34)  p = 0.380; q = 0.660  n = 1711 (107) | 1.06 (0.85–1.31)  p = 0.627; q = 0.627  n = 1569 (92) | 0.94 (0.76–1.16)  p = 0.568; q = 0.861  n = 1515 (95) | 1.03 (0.84–1.28)  p = 0.760; q = 0.939  n = 1512 (94) | 0.86 (0.59–1.27)  p = 0.453; q = 0.755  n = 723 (29) |
| *– EAS* | 1.96 (0.59–6.52)  p = 0.275; q = 0.596  n = 145 (5) | 1.84 (0.66–5.14)  p = 0.244; q = 0.690  n = 138 (7) | — | — | — |
| *– EUR* | 1.03 (0.91–1.17)  p = 0.622; q = 0.889  n = 4400 (274) | 1.04 (0.92–1.17)  p = 0.570; q = 0.865  n = 4272 (280) | 1.00 (0.89–1.13)  p = 0.969; q = 0.985  n = 4145 (271) | 1.03 (0.92–1.16)  p = 0.632; q = 0.883  n = 4024 (305) | 0.96 (0.80–1.14)  p = 0.621; q = 0.753  n = 1939 (132) |
| *– SAS* | — | — | — | — | — |

**ASD (CBCL)**

| **Disorder / Ancestry** | **Baseline** | **Year 1** | **Year 2** | **Year 3** | **Year 4** |
| --- | --- | --- | --- | --- | --- |
| **Addison’s disease** |  |  |  |  |  |
| *– AFR* | 1.03 (0.80–1.33)  p = 0.832; q = 0.934  n = 1399 (76) | 1.52 (1.08–2.15)  p = 0.016; q = 0.278  n = 1242 (42) | 1.10 (0.78–1.54)  p = 0.580; q = 0.897  n = 1206 (41) | 1.02 (0.72–1.45)  p = 0.916; q = 0.942  n = 1042 (39) | 1.37 (0.78–2.42)  p = 0.279; q = 0.758  n = 411 (18) |
| *– AMR* | 1.18 (0.89–1.55)  p = 0.251; q = 0.418  n = 1738 (56) | 1.06 (0.78–1.45)  p = 0.708; q = 0.943  n = 1592 (46) | 0.86 (0.65–1.14)  p = 0.293; q = 0.543  n = 1540 (57) | 0.76 (0.57–1.01)  p = 0.060; q = 0.507  n = 1475 (55) | 0.89 (0.58–1.36)  p = 0.593; q = 0.848  n = 701 (24) |
| *– EAS* | — | 3.45 (1.03–11.52)  p = 0.044; q = 0.684  n = 138 (5) | — | — | — |
| *– EUR* | 1.02 (0.87–1.21)  p = 0.776; q = 0.882  n = 4435 (149) | 0.99 (0.85–1.15)  p = 0.874; q = 0.895  n = 4304 (171) | 1.02 (0.87–1.21)  p = 0.775; q = 0.912  n = 4194 (138) | 1.01 (0.86–1.19)  p = 0.906; q = 0.968  n = 3959 (144) | 0.96 (0.76–1.21)  p = 0.721; q = 0.962  n = 1920 (71) |
| *– SAS* | — | — | — | — | — |
| **Dermatitis herpetiformis** |  |  |  |  |  |
| *– AFR* | 1.03 (0.78–1.37)  p = 0.823; q = 0.934  n = 1399 (76) | 1.12 (0.75–1.67)  p = 0.589; q = 0.796  n = 1242 (42) | 1.13 (0.77–1.66)  p = 0.534; q = 0.897  n = 1206 (41) | 1.04 (0.72–1.51)  p = 0.840; q = 0.942  n = 1042 (39) | 1.01 (0.58–1.75)  p = 0.971; q = 0.996  n = 411 (18) |
| *– AMR* | 0.80 (0.62–1.02)  p = 0.075; q = 0.247  n = 1738 (56) | 0.82 (0.63–1.09)  p = 0.174; q = 0.589  n = 1592 (46) | 0.87 (0.67–1.12)  p = 0.285; q = 0.543  n = 1540 (57) | 0.83 (0.64–1.07)  p = 0.147; q = 0.507  n = 1475 (55) | 1.07 (0.70–1.64)  p = 0.751; q = 0.858  n = 701 (24) |
| *– EAS* | — | 0.94 (0.38–2.33)  p = 0.887; q = 0.887  n = 138 (5) | — | — | — |
| *– EUR* | 0.90 (0.77–1.06)  p = 0.211; q = 0.435  n = 4435 (149) | 0.93 (0.79–1.08)  p = 0.320; q = 0.895  n = 4304 (171) | 0.88 (0.75–1.04)  p = 0.147; q = 0.426  n = 4194 (138) | 0.97 (0.82–1.14)  p = 0.702; q = 0.877  n = 3959 (144) | 0.89 (0.70–1.12)  p = 0.319; q = 0.911  n = 1920 (71) |
| *– SAS* | — | — | — | — | — |
| **Urethritis** |  |  |  |  |  |
| *– AFR* | 1.45 (1.13–1.88)  p = 0.004; q = 0.069  n = 1399 (76) | 1.21 (0.86–1.70)  p = 0.276; q = 0.671  n = 1242 (42) | 1.08 (0.77–1.52)  p = 0.644; q = 0.912  n = 1206 (41) | 1.14 (0.79–1.63)  p = 0.492; q = 0.706  n = 1042 (39) | 0.83 (0.48–1.43)  p = 0.498; q = 0.788  n = 411 (18) |
| *– AMR* | 0.90 (0.68–1.19)  p = 0.447; q = 0.529  n = 1738 (56) | 1.23 (0.91–1.65)  p = 0.177; q = 0.589  n = 1592 (46) | 1.10 (0.84–1.45)  p = 0.488; q = 0.543  n = 1540 (57) | 0.99 (0.75–1.31)  p = 0.940; q = 0.940  n = 1475 (55) | 1.04 (0.68–1.59)  p = 0.858; q = 0.858  n = 701 (24) |
| *– EAS* | — | 1.47 (0.57–3.80)  p = 0.428; q = 0.721  n = 138 (5) | — | — | — |
| *– EUR* | 0.92 (0.78–1.08)  p = 0.315; q = 0.454  n = 4435 (149) | 1.14 (0.98–1.33)  p = 0.091; q = 0.518  n = 4304 (171) | 1.06 (0.89–1.26)  p = 0.515; q = 0.912  n = 4194 (138) | 1.07 (0.90–1.26)  p = 0.436; q = 0.877  n = 3959 (144) | 1.00 (0.79–1.27)  p = 0.985; q = 0.997  n = 1920 (71) |
| *– SAS* | — | — | — | — | — |

**ASD (screener)**

| **Disorder / Ancestry** | **Baseline** | **Year 1** | **Year 2** | **Year 3** | **Year 4** |
| --- | --- | --- | --- | --- | --- |
| **Addison’s disease** |  |  |  |  |  |
| *– AFR* | 1.20 (0.77–1.87)  p = 0.409; q = 0.773  n = 1399 (23) | 1.23 (0.78–1.92)  p = 0.370; q = 0.716  n = 1399 (23) | 1.26 (0.79–2.00)  p = 0.329; q = 0.622  n = 1399 (23) | 1.33 (0.77–2.30)  p = 0.307; q = 0.741  n = 1399 (23) | 0.75 (0.30–1.86)  p = 0.530; q = 0.927  n = 1399 (23) |
| *– AMR* | 0.72 (0.46–1.12)  p = 0.149; q = 0.309  n = 1737 (20) | 0.70 (0.45–1.11)  p = 0.133; q = 0.302  n = 1737 (20) | 0.61 (0.36–1.04)  p = 0.070; q = 0.349  n = 1737 (20) | 0.66 (0.40–1.09)  p = 0.105; q = 0.350  n = 1737 (20) | 0.87 (0.44–1.70)  p = 0.679; q = 0.871  n = 1737 (20) |
| *– EAS* | — | — | — | — | — |
| *– EUR* | 1.05 (0.84–1.32)  p = 0.682; q = 0.871  n = 4422 (76) | 1.01 (0.80–1.28)  p = 0.938; q = 0.987  n = 4422 (76) | 1.03 (0.81–1.31)  p = 0.828; q = 0.872  n = 4422 (76) | 1.08 (0.84–1.40)  p = 0.528; q = 0.746  n = 4422 (76) | 1.37 (0.94–2.00)  p = 0.103; q = 0.650  n = 4422 (76) |
| *– SAS* | — | — | — | — | — |
| **Dermatitis herpetiformis** |  |  |  |  |  |
| *– AFR* | 1.04 (0.62–1.75)  p = 0.867; q = 0.922  n = 1399 (23) | 1.04 (0.61–1.75)  p = 0.888; q = 0.943  n = 1399 (23) | 1.02 (0.61–1.70)  p = 0.940; q = 0.959  n = 1399 (23) | 1.39 (0.68–2.83)  p = 0.364; q = 0.741  n = 1399 (23) | 0.88 (0.34–2.26)  p = 0.794; q = 0.935  n = 1399 (23) |
| *– AMR* | 0.95 (0.62–1.46)  p = 0.812; q = 0.840  n = 1737 (20) | 0.96 (0.62–1.50)  p = 0.868; q = 0.965  n = 1737 (20) | 0.83 (0.52–1.31)  p = 0.428; q = 0.535  n = 1737 (20) | 0.89 (0.56–1.41)  p = 0.618; q = 0.699  n = 1737 (20) | 1.01 (0.52–1.96)  p = 0.970; q = 0.970  n = 1737 (20) |
| *– EAS* | — | — | — | — | — |
| *– EUR* | 0.89 (0.71–1.11)  p = 0.307; q = 0.871  n = 4422 (76) | 0.83 (0.66–1.05)  p = 0.122; q = 0.490  n = 4422 (76) | 0.86 (0.68–1.09)  p = 0.216; q = 0.648  n = 4422 (76) | 0.85 (0.66–1.09)  p = 0.204; q = 0.679  n = 4422 (76) | 1.00 (0.68–1.46)  p = 0.981; q = 0.992  n = 4422 (76) |
| *– SAS* | — | — | — | — | — |
| **Urethritis** |  |  |  |  |  |
| *– AFR* | 0.62 (0.40–0.97)  p = 0.037; q = 0.575  n = 1399 (23) | 0.61 (0.39–0.96)  p = 0.033; q = 0.560  n = 1399 (23) | 0.62 (0.40–0.99)  p = 0.044; q = 0.622  n = 1399 (23) | 0.58 (0.34–1.00)  p = 0.052; q = 0.562  n = 1399 (23) | 1.14 (0.41–3.14)  p = 0.801; q = 0.935  n = 1399 (23) |
| *– AMR* | 1.13 (0.72–1.76)  p = 0.600; q = 0.750  n = 1737 (20) | 1.19 (0.76–1.89)  p = 0.447; q = 0.603  n = 1737 (20) | 1.12 (0.68–1.85)  p = 0.644; q = 0.716  n = 1737 (20) | 1.12 (0.69–1.83)  p = 0.639; q = 0.699  n = 1737 (20) | 1.10 (0.57–2.12)  p = 0.784; q = 0.871  n = 1737 (20) |
| *– EAS* | — | — | — | — | — |
| *– EUR* | 0.81 (0.65–1.02)  p = 0.068; q = 0.530  n = 4422 (76) | 0.75 (0.59–0.94)  p = 0.014; q = 0.290  n = 4422 (76) | 0.83 (0.65–1.06)  p = 0.128; q = 0.648  n = 4422 (76) | 0.79 (0.62–1.01)  p = 0.064; q = 0.627  n = 4422 (76) | 0.79 (0.54–1.16)  p = 0.227; q = 0.650  n = 4422 (76) |
| *– SAS* | — | — | — | — | — |

EUR, European; FDR, false discovery rate; GWAS, genome-wide association study.

**Table S9.** Associations between polygenic scores and neurodevelopmental outcomes for conditions lacking ancestry-matched GWAS in African and admixed American participants: cross-validation sensitivity analysis.

For conditions with no GWAS in the participant's ancestry group, the best-performing source panel was selected by 100 random half-splits: in each fold, the panel was chosen in a training half and the association re-estimated in the held-out half. GWAS indicates the panel selected most frequently across folds; n is the mean analytic sample across folds, with the mean number of cases in parentheses, both rounded. Estimates are odds ratios (95% CI).

**ADHD diagnosis**

| **Disorder** | **Ancestry** | **Baseline** | **Year 1** | **Year 2** | **Year 3** | **Year 4** |
| --- | --- | --- | --- | --- | --- | --- |
| **Behçet syndrome** | *AFR* | 0.97 (0.70–1.33)  p = 0.832; q = 0.953  GWAS: EAS \| n = 692 (58) | 0.98 (0.67–1.41)  p = 0.894; q = 0.894  GWAS: EAS \| n = 614 (56) | 1.16 (0.63–2.14)  p = 0.627; q = 0.969  GWAS: EAS \| n = 592 (25) | — | — |
|  | *AMR* | 1.08 (0.76–1.54)  p = 0.674; q = 0.991  GWAS: EAS \| n = 855 (48) | 0.96 (0.55–1.68)  p = 0.877; q = 0.997  GWAS: EAS \| n = 782 (55) | 1.23 (0.79–1.91)  p = 0.362; q = 0.984  GWAS: EAS \| n = 757 (36) | — | — |
| **Crohn disease** | *AFR* | — | — | — | — | — |
|  | *AMR* | 1.00 (0.53–1.86)  p = 0.991; q = 0.991  GWAS: EUR \| n = 855 (48) | 0.99 (0.64–1.53)  p = 0.971; q = 0.997  GWAS: EUR \| n = 782 (55) | 0.96 (0.56–1.65)  p = 0.893; q = 0.984  GWAS: EAS \| n = 757 (36) | — | — |
| **Sjögren syndrome** | *AFR* | 1.48 (0.31–7.06)  p = 0.619; q = 0.953  GWAS: EUR \| n = 692 (58) | 0.79 (0.16–3.91)  p = 0.769; q = 0.894  GWAS: EAS \| n = 614 (56) | 1.04 (0.17–6.33)  p = 0.969; q = 0.969  GWAS: EAS \| n = 592 (25) | — | — |
|  | *AMR* | 0.68 (0.13–3.65)  p = 0.656; q = 0.991  GWAS: EAS \| n = 855 (48) | 1.32 (0.28–6.17)  p = 0.721; q = 0.997  GWAS: EUR \| n = 782 (55) | 0.70 (0.10–4.81)  p = 0.715; q = 0.984  GWAS: EUR \| n = 757 (36) | — | — |
| **Alopecia areata** | *AFR* | — | — | — | — | — |
|  | *AMR* | 0.97 (0.64–1.48)  p = 0.893; q = 0.991  GWAS: AFR \| n = 855 (48) | 0.91 (0.61–1.36)  p = 0.647; q = 0.997  GWAS: AFR \| n = 782 (55) | 1.23 (0.71–2.11)  p = 0.457; q = 0.984  GWAS: EUR \| n = 757 (36) | — | — |
| **Ankylosing spondylitis** | *AFR* | 0.99 (0.70–1.40)  p = 0.953; q = 0.953  GWAS: EAS \| n = 692 (58) | 1.09 (0.77–1.55)  p = 0.624; q = 0.894  GWAS: EAS \| n = 614 (56) | 1.05 (0.63–1.76)  p = 0.847; q = 0.969  GWAS: EAS \| n = 592 (25) | — | — |
|  | *AMR* | 1.03 (0.65–1.65)  p = 0.889; q = 0.991  GWAS: EAS \| n = 855 (48) | 1.00 (0.65–1.55)  p = 0.984; q = 0.997  GWAS: EUR \| n = 782 (55) | 1.00 (0.65–1.55)  p = 0.984; q = 0.984  GWAS: EAS \| n = 757 (36) | — | — |
| **Glomerulonephritis** | *AFR* | — | — | — | — | — |
|  | *AMR* | 0.98 (0.62–1.53)  p = 0.917; q = 0.991  GWAS: EUR \| n = 855 (48) | 1.02 (0.64–1.63)  p = 0.933; q = 0.997  GWAS: AFR \| n = 782 (55) | 0.88 (0.57–1.36)  p = 0.559; q = 0.984  GWAS: AFR \| n = 757 (36) | — | — |
| **Hypothyroidism** | *AFR* | — | — | — | — | — |
|  | *AMR* | 1.07 (0.65–1.74)  p = 0.798; q = 0.991  GWAS: AFR \| n = 855 (48) | 1.01 (0.70–1.47)  p = 0.939; q = 0.997  GWAS: EAS \| n = 782 (55) | 1.11 (0.58–2.10)  p = 0.759; q = 0.984  GWAS: EAS \| n = 757 (36) | — | — |
| **Other urinary system disorders** | *AFR* | — | — | — | — | — |
|  | *AMR* | 1.07 (0.69–1.64)  p = 0.765; q = 0.991  GWAS: EUR \| n = 855 (48) | 0.91 (0.61–1.36)  p = 0.646; q = 0.997  GWAS: EAS \| n = 782 (55) | 1.15 (0.68–1.95)  p = 0.611; q = 0.984  GWAS: AFR \| n = 757 (36) | — | — |
| **Polyuria** | *AFR* | — | — | — | — | — |
|  | *AMR* | 1.05 (0.61–1.82)  p = 0.858; q = 0.991  GWAS: AFR \| n = 855 (48) | 1.00 (0.64–1.56)  p = 0.997; q = 0.997  GWAS: AFR \| n = 782 (55) | 0.99 (0.61–1.62)  p = 0.970; q = 0.984  GWAS: EAS \| n = 757 (36) | — | — |
| **Ulcerative colitis** | *AFR* | — | — | — | — | — |
|  | *AMR* | 0.88 (0.61–1.26)  p = 0.480; q = 0.991  GWAS: EUR \| n = 855 (48) | 0.98 (0.62–1.55)  p = 0.929; q = 0.997  GWAS: EUR \| n = 782 (55) | 0.89 (0.57–1.39)  p = 0.623; q = 0.984  GWAS: AFR \| n = 757 (36) | — | — |

**ADHD symptoms**

| **Disorder** | **Ancestry** | **Baseline** | **Year 1** | **Year 2** | **Year 3** | **Year 4** |
| --- | --- | --- | --- | --- | --- | --- |
| **Behçet syndrome** | *AFR* | 0.93 (0.70–1.24)  p = 0.627; q = 0.801  GWAS: EAS \| n = 693 (66) | 0.94 (0.61–1.45)  p = 0.789; q = 0.789  GWAS: EAS \| n = 615 (41) | 0.93 (0.53–1.65)  p = 0.810; q = 0.982  GWAS: EUR \| n = 592 (38) | 0.92 (0.47–1.80)  p = 0.811; q = 0.904  GWAS: EUR \| n = 535 (33) | 0.96 (0.37–2.47)  p = 0.934; q = 0.995  GWAS: EAS \| n = 208 (12) |
|  | *AMR* | 0.97 (0.68–1.37)  p = 0.851; q = 0.992  GWAS: EAS \| n = 856 (54) | 1.16 (0.76–1.75)  p = 0.497; q = 0.986  GWAS: EAS \| n = 785 (45) | 1.02 (0.66–1.59)  p = 0.918; q = 0.997  GWAS: EUR \| n = 758 (48) | 1.21 (0.84–1.74)  p = 0.314; q = 0.965  GWAS: EUR \| n = 757 (47) | 0.98 (0.38–2.54)  p = 0.968; q = 0.981  GWAS: EUR \| n = 362 (14) |
| **Crohn disease** | *AFR* | — | — | — | — | — |
|  | *AMR* | 0.94 (0.61–1.46)  p = 0.794; q = 0.992  GWAS: AFR \| n = 856 (54) | 1.02 (0.67–1.54)  p = 0.939; q = 0.986  GWAS: EAS \| n = 785 (45) | 1.01 (0.68–1.50)  p = 0.976; q = 0.997  GWAS: EAS \| n = 758 (48) | 0.92 (0.60–1.43)  p = 0.718; q = 0.965  GWAS: AFR \| n = 757 (47) | 1.39 (0.74–2.63)  p = 0.309; q = 0.981  GWAS: EUR \| n = 362 (14) |
| **Sjögren syndrome** | *AFR* | 1.34 (0.38–4.77)  p = 0.653; q = 0.801  GWAS: EAS \| n = 693 (66) | 2.16 (0.21–21.78)  p = 0.514; q = 0.789  GWAS: EAS \| n = 615 (41) | 1.03 (0.12–8.74)  p = 0.982; q = 0.982  GWAS: EAS \| n = 592 (38) | 1.58 (0.22–11.32)  p = 0.648; q = 0.904  GWAS: EAS \| n = 535 (33) | 1.71 (0.04–81.50)  p = 0.786; q = 0.995  GWAS: EAS \| n = 208 (12) |
|  | *AMR* | 0.99 (0.33–2.96)  p = 0.992; q = 0.992  GWAS: EUR \| n = 856 (54) | 1.23 (0.20–7.48)  p = 0.825; q = 0.986  GWAS: EUR \| n = 785 (45) | 0.66 (0.08–5.52)  p = 0.705; q = 0.997  GWAS: EUR \| n = 758 (48) | 0.64 (0.07–5.60)  p = 0.690; q = 0.965  GWAS: EUR \| n = 757 (47) | 0.62 (0.02–21.74)  p = 0.795; q = 0.981  GWAS: EAS \| n = 362 (14) |
| **Alopecia areata** | *AFR* | — | — | — | — | — |
|  | *AMR* | 1.05 (0.68–1.62)  p = 0.824; q = 0.992  GWAS: EUR \| n = 856 (54) | 0.85 (0.52–1.38)  p = 0.508; q = 0.986  GWAS: AFR \| n = 785 (45) | 1.07 (0.66–1.73)  p = 0.798; q = 0.997  GWAS: EUR \| n = 758 (48) | 1.12 (0.74–1.68)  p = 0.591; q = 0.965  GWAS: EUR \| n = 757 (47) | 0.93 (0.43–2.02)  p = 0.856; q = 0.981  GWAS: AFR \| n = 362 (14) |
| **Ankylosing spondylitis** | *AFR* | 1.04 (0.77–1.41)  p = 0.801; q = 0.801  GWAS: EAS \| n = 693 (66) | 0.91 (0.60–1.38)  p = 0.656; q = 0.789  GWAS: EAS \| n = 615 (41) | 1.09 (0.71–1.68)  p = 0.690; q = 0.982  GWAS: EUR \| n = 592 (38) | 1.03 (0.63–1.70)  p = 0.904; q = 0.904  GWAS: EAS \| n = 535 (33) | 1.00 (0.43–2.29)  p = 0.995; q = 0.995  GWAS: EAS \| n = 208 (12) |
|  | *AMR* | 1.07 (0.72–1.59)  p = 0.750; q = 0.992  GWAS: EAS \| n = 856 (54) | 0.95 (0.66–1.38)  p = 0.800; q = 0.986  GWAS: EAS \| n = 785 (45) | 1.01 (0.65–1.57)  p = 0.973; q = 0.997  GWAS: EAS \| n = 758 (48) | 1.19 (0.81–1.75)  p = 0.365; q = 0.965  GWAS: EAS \| n = 757 (47) | 0.79 (0.39–1.58)  p = 0.500; q = 0.981  GWAS: EAS \| n = 362 (14) |
| **Glomerulonephritis** | *AFR* | — | — | — | — | — |
|  | *AMR* | 0.97 (0.66–1.45)  p = 0.898; q = 0.992  GWAS: EAS \| n = 856 (54) | 0.97 (0.61–1.56)  p = 0.913; q = 0.986  GWAS: EUR \| n = 785 (45) | 0.93 (0.63–1.38)  p = 0.714; q = 0.997  GWAS: AFR \| n = 758 (48) | 0.93 (0.56–1.55)  p = 0.777; q = 0.965  GWAS: EUR \| n = 757 (47) | 0.81 (0.30–2.21)  p = 0.682; q = 0.981  GWAS: EAS \| n = 362 (14) |
| **Hypothyroidism** | *AFR* | — | — | — | — | — |
|  | *AMR* | 1.01 (0.66–1.55)  p = 0.956; q = 0.992  GWAS: AFR \| n = 856 (54) | 0.94 (0.60–1.47)  p = 0.776; q = 0.986  GWAS: EUR \| n = 785 (45) | 1.04 (0.62–1.74)  p = 0.883; q = 0.997  GWAS: EUR \| n = 758 (48) | 1.09 (0.56–2.12)  p = 0.799; q = 0.965  GWAS: AFR \| n = 757 (47) | 1.31 (0.55–3.13)  p = 0.547; q = 0.981  GWAS: EAS \| n = 362 (14) |
| **Other urinary system disorders** | *AFR* | — | — | — | — | — |
|  | *AMR* | 1.10 (0.70–1.73)  p = 0.676; q = 0.992  GWAS: EUR \| n = 856 (54) | 1.00 (0.59–1.67)  p = 0.986; q = 0.986  GWAS: EUR \| n = 785 (45) | 1.07 (0.71–1.61)  p = 0.742; q = 0.997  GWAS: EAS \| n = 758 (48) | 0.98 (0.58–1.67)  p = 0.953; q = 0.965  GWAS: EUR \| n = 757 (47) | 1.03 (0.40–2.64)  p = 0.946; q = 0.981  GWAS: AFR \| n = 362 (14) |
| **Polyuria** | *AFR* | — | — | — | — | — |
|  | *AMR* | 1.18 (0.80–1.73)  p = 0.411; q = 0.992  GWAS: AFR \| n = 856 (54) | 0.88 (0.56–1.37)  p = 0.568; q = 0.986  GWAS: EUR \| n = 785 (45) | 1.12 (0.76–1.66)  p = 0.565; q = 0.997  GWAS: AFR \| n = 758 (48) | 0.99 (0.60–1.62)  p = 0.965; q = 0.965  GWAS: AFR \| n = 757 (47) | 1.14 (0.49–2.69)  p = 0.760; q = 0.981  GWAS: AFR \| n = 362 (14) |
| **Ulcerative colitis** | *AFR* | — | — | — | — | — |
|  | *AMR* | 1.06 (0.74–1.52)  p = 0.761; q = 0.992  GWAS: AFR \| n = 856 (54) | 1.08 (0.74–1.56)  p = 0.692; q = 0.986  GWAS: EUR \| n = 785 (45) | 1.00 (0.60–1.68)  p = 0.997; q = 0.997  GWAS: AFR \| n = 758 (48) | 0.98 (0.57–1.70)  p = 0.943; q = 0.965  GWAS: AFR \| n = 757 (47) | 1.01 (0.32–3.25)  p = 0.981; q = 0.981  GWAS: AFR \| n = 362 (14) |

**ASD (CBCL)**

| **Disorder** | **Ancestry** | **Baseline** | **Year 1** | **Year 2** | **Year 3** | **Year 4** |
| --- | --- | --- | --- | --- | --- | --- |
| **Behçet syndrome** | *AFR* | 0.95 (0.57–1.58)  p = 0.851; q = 0.978  GWAS: EUR \| n = 700 (38) | 1.02 (0.54–1.93)  p = 0.948; q = 0.948  GWAS: EUR \| n = 621 (21) | 0.98 (0.53–1.84)  p = 0.958; q = 0.958  GWAS: EUR \| n = 603 (21) | 0.93 (0.38–2.25)  p = 0.863; q = 0.988  GWAS: EAS \| n = 521 (20) | 1.08 (0.27–4.36)  p = 0.914; q = 0.938  GWAS: EUR \| n = 205 (9) |
|  | *AMR* | 1.12 (0.65–1.93)  p = 0.692; q = 0.692  GWAS: EUR \| n = 870 (28) | 1.36 (0.80–2.30)  p = 0.256; q = 0.903  GWAS: EUR \| n = 796 (22) | 1.02 (0.63–1.65)  p = 0.942; q = 0.966  GWAS: EAS \| n = 770 (28) | 1.11 (0.68–1.81)  p = 0.689; q = 0.940  GWAS: EUR \| n = 738 (27) | 1.04 (0.43–2.53)  p = 0.933; q = 0.980  GWAS: EAS \| n = 351 (12) |
| **Crohn disease** | *AFR* | — | — | — | — | — |
|  | *AMR* | 0.85 (0.51–1.40)  p = 0.522; q = 0.692  GWAS: AFR \| n = 870 (28) | 0.95 (0.45–2.01)  p = 0.903; q = 0.903  GWAS: AFR \| n = 796 (22) | 0.97 (0.58–1.62)  p = 0.917; q = 0.966  GWAS: AFR \| n = 770 (28) | 1.06 (0.66–1.70)  p = 0.818; q = 0.940  GWAS: AFR \| n = 738 (27) | 1.32 (0.50–3.45)  p = 0.572; q = 0.980  GWAS: EUR \| n = 351 (12) |
| **Sjögren syndrome** | *AFR* | 1.03 (0.12–8.77)  p = 0.978; q = 0.978  GWAS: EAS \| n = 700 (38) | 0.50 (0.05–5.14)  p = 0.559; q = 0.948  GWAS: EAS \| n = 621 (21) | 2.01 (0.11–37.70)  p = 0.642; q = 0.958  GWAS: EAS \| n = 603 (21) | 1.24 (0.11–13.79)  p = 0.859; q = 0.988  GWAS: EAS \| n = 521 (20) | 0.58 (0.01–45.72)  p = 0.804; q = 0.938  GWAS: EAS \| n = 205 (9) |
|  | *AMR* | 0.59 (0.08–4.26)  p = 0.600; q = 0.692  GWAS: EUR \| n = 870 (28) | 1.81 (0.16–20.77)  p = 0.632; q = 0.903  GWAS: EUR \| n = 796 (22) | 1.15 (0.09–14.57)  p = 0.916; q = 0.966  GWAS: EAS \| n = 770 (28) | 0.65 (0.10–4.07)  p = 0.641; q = 0.940  GWAS: EUR \| n = 738 (27) | 1.33 (0.05–32.77)  p = 0.861; q = 0.980  GWAS: EAS \| n = 351 (12) |
| **Alopecia areata** | *AFR* | — | — | — | — | — |
|  | *AMR* | 0.87 (0.48–1.58)  p = 0.644; q = 0.692  GWAS: AFR \| n = 870 (28) | 1.13 (0.61–2.12)  p = 0.690; q = 0.903  GWAS: AFR \| n = 796 (22) | 0.92 (0.53–1.57)  p = 0.751; q = 0.966  GWAS: EUR \| n = 770 (28) | 0.79 (0.45–1.38)  p = 0.408; q = 0.940  GWAS: EUR \| n = 738 (27) | 0.98 (0.29–3.34)  p = 0.980; q = 0.980  GWAS: AFR \| n = 351 (12) |
| **Ankylosing spondylitis** | *AFR* | 0.98 (0.63–1.53)  p = 0.928; q = 0.978  GWAS: EUR \| n = 700 (38) | 0.93 (0.54–1.58)  p = 0.777; q = 0.948  GWAS: EUR \| n = 621 (21) | 0.94 (0.44–1.97)  p = 0.861; q = 0.958  GWAS: EAS \| n = 603 (21) | 0.99 (0.50–1.98)  p = 0.988; q = 0.988  GWAS: EUR \| n = 521 (20) | 0.95 (0.29–3.10)  p = 0.938; q = 0.938  GWAS: EAS \| n = 205 (9) |
|  | *AMR* | 1.18 (0.72–1.93)  p = 0.510; q = 0.692  GWAS: EAS \| n = 870 (28) | 1.24 (0.73–2.10)  p = 0.431; q = 0.903  GWAS: EUR \| n = 796 (22) | 1.03 (0.58–1.83)  p = 0.915; q = 0.966  GWAS: EAS \| n = 770 (28) | 1.06 (0.59–1.88)  p = 0.851; q = 0.940  GWAS: EAS \| n = 738 (27) | 0.87 (0.40–1.93)  p = 0.738; q = 0.980  GWAS: EUR \| n = 351 (12) |
| **Glomerulonephritis** | *AFR* | — | — | — | — | — |
|  | *AMR* | 1.18 (0.66–2.09)  p = 0.574; q = 0.692  GWAS: EAS \| n = 870 (28) | 0.88 (0.47–1.66)  p = 0.697; q = 0.903  GWAS: AFR \| n = 796 (22) | 0.95 (0.51–1.76)  p = 0.869; q = 0.966  GWAS: EUR \| n = 770 (28) | 1.11 (0.57–2.16)  p = 0.767; q = 0.940  GWAS: EUR \| n = 738 (27) | 1.10 (0.50–2.42)  p = 0.805; q = 0.980  GWAS: AFR \| n = 351 (12) |
| **Hypothyroidism** | *AFR* | — | — | — | — | — |
|  | *AMR* | 1.43 (0.86–2.38)  p = 0.164; q = 0.692  GWAS: AFR \| n = 870 (28) | 1.10 (0.65–1.87)  p = 0.729; q = 0.903  GWAS: EAS \| n = 796 (22) | 1.10 (0.69–1.76)  p = 0.687; q = 0.966  GWAS: EAS \| n = 770 (28) | 1.03 (0.48–2.23)  p = 0.940; q = 0.940  GWAS: AFR \| n = 738 (27) | 1.17 (0.43–3.19)  p = 0.762; q = 0.980  GWAS: EAS \| n = 351 (12) |
| **Other urinary system disorders** | *AFR* | — | — | — | — | — |
|  | *AMR* | 1.12 (0.64–1.97)  p = 0.681; q = 0.692  GWAS: EAS \| n = 870 (28) | 1.09 (0.54–2.20)  p = 0.805; q = 0.903  GWAS: EUR \| n = 796 (22) | 0.91 (0.53–1.55)  p = 0.721; q = 0.966  GWAS: EUR \| n = 770 (28) | 0.81 (0.42–1.53)  p = 0.509; q = 0.940  GWAS: EAS \| n = 738 (27) | 0.87 (0.26–2.85)  p = 0.817; q = 0.980  GWAS: AFR \| n = 351 (12) |
| **Polyuria** | *AFR* | — | — | — | — | — |
|  | *AMR* | 1.24 (0.73–2.11)  p = 0.432; q = 0.692  GWAS: EUR \| n = 870 (28) | 0.94 (0.46–1.90)  p = 0.852; q = 0.903  GWAS: AFR \| n = 796 (22) | 1.04 (0.60–1.79)  p = 0.891; q = 0.966  GWAS: EUR \| n = 770 (28) | 0.93 (0.56–1.55)  p = 0.785; q = 0.940  GWAS: EAS \| n = 738 (27) | 1.05 (0.40–2.75)  p = 0.928; q = 0.980  GWAS: EAS \| n = 351 (12) |
| **Ulcerative colitis** | *AFR* | — | — | — | — | — |
|  | *AMR* | 0.81 (0.50–1.33)  p = 0.406; q = 0.692  GWAS: AFR \| n = 870 (28) | 0.89 (0.47–1.67)  p = 0.708; q = 0.903  GWAS: AFR \| n = 796 (22) | 1.01 (0.54–1.91)  p = 0.966; q = 0.966  GWAS: AFR \| n = 770 (28) | 1.08 (0.52–2.23)  p = 0.843; q = 0.940  GWAS: AFR \| n = 738 (27) | 1.29 (0.49–3.36)  p = 0.603; q = 0.980  GWAS: EUR \| n = 351 (12) |

**ASD (screener)**

| **Disorder** | **Ancestry** | **Baseline** | **Year 1** | **Year 2** | **Year 3** | **Year 4** |
| --- | --- | --- | --- | --- | --- | --- |
| **Behçet syndrome** | *AFR* | 0.81 (0.39–1.68)  p = 0.570; q = 0.855  GWAS: EAS \| n = 700 (11) | 0.85 (0.43–1.70)  p = 0.644; q = 0.959  GWAS: EAS \| n = 700 (12) | 0.83 (0.42–1.67)  p = 0.609; q = 0.836  GWAS: EAS \| n = 700 (12) | 0.92 (0.38–2.24)  p = 0.862; q = 0.955  GWAS: EAS \| n = 700 (12) | † Unstable  n = 700 (12 cases) |
|  | *AMR* | 0.84 (0.40–1.79)  p = 0.656; q = 0.966  GWAS: EAS \| n = 869 (10) | 0.85 (0.40–1.84)  p = 0.687; q = 0.990  GWAS: EUR \| n = 869 (10) | 1.03 (0.44–2.42)  p = 0.948; q = 0.948  GWAS: EUR \| n = 869 (10) | 0.91 (0.41–2.03)  p = 0.821; q = 0.936  GWAS: EAS \| n = 869 (10) | 1.08 (0.10–11.78)  p = 0.950; q = 0.999  GWAS: EAS \| n = 869 (10) |
| **Crohn disease** | *AFR* | — | — | — | — | — |
|  | *AMR* | 0.85 (0.40–1.83)  p = 0.686; q = 0.966  GWAS: AFR \| n = 869 (10) | 0.87 (0.35–2.12)  p = 0.753; q = 0.990  GWAS: EUR \| n = 869 (10) | 0.75 (0.26–2.15)  p = 0.591; q = 0.948  GWAS: AFR \| n = 869 (10) | 0.81 (0.29–2.24)  p = 0.680; q = 0.936  GWAS: EUR \| n = 869 (10) | † Unstable  n = 869 (10 cases) |
| **Sjögren syndrome** | *AFR* | 2.56 (0.10–63.05)  p = 0.565; q = 0.855  GWAS: EUR \| n = 700 (11) | 5.05 (0.09–292.02)  p = 0.434; q = 0.959  GWAS: EUR \| n = 700 (12) | 4.73 (0.09–239.96)  p = 0.438; q = 0.836  GWAS: EUR \| n = 700 (12) | 7.36 (0.10–558.61)  p = 0.366; q = 0.955  GWAS: EUR \| n = 700 (12) | † Unstable  n = 700 (12 cases) |
|  | *AMR* | 0.92 (0.03–28.33)  p = 0.963; q = 0.966  GWAS: EAS \| n = 869 (10) | 1.03 (0.02–52.24)  p = 0.990; q = 0.990  GWAS: EAS \| n = 869 (10) | 1.38 (0.02–101.66)  p = 0.882; q = 0.948  GWAS: EAS \| n = 869 (10) | 1.98 (0.03–127.25)  p = 0.747; q = 0.936  GWAS: EAS \| n = 869 (10) | † Unstable  n = 869 (10 cases) |
| **Alopecia areata** | *AFR* | — | — | — | — | — |
|  | *AMR* | 1.11 (0.48–2.58)  p = 0.814; q = 0.966  GWAS: EUR \| n = 869 (10) | 1.17 (0.46–2.99)  p = 0.740; q = 0.990  GWAS: AFR \| n = 869 (10) | 1.27 (0.46–3.49)  p = 0.640; q = 0.948  GWAS: AFR \| n = 869 (10) | 1.29 (0.52–3.19)  p = 0.586; q = 0.936  GWAS: EUR \| n = 869 (10) | 1.00 (0.19–5.29)  p = 0.996; q = 0.999  GWAS: EUR \| n = 869 (10) |
| **Ankylosing spondylitis** | *AFR* | 1.01 (0.36–2.86)  p = 0.989; q = 0.989  GWAS: EUR \| n = 700 (11) | 1.03 (0.36–2.91)  p = 0.959; q = 0.959  GWAS: EUR \| n = 700 (12) | 0.91 (0.36–2.29)  p = 0.836; q = 0.836  GWAS: EUR \| n = 700 (12) | 1.04 (0.31–3.43)  p = 0.955; q = 0.955  GWAS: EAS \| n = 700 (12) | † Unstable  n = 700 (12 cases) |
|  | *AMR* | 0.75 (0.31–1.82)  p = 0.522; q = 0.966  GWAS: EAS \| n = 869 (10) | 0.70 (0.29–1.69)  p = 0.433; q = 0.990  GWAS: EAS \| n = 869 (10) | 0.61 (0.21–1.73)  p = 0.349; q = 0.948  GWAS: EAS \| n = 869 (10) | 0.66 (0.25–1.77)  p = 0.407; q = 0.936  GWAS: EAS \| n = 869 (10) | † Unstable  n = 869 (10 cases) |
| **Glomerulonephritis** | *AFR* | — | — | — | — | — |
|  | *AMR* | 1.02 (0.35–2.99)  p = 0.966; q = 0.966  GWAS: EAS \| n = 869 (10) | 1.20 (0.46–3.10)  p = 0.710; q = 0.990  GWAS: AFR \| n = 869 (10) | 1.31 (0.36–4.71)  p = 0.682; q = 0.948  GWAS: AFR \| n = 869 (10) | 1.33 (0.40–4.35)  p = 0.641; q = 0.936  GWAS: AFR \| n = 869 (10) | † Unstable  n = 869 (10 cases) |
| **Hypothyroidism** | *AFR* | — | — | — | — | — |
|  | *AMR* | 0.90 (0.33–2.46)  p = 0.843; q = 0.966  GWAS: EUR \| n = 869 (10) | 0.90 (0.28–2.92)  p = 0.863; q = 0.990  GWAS: EUR \| n = 869 (10) | 0.85 (0.29–2.49)  p = 0.766; q = 0.948  GWAS: EUR \| n = 869 (10) | 0.90 (0.31–2.57)  p = 0.842; q = 0.936  GWAS: EUR \| n = 869 (10) | † Unstable  n = 869 (10 cases) |
| **Other urinary system disorders** | *AFR* | — | — | — | — | — |
|  | *AMR* | 1.55 (0.62–3.91)  p = 0.352; q = 0.966  GWAS: EAS \| n = 869 (10) | 1.46 (0.54–3.92)  p = 0.454; q = 0.990  GWAS: EAS \| n = 869 (10) | 1.58 (0.47–5.26)  p = 0.458; q = 0.948  GWAS: AFR \| n = 869 (10) | 1.61 (0.55–4.69)  p = 0.384; q = 0.936  GWAS: AFR \| n = 869 (10) | † Unstable  n = 869 (10 cases) |
| **Polyuria** | *AFR* | — | — | — | — | — |
|  | *AMR* | 1.17 (0.37–3.69)  p = 0.789; q = 0.966  GWAS: EUR \| n = 869 (10) | 1.02 (0.32–3.27)  p = 0.967; q = 0.990  GWAS: AFR \| n = 869 (10) | 0.87 (0.27–2.84)  p = 0.821; q = 0.948  GWAS: AFR \| n = 869 (10) | 1.00 (0.28–3.57)  p = 0.997; q = 0.997  GWAS: AFR \| n = 869 (10) | 1.37 (0.16–11.44)  p = 0.770; q = 0.999  GWAS: EAS \| n = 869 (10) |
| **Ulcerative colitis** | *AFR* | — | — | — | — | — |
|  | *AMR* | 0.79 (0.34–1.83)  p = 0.584; q = 0.966  GWAS: AFR \| n = 869 (10) | 0.82 (0.34–2.01)  p = 0.667; q = 0.990  GWAS: AFR \| n = 869 (10) | 0.89 (0.26–2.97)  p = 0.846; q = 0.948  GWAS: AFR \| n = 869 (10) | 0.77 (0.29–2.07)  p = 0.608; q = 0.936  GWAS: AFR \| n = 869 (10) | 0.96 (0.20–4.54)  p = 0.959; q = 0.999  GWAS: AFR \| n = 869 (10) |

AFR, African; AMR, admixed American; CI, confidence interval; FDR, false discovery rate; GWAS, genome-wide association study; OR, odds ratio. —: insufficient cases (<5) or zero valid folds.

† Unstable estimate: complete or quasi-complete separation detected across cross-validation folds (SE > 10). This occurs in ASD screener at Year 4 where only 10–12 ASD screener cases exist in the full ancestry stratum, leaving as few as 5–6 cases in each test-half fold. These cells are retained to show which combinations were attempted but must not be interpreted.

**Table S10.** Cross-ancestry meta-analysis of polygenic score associations: ancestry-matched scores only.

Random-effects REML meta-analysis pooling matched-PRS estimates. OR (95% CI); p; q = FDR p; k = ancestries contributing; I² = between-ancestry heterogeneity. Bold/shaded: q < 0.05. EUR-only disorders excluded.

**ADHD diagnosis**

| **Disorder** | **Baseline** | **Year 1** | **Year 2** | **Year 3** | **Year 4** |
| --- | --- | --- | --- | --- | --- |
| Abdominal and pelvic pain | **1.15 (1.05–1.25)**  p = 0.002; q = 0.039  k = 3 (AFR;AMR;EUR)  I² = 0% | 1.15 (0.98–1.35)  p = 0.078; q = 0.657  k = 4 (AFR;AMR;EAS;EUR)  I² = 55% | 1.15 (0.98–1.36)  p = 0.085; q = 0.925  k = 3 (AFR;AMR;EUR)  I² = 45% | — | — |
| Alopecia areata | 1.04 (0.94–1.14)  p = 0.474; q = 0.954  k = 2 (AFR;EUR)  I² = 0% | 0.94 (0.86–1.03)  p = 0.215; q = 0.657  k = 2 (AFR;EUR)  I² = 0% | 1.04 (0.92–1.16)  p = 0.549; q = 0.925  k = 2 (AFR;EUR)  I² = 0% | — | — |
| Behçet syndrome | — | 0.71 (0.25–2.07)  p = 0.534; q = 0.783  k = 2 (EAS;EUR)  I² = 68% | — | — | — |
| Crohn disease | 0.90 (0.82–0.99)  p = 0.034; q = 0.192  k = 2 (AFR;EUR)  I² = 0% | 0.94 (0.86–1.03)  p = 0.168; q = 0.657  k = 3 (AFR;EAS;EUR)  I² = 0% | 0.97 (0.87–1.09)  p = 0.599; q = 0.925  k = 2 (AFR;EUR)  I² = 0% | — | — |
| Cystitis | 1.04 (0.95–1.13)  p = 0.409; q = 0.954  k = 3 (AFR;AMR;EUR)  I² = 0% | 0.98 (0.91–1.07)  p = 0.707; q = 0.858  k = 4 (AFR;AMR;EAS;EUR)  I² = 0% | 1.00 (0.90–1.10)  p = 0.932; q = 0.941  k = 3 (AFR;AMR;EUR)  I² = 0% | — | — |
| Dysuria | 1.01 (0.93–1.10)  p = 0.836; q = 0.976  k = 3 (AFR;AMR;EUR)  I² = 0% | 0.95 (0.87–1.03)  p = 0.202; q = 0.657  k = 3 (AFR;AMR;EUR)  I² = 0% | 0.97 (0.87–1.07)  p = 0.527; q = 0.925  k = 3 (AFR;AMR;EUR)  I² = 0% | — | — |
| Glomerulonephritis | 0.98 (0.89–1.08)  p = 0.757; q = 0.976  k = 2 (AFR;EUR)  I² = 0% | 0.95 (0.86–1.04)  p = 0.241; q = 0.657  k = 3 (AFR;EAS;EUR)  I² = 0% | 0.98 (0.88–1.10)  p = 0.763; q = 0.941  k = 2 (AFR;EUR)  I² = 0% | — | — |
| Hematuria | 1.01 (0.92–1.10)  p = 0.861; q = 0.976  k = 3 (AFR;AMR;EUR)  I² = 0% | 1.00 (0.92–1.09)  p = 0.985; q = 0.985  k = 4 (AFR;AMR;EAS;EUR)  I² = 0% | 1.08 (0.98–1.20)  p = 0.137; q = 0.925  k = 3 (AFR;AMR;EUR)  I² = 0% | — | — |
| Hypothyroidism | 0.97 (0.84–1.12)  p = 0.683; q = 0.976  k = 2 (AFR;EUR)  I² = 43% | 1.05 (0.96–1.15)  p = 0.271; q = 0.657  k = 3 (AFR;EAS;EUR)  I² = 0% | 1.00 (0.90–1.12)  p = 0.941; q = 0.941  k = 2 (AFR;EUR)  I² = 0% | — | — |
| Other urinary system disorders | 1.00 (0.91–1.10)  p = 0.982; q = 0.990  k = 2 (AFR;EUR)  I² = 0% | 1.10 (0.86–1.41)  p = 0.428; q = 0.783  k = 3 (AFR;EAS;EUR)  I² = 68% | 1.05 (0.94–1.17)  p = 0.401; q = 0.925  k = 2 (AFR;EUR)  I² = 0% | — | — |
| Polyuria | 0.90 (0.82–0.99)  p = 0.032; q = 0.192  k = 2 (AFR;EUR)  I² = 0% | 0.96 (0.88–1.06)  p = 0.442; q = 0.783  k = 3 (AFR;EAS;EUR)  I² = 1% | 0.94 (0.84–1.05)  p = 0.281; q = 0.925  k = 2 (AFR;EUR)  I² = 0% | — | — |
| Psoriasis | 0.93 (0.85–1.02)  p = 0.110; q = 0.469  k = 3 (AFR;AMR;EUR)  I² = 0% | 0.93 (0.85–1.02)  p = 0.128; q = 0.657  k = 4 (AFR;AMR;EAS;EUR)  I² = 8% | 0.92 (0.71–1.21)  p = 0.569; q = 0.925  k = 3 (AFR;AMR;EUR)  I² = 79% | — | — |
| Sjögren syndrome | — | 0.76 (0.27–2.12)  p = 0.599; q = 0.783  k = 2 (EAS;EUR)  I² = 38% | — | — | — |
| Type 1 diabetes mellitus | 1.03 (0.94–1.12)  p = 0.505; q = 0.954  k = 3 (AFR;AMR;EUR)  I² = 0% | 1.00 (0.87–1.15)  p = 0.982; q = 0.985  k = 4 (AFR;AMR;EAS;EUR)  I² = 46% | 1.05 (0.95–1.16)  p = 0.357; q = 0.925  k = 3 (AFR;AMR;EUR)  I² = 0% | — | — |
| Ulcerative colitis | 1.06 (0.96–1.16)  p = 0.242; q = 0.685  k = 2 (AFR;EUR)  I² = 0% | 1.01 (0.92–1.10)  p = 0.852; q = 0.965  k = 2 (AFR;EUR)  I² = 0% | 0.94 (0.84–1.04)  p = 0.236; q = 0.925  k = 2 (AFR;EUR)  I² = 0% | — | — |

**ADHD symptoms**

| **Disorder** | **Baseline** | **Year 1** | **Year 2** | **Year 3** | **Year 4** |
| --- | --- | --- | --- | --- | --- |
| Abdominal and pelvic pain | 1.14 (1.04–1.25)  p = 0.005; q = 0.088  k = 4 (AFR;AMR;EAS;EUR)  I² = 0% | 1.13 (1.02–1.24)  p = 0.015; q = 0.256  k = 4 (AFR;AMR;EAS;EUR)  I² = 0% | 1.16 (0.99–1.35)  p = 0.071; q = 0.600  k = 3 (AFR;AMR;EUR)  I² = 53% | 1.03 (0.88–1.19)  p = 0.721; q = 0.943  k = 3 (AFR;AMR;EUR)  I² = 46% | 1.05 (0.90–1.22)  p = 0.531; q = 0.845  k = 3 (AFR;AMR;EUR)  I² = 0% |
| Alopecia areata | 0.98 (0.88–1.08)  p = 0.661; q = 0.852  k = 2 (AFR;EUR)  I² = 0% | 0.96 (0.86–1.07)  p = 0.455; q = 0.766  k = 2 (AFR;EUR)  I² = 0% | 1.03 (0.92–1.15)  p = 0.607; q = 0.820  k = 2 (AFR;EUR)  I² = 0% | 0.97 (0.87–1.08)  p = 0.550; q = 0.935  k = 2 (AFR;EUR)  I² = 0% | 1.25 (1.06–1.47)  p = 0.010; q = 0.163  k = 2 (AFR;EUR)  I² = 0% |
| Behçet syndrome | 0.95 (0.67–1.33)  p = 0.752; q = 0.852  k = 2 (EAS;EUR)  I² = 11% | 0.77 (0.39–1.55)  p = 0.473; q = 0.766  k = 2 (EAS;EUR)  I² = 56% | — | — | — |
| Crohn disease | 0.92 (0.83–1.01)  p = 0.088; q = 0.635  k = 3 (AFR;EAS;EUR)  I² = 0% | 0.93 (0.79–1.09)  p = 0.350; q = 0.745  k = 3 (AFR;EAS;EUR)  I² = 28% | 0.96 (0.86–1.07)  p = 0.449; q = 0.695  k = 2 (AFR;EUR)  I² = 0% | 0.86 (0.63–1.18)  p = 0.359; q = 0.808  k = 2 (AFR;EUR)  I² = 79% | 0.98 (0.84–1.16)  p = 0.838; q = 0.890  k = 2 (AFR;EUR)  I² = 0% |
| Cystitis | 0.97 (0.89–1.06)  p = 0.545; q = 0.843  k = 4 (AFR;AMR;EAS;EUR)  I² = 0% | 1.06 (0.96–1.17)  p = 0.241; q = 0.745  k = 4 (AFR;AMR;EAS;EUR)  I² = 0% | 0.99 (0.86–1.13)  p = 0.840; q = 0.892  k = 3 (AFR;AMR;EUR)  I² = 37% | 0.98 (0.82–1.17)  p = 0.822; q = 0.983  k = 3 (AFR;AMR;EUR)  I² = 61% | 1.06 (0.91–1.23)  p = 0.457; q = 0.845  k = 3 (AFR;AMR;EUR)  I² = 0% |
| Dysuria | 1.02 (0.93–1.11)  p = 0.711; q = 0.852  k = 3 (AFR;AMR;EUR)  I² = 0% | 0.95 (0.86–1.05)  p = 0.339; q = 0.745  k = 3 (AFR;AMR;EUR)  I² = 4% | 0.92 (0.81–1.05)  p = 0.205; q = 0.690  k = 3 (AFR;AMR;EUR)  I² = 32% | 0.94 (0.85–1.03)  p = 0.188; q = 0.639  k = 3 (AFR;AMR;EUR)  I² = 0% | 0.86 (0.74–1.00)  p = 0.046; q = 0.394  k = 3 (AFR;AMR;EUR)  I² = 0% |
| Glomerulonephritis | 0.95 (0.86–1.05)  p = 0.336; q = 0.714  k = 3 (AFR;EAS;EUR)  I² = 0% | 1.02 (0.92–1.14)  p = 0.688; q = 0.825  k = 3 (AFR;EAS;EUR)  I² = 0% | 1.06 (0.95–1.18)  p = 0.300; q = 0.695  k = 2 (AFR;EUR)  I² = 0% | 1.04 (0.93–1.15)  p = 0.510; q = 0.935  k = 2 (AFR;EUR)  I² = 0% | 1.13 (0.96–1.33)  p = 0.157; q = 0.681  k = 2 (AFR;EUR)  I² = 0% |
| Hematuria | 0.94 (0.86–1.03)  p = 0.191; q = 0.707  k = 4 (AFR;AMR;EAS;EUR)  I² = 0% | 1.05 (0.88–1.24)  p = 0.588; q = 0.825  k = 4 (AFR;AMR;EAS;EUR)  I² = 51% | 1.02 (0.90–1.17)  p = 0.710; q = 0.820  k = 3 (AFR;AMR;EUR)  I² = 32% | 0.99 (0.86–1.14)  p = 0.879; q = 0.983  k = 3 (AFR;AMR;EUR)  I² = 38% | 1.04 (0.89–1.21)  p = 0.629; q = 0.845  k = 3 (AFR;AMR;EUR)  I² = 0% |
| Hypothyroidism | 1.07 (0.94–1.21)  p = 0.300; q = 0.714  k = 3 (AFR;EAS;EUR)  I² = 15% | 0.98 (0.88–1.09)  p = 0.768; q = 0.825  k = 3 (AFR;EAS;EUR)  I² = 0% | 0.95 (0.70–1.29)  p = 0.724; q = 0.820  k = 2 (AFR;EUR)  I² = 80% | 1.00 (0.77–1.29)  p = 0.983; q = 0.983  k = 2 (AFR;EUR)  I² = 68% | 1.00 (0.71–1.41)  p = 0.999; q = 0.999  k = 2 (AFR;EUR)  I² = 57% |
| Other urinary system disorders | 0.94 (0.85–1.04)  p = 0.239; q = 0.707  k = 3 (AFR;EAS;EUR)  I² = 0% | 1.02 (0.91–1.13)  p = 0.777; q = 0.825  k = 3 (AFR;EAS;EUR)  I² = 0% | 1.07 (0.96–1.20)  p = 0.239; q = 0.690  k = 2 (AFR;EUR)  I² = 0% | 0.95 (0.85–1.06)  p = 0.335; q = 0.808  k = 2 (AFR;EUR)  I² = 0% | 1.02 (0.87–1.20)  p = 0.808; q = 0.890  k = 2 (AFR;EUR)  I² = 0% |
| Polyuria | 0.88 (0.72–1.09)  p = 0.249; q = 0.707  k = 3 (AFR;EAS;EUR)  I² = 57% | 0.92 (0.82–1.02)  p = 0.109; q = 0.708  k = 3 (AFR;EAS;EUR)  I² = 0% | 0.94 (0.84–1.05)  p = 0.243; q = 0.690  k = 2 (AFR;EUR)  I² = 0% | 0.89 (0.80–0.99)  p = 0.035; q = 0.530  k = 2 (AFR;EUR)  I² = 0% | 1.09 (0.73–1.61)  p = 0.674; q = 0.845  k = 2 (AFR;EUR)  I² = 67% |
| Psoriasis | 0.94 (0.80–1.09)  p = 0.394; q = 0.744  k = 4 (AFR;AMR;EAS;EUR)  I² = 51% | 0.93 (0.85–1.03)  p = 0.150; q = 0.708  k = 4 (AFR;AMR;EAS;EUR)  I² = 0% | 0.94 (0.85–1.04)  p = 0.221; q = 0.690  k = 3 (AFR;AMR;EUR)  I² = 0% | 0.92 (0.83–1.01)  p = 0.083; q = 0.530  k = 3 (AFR;AMR;EUR)  I² = 0% | 1.16 (0.83–1.62)  p = 0.386; q = 0.845  k = 3 (AFR;AMR;EUR)  I² = 69% |
| Sjögren syndrome | 0.99 (0.87–1.11)  p = 0.818; q = 0.869  k = 2 (EAS;EUR)  I² = 0% | 1.53 (0.45–5.18)  p = 0.496; q = 0.766  k = 2 (EAS;EUR)  I² = 50% | — | — | — |
| Type 1 diabetes mellitus | 1.08 (0.98–1.18)  p = 0.112; q = 0.635  k = 4 (AFR;AMR;EAS;EUR)  I² = 0% | 0.99 (0.90–1.09)  p = 0.913; q = 0.913  k = 4 (AFR;AMR;EAS;EUR)  I² = 0% | 1.04 (0.95–1.15)  p = 0.412; q = 0.695  k = 3 (AFR;AMR;EUR)  I² = 0% | 1.08 (0.98–1.19)  p = 0.125; q = 0.530  k = 3 (AFR;AMR;EUR)  I² = 0% | 1.05 (0.89–1.23)  p = 0.580; q = 0.845  k = 3 (AFR;AMR;EUR)  I² = 8% |
| Ulcerative colitis | 0.93 (0.77–1.13)  p = 0.488; q = 0.830  k = 2 (AFR;EUR)  I² = 67% | 0.98 (0.88–1.09)  p = 0.732; q = 0.825  k = 2 (AFR;EUR)  I² = 0% | 1.04 (0.86–1.26)  p = 0.655; q = 0.820  k = 2 (AFR;EUR)  I² = 52% | 0.97 (0.86–1.10)  p = 0.645; q = 0.938  k = 2 (AFR;EUR)  I² = 11% | 1.06 (0.90–1.25)  p = 0.489; q = 0.845  k = 2 (AFR;EUR)  I² = 0% |

**ASD (CBCL)**

| **Disorder** | **Baseline** | **Year 1** | **Year 2** | **Year 3** | **Year 4** |
| --- | --- | --- | --- | --- | --- |
| Abdominal and pelvic pain | 1.16 (0.88–1.54)  p = 0.293; q = 0.623  k = 3 (AFR;AMR;EUR)  I² = 79% | 1.05 (0.93–1.19)  p = 0.443; q = 0.914  k = 4 (AFR;AMR;EAS;EUR)  I² = 0% | 1.16 (0.92–1.46)  p = 0.216; q = 0.735  k = 3 (AFR;AMR;EUR)  I² = 61% | 1.05 (0.83–1.33)  p = 0.688; q = 0.780  k = 3 (AFR;AMR;EUR)  I² = 62% | 1.03 (0.64–1.65)  p = 0.898; q = 0.981  k = 3 (AFR;AMR;EUR)  I² = 78% |
| Alopecia areata | 0.92 (0.81–1.06)  p = 0.266; q = 0.623  k = 2 (AFR;EUR)  I² = 0% | 1.04 (0.82–1.32)  p = 0.742; q = 0.914  k = 2 (AFR;EUR)  I² = 47% | 0.98 (0.84–1.14)  p = 0.819; q = 0.974  k = 2 (AFR;EUR)  I² = 0% | 1.05 (0.88–1.24)  p = 0.584; q = 0.780  k = 2 (AFR;EUR)  I² = 11% | 1.15 (0.93–1.44)  p = 0.200; q = 0.917  k = 2 (AFR;EUR)  I² = 0% |
| Behçet syndrome | — | 0.94 (0.64–1.39)  p = 0.764; q = 0.914  k = 2 (EAS;EUR)  I² = 19% | — | — | — |
| Crohn disease | 0.91 (0.80–1.04)  p = 0.178; q = 0.623  k = 2 (AFR;EUR)  I² = 0% | 0.87 (0.76–1.00)  p = 0.045; q = 0.771  k = 3 (AFR;EAS;EUR)  I² = 0% | 0.85 (0.73–0.99)  p = 0.034; q = 0.291  k = 2 (AFR;EUR)  I² = 0% | 0.95 (0.82–1.10)  p = 0.487; q = 0.780  k = 2 (AFR;EUR)  I² = 0% | 1.04 (0.85–1.28)  p = 0.692; q = 0.981  k = 2 (AFR;EUR)  I² = 0% |
| Cystitis | 0.89 (0.73–1.08)  p = 0.250; q = 0.623  k = 3 (AFR;AMR;EUR)  I² = 58% | 0.97 (0.84–1.13)  p = 0.700; q = 0.914  k = 4 (AFR;AMR;EAS;EUR)  I² = 13% | 0.86 (0.69–1.07)  p = 0.171; q = 0.726  k = 3 (AFR;AMR;EUR)  I² = 57% | 1.10 (0.96–1.25)  p = 0.157; q = 0.780  k = 3 (AFR;AMR;EUR)  I² = 0% | 0.92 (0.72–1.18)  p = 0.521; q = 0.981  k = 3 (AFR;AMR;EUR)  I² = 28% |
| Dysuria | 0.95 (0.85–1.08)  p = 0.446; q = 0.696  k = 3 (AFR;AMR;EUR)  I² = 0% | 1.05 (0.83–1.32)  p = 0.708; q = 0.914  k = 3 (AFR;AMR;EUR)  I² = 62% | 0.99 (0.87–1.13)  p = 0.843; q = 0.974  k = 3 (AFR;AMR;EUR)  I² = 0% | 0.97 (0.85–1.11)  p = 0.684; q = 0.780  k = 3 (AFR;AMR;EUR)  I² = 0% | 0.96 (0.79–1.16)  p = 0.666; q = 0.981  k = 3 (AFR;AMR;EUR)  I² = 0% |
| Glomerulonephritis | 1.03 (0.86–1.22)  p = 0.767; q = 0.843  k = 2 (AFR;EUR)  I² = 33% | 1.03 (0.90–1.18)  p = 0.677; q = 0.914  k = 3 (AFR;EAS;EUR)  I² = 0% | 0.96 (0.67–1.39)  p = 0.836; q = 0.974  k = 2 (AFR;EUR)  I² = 77% | 0.98 (0.81–1.18)  p = 0.809; q = 0.860  k = 2 (AFR;EUR)  I² = 24% | 0.90 (0.59–1.36)  p = 0.610; q = 0.981  k = 2 (AFR;EUR)  I² = 56% |
| Hematuria | 1.04 (0.92–1.18)  p = 0.519; q = 0.696  k = 3 (AFR;AMR;EUR)  I² = 0% | 1.02 (0.90–1.16)  p = 0.700; q = 0.914  k = 4 (AFR;AMR;EAS;EUR)  I² = 0% | 1.01 (0.74–1.38)  p = 0.945; q = 0.999  k = 3 (AFR;AMR;EUR)  I² = 78% | 0.93 (0.75–1.17)  p = 0.547; q = 0.780  k = 3 (AFR;AMR;EUR)  I² = 55% | 0.99 (0.74–1.32)  p = 0.923; q = 0.981  k = 3 (AFR;AMR;EUR)  I² = 47% |
| Hypothyroidism | 1.11 (0.97–1.27)  p = 0.137; q = 0.623  k = 2 (AFR;EUR)  I² = 0% | 0.99 (0.87–1.14)  p = 0.914; q = 0.914  k = 3 (AFR;EAS;EUR)  I² = 0% | 0.96 (0.76–1.23)  p = 0.770; q = 0.974  k = 2 (AFR;EUR)  I² = 47% | 1.05 (0.91–1.22)  p = 0.490; q = 0.780  k = 2 (AFR;EUR)  I² = 0% | 1.09 (0.79–1.50)  p = 0.601; q = 0.981  k = 2 (AFR;EUR)  I² = 35% |
| Other urinary system disorders | 1.11 (0.93–1.32)  p = 0.249; q = 0.623  k = 2 (AFR;EUR)  I² = 35% | 1.09 (0.95–1.25)  p = 0.226; q = 0.914  k = 3 (AFR;EAS;EUR)  I² = 0% | 1.04 (0.89–1.21)  p = 0.609; q = 0.974  k = 2 (AFR;EUR)  I² = 0% | 1.07 (0.92–1.25)  p = 0.388; q = 0.780  k = 2 (AFR;EUR)  I² = 0% | 1.31 (0.85–2.01)  p = 0.216; q = 0.917  k = 2 (AFR;EUR)  I² = 58% |
| Polyuria | 1.05 (0.91–1.20)  p = 0.501; q = 0.696  k = 2 (AFR;EUR)  I² = 0% | 1.03 (0.90–1.18)  p = 0.675; q = 0.914  k = 3 (AFR;EAS;EUR)  I² = 0% | 0.86 (0.74–1.00)  p = 0.051; q = 0.291  k = 2 (AFR;EUR)  I² = 0% | 0.93 (0.80–1.08)  p = 0.365; q = 0.780  k = 2 (AFR;EUR)  I² = 0% | 1.02 (0.82–1.27)  p = 0.836; q = 0.981  k = 2 (AFR;EUR)  I² = 0% |
| Psoriasis | 1.03 (0.82–1.29)  p = 0.791; q = 0.843  k = 3 (AFR;AMR;EUR)  I² = 68% | 0.95 (0.83–1.08)  p = 0.407; q = 0.914  k = 4 (AFR;AMR;EAS;EUR)  I² = 0% | 0.87 (0.77–0.99)  p = 0.042; q = 0.291  k = 3 (AFR;AMR;EUR)  I² = 0% | 0.87 (0.76–0.99)  p = 0.036; q = 0.612  k = 3 (AFR;AMR;EUR)  I² = 0% | 1.06 (0.87–1.29)  p = 0.566; q = 0.981  k = 3 (AFR;AMR;EUR)  I² = 0% |
| Sjögren syndrome | — | 1.07 (0.60–1.89)  p = 0.822; q = 0.914  k = 2 (EAS;EUR)  I² = 18% | — | — | — |
| Type 1 diabetes mellitus | 1.00 (0.83–1.21)  p = 0.985; q = 0.985  k = 3 (AFR;AMR;EUR)  I² = 56% | 1.02 (0.90–1.15)  p = 0.794; q = 0.914  k = 4 (AFR;AMR;EAS;EUR)  I² = 0% | 1.03 (0.77–1.36)  p = 0.859; q = 0.974  k = 3 (AFR;AMR;EUR)  I² = 74% | 0.97 (0.85–1.11)  p = 0.653; q = 0.780  k = 3 (AFR;AMR;EUR)  I² = 0% | 1.13 (0.93–1.36)  p = 0.215; q = 0.917  k = 3 (AFR;AMR;EUR)  I² = 0% |
| Ulcerative colitis | 1.04 (0.91–1.20)  p = 0.532; q = 0.696  k = 2 (AFR;EUR)  I² = 0% | 1.02 (0.89–1.18)  p = 0.728; q = 0.914  k = 2 (AFR;EUR)  I² = 0% | 0.92 (0.67–1.25)  p = 0.583; q = 0.974  k = 2 (AFR;EUR)  I² = 66% | 0.88 (0.75–1.02)  p = 0.082; q = 0.696  k = 2 (AFR;EUR)  I² = 0% | 1.03 (0.83–1.27)  p = 0.816; q = 0.981  k = 2 (AFR;EUR)  I² = 0% |

**ASD (screener)**

| **Disorder** | **Baseline** | **Year 1** | **Year 2** | **Year 3** | **Year 4** |
| --- | --- | --- | --- | --- | --- |
| Abdominal and pelvic pain | 1.07 (0.89–1.29)  p = 0.484; q = 0.919  k = 3 (AFR;AMR;EUR)  I² = 0% | 1.05 (0.87–1.27)  p = 0.605; q = 0.958  k = 3 (AFR;AMR;EUR)  I² = 0% | 1.09 (0.90–1.33)  p = 0.380; q = 0.832  k = 3 (AFR;AMR;EUR)  I² = 0% | 1.03 (0.84–1.26)  p = 0.793; q = 0.852  k = 3 (AFR;AMR;EUR)  I² = 0% | 1.13 (0.72–1.78)  p = 0.586; q = 0.935  k = 3 (AFR;AMR;EUR)  I² = 39% |
| Alopecia areata | 0.96 (0.66–1.38)  p = 0.815; q = 0.919  k = 2 (AFR;EUR)  I² = 56% | 0.96 (0.66–1.40)  p = 0.847; q = 0.966  k = 2 (AFR;EUR)  I² = 55% | 0.97 (0.73–1.30)  p = 0.853; q = 0.950  k = 2 (AFR;EUR)  I² = 31% | 0.92 (0.57–1.51)  p = 0.754; q = 0.852  k = 2 (AFR;EUR)  I² = 66% | 0.74 (0.16–3.37)  p = 0.698; q = 0.935  k = 2 (AFR;EUR)  I² = 85% |
| Behçet syndrome | — | — | — | — | — |
| Crohn disease | 0.90 (0.68–1.18)  p = 0.444; q = 0.919  k = 2 (AFR;EUR)  I² = 34% | 0.89 (0.69–1.15)  p = 0.383; q = 0.848  k = 2 (AFR;EUR)  I² = 23% | 0.88 (0.71–1.09)  p = 0.256; q = 0.832  k = 2 (AFR;EUR)  I² = 0% | 0.89 (0.67–1.20)  p = 0.449; q = 0.852  k = 2 (AFR;EUR)  I² = 26% | 0.81 (0.57–1.14)  p = 0.219; q = 0.935  k = 2 (AFR;EUR)  I² = 0% |
| Cystitis | 0.93 (0.78–1.12)  p = 0.462; q = 0.919  k = 3 (AFR;AMR;EUR)  I² = 0% | 0.90 (0.75–1.09)  p = 0.275; q = 0.848  k = 3 (AFR;AMR;EUR)  I² = 0% | 0.92 (0.76–1.13)  p = 0.436; q = 0.832  k = 3 (AFR;AMR;EUR)  I² = 0% | 0.96 (0.79–1.18)  p = 0.725; q = 0.852  k = 3 (AFR;AMR;EUR)  I² = 0% | 0.84 (0.61–1.14)  p = 0.263; q = 0.935  k = 3 (AFR;AMR;EUR)  I² = 0% |
| Dysuria | 0.95 (0.79–1.14)  p = 0.584; q = 0.919  k = 3 (AFR;AMR;EUR)  I² = 0% | 0.93 (0.77–1.12)  p = 0.446; q = 0.848  k = 3 (AFR;AMR;EUR)  I² = 0% | 0.88 (0.68–1.13)  p = 0.314; q = 0.832  k = 3 (AFR;AMR;EUR)  I² = 31% | 0.90 (0.73–1.12)  p = 0.339; q = 0.852  k = 3 (AFR;AMR;EUR)  I² = 4% | 0.98 (0.72–1.34)  p = 0.906; q = 0.935  k = 3 (AFR;AMR;EUR)  I² = 0% |
| Glomerulonephritis | 1.03 (0.84–1.27)  p = 0.741; q = 0.919  k = 2 (AFR;EUR)  I² = 0% | 1.05 (0.85–1.29)  p = 0.677; q = 0.958  k = 2 (AFR;EUR)  I² = 0% | 1.06 (0.86–1.32)  p = 0.586; q = 0.932  k = 2 (AFR;EUR)  I² = 0% | 1.06 (0.85–1.33)  p = 0.598; q = 0.852  k = 2 (AFR;EUR)  I² = 0% | 0.90 (0.63–1.28)  p = 0.553; q = 0.935  k = 2 (AFR;EUR)  I² = 0% |
| Hematuria | 1.03 (0.85–1.24)  p = 0.788; q = 0.919  k = 3 (AFR;AMR;EUR)  I² = 0% | 1.00 (0.83–1.21)  p = 0.991; q = 0.991  k = 3 (AFR;AMR;EUR)  I² = 0% | 1.01 (0.83–1.23)  p = 0.924; q = 0.950  k = 3 (AFR;AMR;EUR)  I² = 0% | 0.98 (0.80–1.21)  p = 0.849; q = 0.852  k = 3 (AFR;AMR;EUR)  I² = 0% | 0.95 (0.69–1.30)  p = 0.738; q = 0.935  k = 3 (AFR;AMR;EUR)  I² = 0% |
| Hypothyroidism | 0.93 (0.67–1.29)  p = 0.674; q = 0.919  k = 2 (AFR;EUR)  I² = 49% | 0.94 (0.71–1.23)  p = 0.645; q = 0.958  k = 2 (AFR;EUR)  I² = 30% | 0.91 (0.63–1.33)  p = 0.638; q = 0.932  k = 2 (AFR;EUR)  I² = 56% | 0.93 (0.73–1.20)  p = 0.591; q = 0.852  k = 2 (AFR;EUR)  I² = 10% | 0.99 (0.69–1.40)  p = 0.935; q = 0.935  k = 2 (AFR;EUR)  I² = 0% |
| Other urinary system disorders | 1.12 (0.92–1.37)  p = 0.267; q = 0.919  k = 2 (AFR;EUR)  I² = 0% | 1.14 (0.92–1.40)  p = 0.220; q = 0.848  k = 2 (AFR;EUR)  I² = 0% | 1.09 (0.88–1.35)  p = 0.436; q = 0.832  k = 2 (AFR;EUR)  I² = 0% | 1.07 (0.85–1.34)  p = 0.575; q = 0.852  k = 2 (AFR;EUR)  I² = 0% | 1.11 (0.77–1.59)  p = 0.582; q = 0.935  k = 2 (AFR;EUR)  I² = 0% |
| Polyuria | 0.93 (0.56–1.55)  p = 0.783; q = 0.919  k = 2 (AFR;EUR)  I² = 77% | 0.94 (0.54–1.64)  p = 0.829; q = 0.966  k = 2 (AFR;EUR)  I² = 80% | 0.95 (0.59–1.52)  p = 0.826; q = 0.950  k = 2 (AFR;EUR)  I² = 72% | 0.91 (0.55–1.48)  p = 0.693; q = 0.852  k = 2 (AFR;EUR)  I² = 66% | 0.67 (0.18–2.48)  p = 0.548; q = 0.935  k = 2 (AFR;EUR)  I² = 80% |
| Psoriasis | 1.02 (0.70–1.49)  p = 0.919; q = 0.919  k = 3 (AFR;AMR;EUR)  I² = 67% | 0.99 (0.65–1.50)  p = 0.956; q = 0.991  k = 3 (AFR;AMR;EUR)  I² = 72% | 0.99 (0.69–1.41)  p = 0.950; q = 0.950  k = 3 (AFR;AMR;EUR)  I² = 59% | 0.95 (0.62–1.45)  p = 0.816; q = 0.852  k = 3 (AFR;AMR;EUR)  I² = 67% | 0.86 (0.45–1.64)  p = 0.651; q = 0.935  k = 3 (AFR;AMR;EUR)  I² = 63% |
| Sjögren syndrome | — | — | — | — | — |
| Type 1 diabetes mellitus | 1.01 (0.84–1.21)  p = 0.915; q = 0.919  k = 3 (AFR;AMR;EUR)  I² = 0% | 0.98 (0.81–1.19)  p = 0.853; q = 0.966  k = 3 (AFR;AMR;EUR)  I² = 2% | 0.96 (0.78–1.19)  p = 0.726; q = 0.949  k = 3 (AFR;AMR;EUR)  I² = 9% | 1.03 (0.73–1.47)  p = 0.852; q = 0.852  k = 3 (AFR;AMR;EUR)  I² = 56% | 0.80 (0.58–1.10)  p = 0.172; q = 0.935  k = 3 (AFR;AMR;EUR)  I² = 0% |
| Ulcerative colitis | 1.21 (0.99–1.48)  p = 0.063; q = 0.919  k = 2 (AFR;EUR)  I² = 0% | 1.18 (0.96–1.46)  p = 0.120; q = 0.848  k = 2 (AFR;EUR)  I² = 0% | 1.16 (0.94–1.44)  p = 0.172; q = 0.832  k = 2 (AFR;EUR)  I² = 0% | 1.17 (0.93–1.47)  p = 0.180; q = 0.852  k = 2 (AFR;EUR)  I² = 0% | 2.04 (0.66–6.31)  p = 0.214; q = 0.935  k = 2 (AFR;EUR)  I² = 74% |

FDR corrected within timepoint × outcome (ancestry collapsed; ≈17 disorders per stratum). Meta FDR not directly comparable to per-ancestry FDR.

**Table S11.** Cross-ancestry meta-analysis of polygenic score associations: ancestry-matched scores plus cross-validation-selected scores where no matched GWAS was available.

As Table S10, but incorporating CV estimates as fallback for unmatched CV-eligible ancestries (AFR, AMR). More inclusive; treat as exploratory. High I² indicates between-ancestry heterogeneity.

**ADHD diagnosis**

| **Disorder** | **Baseline** | **Year 1** | **Year 2** | **Year 3** | **Year 4** |
| --- | --- | --- | --- | --- | --- |
| Abdominal and pelvic pain | **1.15 (1.05–1.25)**  p = 0.002; q = 0.032  k = 3 (AFR;AMR;EUR)  I² = 0% | **1.17 (1.07–1.27)**  p = 3.30e-4; q = 0.005  k = 4 (AFR;AMR;EAS;EUR)  I² = 44% | **1.18 (1.06–1.31)**  p = 0.002; q = 0.018  k = 3 (AFR;AMR;EUR)  I² = 46% | — | — |
| Alopecia areata | 1.03 (0.94–1.14)  p = 0.504; q = 0.884  k = 3 (AFR;AMR;EUR)  I² = 0% | 0.94 (0.86–1.03)  p = 0.190; q = 0.553  k = 3 (AFR;AMR;EUR)  I² = 0% | 1.04 (0.93–1.16)  p = 0.461; q = 0.820  k = 3 (AFR;AMR;EUR)  I² = 0% | — | — |
| Ankylosing spondylitis | — | — | — | — | — |
| Behçet syndrome | 1.01 (0.92–1.12)  p = 0.800; q = 0.927  k = 3 (AFR;AMR;EUR)  I² = 0% | 1.04 (0.94–1.15)  p = 0.420; q = 0.646  k = 4 (AFR;AMR;EAS;EUR)  I² = 11% | 1.04 (0.93–1.17)  p = 0.483; q = 0.820  k = 3 (AFR;AMR;EUR)  I² = 0% | — | — |
| Crohn disease | 0.90 (0.82–0.99)  p = 0.036; q = 0.177  k = 3 (AFR;AMR;EUR)  I² = 0% | 0.94 (0.86–1.03)  p = 0.175; q = 0.553  k = 4 (AFR;AMR;EAS;EUR)  I² = 0% | 0.97 (0.87–1.08)  p = 0.588; q = 0.823  k = 3 (AFR;AMR;EUR)  I² = 0% | — | — |
| Cystitis | 1.04 (0.95–1.13)  p = 0.409; q = 0.884  k = 3 (AFR;AMR;EUR)  I² = 0% | 0.98 (0.91–1.07)  p = 0.706; q = 0.824  k = 4 (AFR;AMR;EAS;EUR)  I² = 31% | 1.00 (0.90–1.10)  p = 0.932; q = 0.932  k = 3 (AFR;AMR;EUR)  I² = 0% | — | — |
| Dysuria | 1.01 (0.93–1.10)  p = 0.836; q = 0.927  k = 3 (AFR;AMR;EUR)  I² = 0% | 0.95 (0.87–1.03)  p = 0.202; q = 0.553  k = 3 (AFR;AMR;EUR)  I² = 0% | 0.97 (0.87–1.07)  p = 0.527; q = 0.820  k = 3 (AFR;AMR;EUR)  I² = 0% | — | — |
| Glomerulonephritis | 0.98 (0.90–1.08)  p = 0.746; q = 0.927  k = 3 (AFR;AMR;EUR)  I² = 0% | 0.95 (0.87–1.04)  p = 0.256; q = 0.553  k = 4 (AFR;AMR;EAS;EUR)  I² = 0% | 0.98 (0.88–1.09)  p = 0.663; q = 0.843  k = 3 (AFR;AMR;EUR)  I² = 0% | — | — |
| Hematuria | 1.01 (0.92–1.10)  p = 0.861; q = 0.927  k = 3 (AFR;AMR;EUR)  I² = 0% | 1.00 (0.92–1.09)  p = 0.985; q = 0.985  k = 4 (AFR;AMR;EAS;EUR)  I² = 0% | 1.08 (0.98–1.20)  p = 0.137; q = 0.638  k = 3 (AFR;AMR;EUR)  I² = 0% | — | — |
| Hypothyroidism | 0.99 (0.90–1.09)  p = 0.852; q = 0.927  k = 3 (AFR;AMR;EUR)  I² = 0% | 1.05 (0.96–1.15)  p = 0.276; q = 0.553  k = 4 (AFR;AMR;EAS;EUR)  I² = 0% | 1.01 (0.90–1.12)  p = 0.901; q = 0.932  k = 3 (AFR;AMR;EUR)  I² = 0% | — | — |
| Other urinary system disorders | — | — | — | — | — |
| Polyuria | 0.90 (0.82–0.99)  p = 0.038; q = 0.177  k = 3 (AFR;AMR;EUR)  I² = 0% | 0.96 (0.88–1.06)  p = 0.436; q = 0.646  k = 4 (AFR;AMR;EAS;EUR)  I² = 24% | 0.94 (0.85–1.05)  p = 0.289; q = 0.810  k = 3 (AFR;AMR;EUR)  I² = 0% | — | — |
| Psoriasis | 0.93 (0.85–1.02)  p = 0.110; q = 0.386  k = 3 (AFR;AMR;EUR)  I² = 0% | 0.93 (0.85–1.01)  p = 0.070; q = 0.490  k = 4 (AFR;AMR;EAS;EUR)  I² = 0% | **0.86 (0.77–0.95)**  p = 0.003; q = 0.018  k = 3 (AFR;AMR;EUR)  I² = 74% | — | — |
| Sjögren syndrome | 1.00 (0.90–1.11)  p = 0.995; q = 0.995  k = 3 (AFR;AMR;EUR)  I² = 0% | 0.98 (0.88–1.08)  p = 0.659; q = 0.824  k = 4 (AFR;AMR;EAS;EUR)  I² = 0% | 1.01 (0.89–1.14)  p = 0.901; q = 0.932  k = 3 (AFR;AMR;EUR)  I² = 0% | — | — |
| Type 1 diabetes mellitus | 1.03 (0.94–1.12)  p = 0.505; q = 0.884  k = 3 (AFR;AMR;EUR)  I² = 0% | 1.03 (0.95–1.12)  p = 0.461; q = 0.646  k = 4 (AFR;AMR;EAS;EUR)  I² = 58% | 1.05 (0.95–1.16)  p = 0.357; q = 0.820  k = 3 (AFR;AMR;EUR)  I² = 0% | — | — |
| Ulcerative colitis | 1.05 (0.95–1.15)  p = 0.340; q = 0.884  k = 3 (AFR;AMR;EUR)  I² = 0% | 1.01 (0.92–1.10)  p = 0.868; q = 0.935  k = 3 (AFR;AMR;EUR)  I² = 0% | 0.93 (0.84–1.04)  p = 0.205; q = 0.717  k = 3 (AFR;AMR;EUR)  I² = 0% | — | — |
| Vitiligo | — | — | — | — | — |

**ADHD symptoms**

| **Disorder** | **Baseline** | **Year 1** | **Year 2** | **Year 3** | **Year 4** |
| --- | --- | --- | --- | --- | --- |
| Abdominal and pelvic pain | **1.14 (1.04–1.25)**  p = 0.005; q = 0.038  k = 4 (AFR;AMR;EAS;EUR)  I² = 55% | 1.13 (1.02–1.24)  p = 0.015; q = 0.211  k = 4 (AFR;AMR;EAS;EUR)  I² = 0% | **1.16 (1.05–1.28)**  p = 0.003; q = 0.042  k = 3 (AFR;AMR;EUR)  I² = 52% | 1.06 (0.96–1.17)  p = 0.224; q = 0.450  k = 3 (AFR;AMR;EUR)  I² = 47% | 1.05 (0.90–1.22)  p = 0.531; q = 0.744  k = 3 (AFR;AMR;EUR)  I² = 0% |
| Alopecia areata | 0.98 (0.89–1.09)  p = 0.708; q = 0.766  k = 3 (AFR;AMR;EUR)  I² = 0% | 0.95 (0.86–1.06)  p = 0.382; q = 0.669  k = 3 (AFR;AMR;EUR)  I² = 0% | 1.03 (0.92–1.15)  p = 0.577; q = 0.734  k = 3 (AFR;AMR;EUR)  I² = 0% | 0.98 (0.88–1.08)  p = 0.661; q = 0.791  k = 3 (AFR;AMR;EUR)  I² = 0% | 1.23 (1.05–1.45)  p = 0.013; q = 0.177  k = 3 (AFR;AMR;EUR)  I² = 0% |
| Ankylosing spondylitis | — | — | — | — | — |
| Behçet syndrome | 0.98 (0.88–1.09)  p = 0.644; q = 0.766  k = 4 (AFR;AMR;EAS;EUR)  I² = 0% | 0.97 (0.87–1.09)  p = 0.619; q = 0.845  k = 4 (AFR;AMR;EAS;EUR)  I² = 0% | 1.11 (0.98–1.24)  p = 0.091; q = 0.618  k = 3 (AFR;AMR;EUR)  I² = 0% | 1.02 (0.91–1.14)  p = 0.734; q = 0.791  k = 3 (AFR;AMR;EUR)  I² = 0% | 1.08 (0.91–1.28)  p = 0.373; q = 0.744  k = 3 (AFR;AMR;EUR)  I² = 0% |
| Crohn disease | 0.92 (0.83–1.01)  p = 0.085; q = 0.298  k = 4 (AFR;AMR;EAS;EUR)  I² = 0% | 0.92 (0.83–1.02)  p = 0.094; q = 0.438  k = 4 (AFR;AMR;EAS;EUR)  I² = 0% | 0.96 (0.86–1.07)  p = 0.471; q = 0.660  k = 3 (AFR;AMR;EUR)  I² = 0% | 0.94 (0.85–1.04)  p = 0.244; q = 0.450  k = 3 (AFR;AMR;EUR)  I² = 59% | 1.00 (0.86–1.17)  p = 0.959; q = 0.959  k = 3 (AFR;AMR;EUR)  I² = 0% |
| Cystitis | 0.97 (0.89–1.06)  p = 0.545; q = 0.763  k = 4 (AFR;AMR;EAS;EUR)  I² = 0% | 1.06 (0.96–1.17)  p = 0.241; q = 0.564  k = 4 (AFR;AMR;EAS;EUR)  I² = 0% | 1.01 (0.91–1.11)  p = 0.910; q = 0.933  k = 3 (AFR;AMR;EUR)  I² = 39% | 1.01 (0.92–1.11)  p = 0.870; q = 0.870  k = 3 (AFR;AMR;EUR)  I² = 57% | 1.06 (0.91–1.23)  p = 0.457; q = 0.744  k = 3 (AFR;AMR;EUR)  I² = 0% |
| Dysuria | 1.02 (0.93–1.11)  p = 0.711; q = 0.766  k = 3 (AFR;AMR;EUR)  I² = 0% | 0.95 (0.86–1.05)  p = 0.304; q = 0.608  k = 3 (AFR;AMR;EUR)  I² = 0% | 0.94 (0.85–1.03)  p = 0.191; q = 0.618  k = 3 (AFR;AMR;EUR)  I² = 25% | 0.94 (0.85–1.03)  p = 0.188; q = 0.450  k = 3 (AFR;AMR;EUR)  I² = 0% | 0.86 (0.74–1.00)  p = 0.046; q = 0.324  k = 3 (AFR;AMR;EUR)  I² = 0% |
| Glomerulonephritis | 0.95 (0.86–1.05)  p = 0.335; q = 0.587  k = 4 (AFR;AMR;EAS;EUR)  I² = 0% | 1.02 (0.92–1.13)  p = 0.714; q = 0.845  k = 4 (AFR;AMR;EAS;EUR)  I² = 0% | 1.05 (0.94–1.17)  p = 0.369; q = 0.640  k = 3 (AFR;AMR;EUR)  I² = 0% | 1.03 (0.93–1.15)  p = 0.558; q = 0.791  k = 3 (AFR;AMR;EUR)  I² = 0% | 1.12 (0.95–1.31)  p = 0.184; q = 0.744  k = 3 (AFR;AMR;EUR)  I² = 0% |
| Hematuria | 0.94 (0.86–1.03)  p = 0.191; q = 0.381  k = 4 (AFR;AMR;EAS;EUR)  I² = 0% | 1.04 (0.94–1.14)  p = 0.432; q = 0.672  k = 4 (AFR;AMR;EAS;EUR)  I² = 54% | 1.04 (0.95–1.15)  p = 0.387; q = 0.640  k = 3 (AFR;AMR;EUR)  I² = 25% | 1.02 (0.92–1.12)  p = 0.735; q = 0.791  k = 3 (AFR;AMR;EUR)  I² = 36% | 1.04 (0.89–1.21)  p = 0.629; q = 0.801  k = 3 (AFR;AMR;EUR)  I² = 0% |
| Hypothyroidism | 1.07 (0.97–1.18)  p = 0.185; q = 0.381  k = 4 (AFR;AMR;EAS;EUR)  I² = 0% | 0.98 (0.89–1.09)  p = 0.725; q = 0.845  k = 4 (AFR;AMR;EAS;EUR)  I² = 0% | 1.02 (0.92–1.14)  p = 0.695; q = 0.811  k = 3 (AFR;AMR;EUR)  I² = 60% | 1.06 (0.96–1.18)  p = 0.257; q = 0.450  k = 3 (AFR;AMR;EUR)  I² = 36% | 1.09 (0.93–1.27)  p = 0.310; q = 0.744  k = 3 (AFR;AMR;EUR)  I² = 21% |
| Other urinary system disorders | — | — | — | — | — |
| Polyuria | **0.87 (0.79–0.96)**  p = 0.005; q = 0.038  k = 4 (AFR;AMR;EAS;EUR)  I² = 54% | 0.91 (0.82–1.01)  p = 0.091; q = 0.438  k = 4 (AFR;AMR;EAS;EUR)  I² = 0% | 0.95 (0.85–1.06)  p = 0.334; q = 0.640  k = 3 (AFR;AMR;EUR)  I² = 0% | 0.89 (0.81–0.99)  p = 0.039; q = 0.437  k = 3 (AFR;AMR;EUR)  I² = 0% | 0.99 (0.84–1.17)  p = 0.920; q = 0.959  k = 3 (AFR;AMR;EUR)  I² = 35% |
| Psoriasis | 0.91 (0.83–1.00)  p = 0.041; q = 0.189  k = 4 (AFR;AMR;EAS;EUR)  I² = 46% | 0.93 (0.85–1.03)  p = 0.150; q = 0.527  k = 4 (AFR;AMR;EAS;EUR)  I² = 0% | 0.94 (0.85–1.04)  p = 0.221; q = 0.618  k = 3 (AFR;AMR;EUR)  I² = 0% | 0.92 (0.83–1.01)  p = 0.083; q = 0.437  k = 3 (AFR;AMR;EUR)  I² = 0% | 1.01 (0.87–1.18)  p = 0.850; q = 0.959  k = 3 (AFR;AMR;EUR)  I² = 72% |
| Sjögren syndrome | 0.99 (0.88–1.12)  p = 0.853; q = 0.853  k = 4 (AFR;AMR;EAS;EUR)  I² = 0% | 1.07 (0.95–1.21)  p = 0.242; q = 0.564  k = 4 (AFR;AMR;EAS;EUR)  I² = 0% | 1.01 (0.89–1.14)  p = 0.933; q = 0.933  k = 3 (AFR;AMR;EUR)  I² = 0% | 1.10 (0.98–1.23)  p = 0.111; q = 0.437  k = 3 (AFR;AMR;EUR)  I² = 0% | 0.91 (0.76–1.09)  p = 0.317; q = 0.744  k = 3 (AFR;AMR;EUR)  I² = 0% |
| Type 1 diabetes mellitus | 1.08 (0.98–1.18)  p = 0.112; q = 0.314  k = 4 (AFR;AMR;EAS;EUR)  I² = 0% | 0.99 (0.90–1.09)  p = 0.913; q = 0.913  k = 4 (AFR;AMR;EAS;EUR)  I² = 0% | 1.04 (0.95–1.15)  p = 0.412; q = 0.640  k = 3 (AFR;AMR;EUR)  I² = 0% | 1.08 (0.98–1.19)  p = 0.125; q = 0.437  k = 3 (AFR;AMR;EUR)  I² = 0% | 1.05 (0.91–1.23)  p = 0.494; q = 0.744  k = 3 (AFR;AMR;EUR)  I² = 5% |
| Ulcerative colitis | 0.97 (0.88–1.07)  p = 0.488; q = 0.759  k = 3 (AFR;AMR;EUR)  I² = 39% | 0.99 (0.89–1.10)  p = 0.827; q = 0.891  k = 3 (AFR;AMR;EUR)  I² = 0% | 1.07 (0.96–1.20)  p = 0.200; q = 0.618  k = 3 (AFR;AMR;EUR)  I² = 7% | 0.98 (0.88–1.09)  p = 0.669; q = 0.791  k = 3 (AFR;AMR;EUR)  I² = 0% | 1.06 (0.90–1.24)  p = 0.492; q = 0.744  k = 3 (AFR;AMR;EUR)  I² = 0% |
| Vitiligo | — | — | — | — | — |

**ASD (CBCL)**

| **Disorder** | **Baseline** | **Year 1** | **Year 2** | **Year 3** | **Year 4** |
| --- | --- | --- | --- | --- | --- |
| Abdominal and pelvic pain | **1.24 (1.09–1.40)**  p = 7.21e-4; q = 0.010  k = 3 (AFR;AMR;EUR)  I² = 82% | 1.05 (0.93–1.19)  p = 0.443; q = 0.928  k = 4 (AFR;AMR;EAS;EUR)  I² = 0% | **1.22 (1.07–1.39)**  p = 0.003; q = 0.045  k = 3 (AFR;AMR;EUR)  I² = 62% | 1.12 (0.98–1.28)  p = 0.104; q = 0.485  k = 3 (AFR;AMR;EUR)  I² = 63% | 1.21 (0.99–1.47)  p = 0.057; q = 0.616  k = 3 (AFR;AMR;EUR)  I² = 79% |
| Alopecia areata | 0.92 (0.81–1.05)  p = 0.235; q = 0.470  k = 3 (AFR;AMR;EUR)  I² = 0% | 1.01 (0.88–1.16)  p = 0.919; q = 0.986  k = 3 (AFR;AMR;EUR)  I² = 1% | 0.98 (0.84–1.13)  p = 0.759; q = 0.972  k = 3 (AFR;AMR;EUR)  I² = 0% | 1.02 (0.88–1.18)  p = 0.773; q = 0.892  k = 3 (AFR;AMR;EUR)  I² = 0% | 1.15 (0.93–1.42)  p = 0.209; q = 0.616  k = 3 (AFR;AMR;EUR)  I² = 0% |
| Ankylosing spondylitis | — | — | — | — | — |
| Behçet syndrome | 0.90 (0.77–1.04)  p = 0.154; q = 0.425  k = 3 (AFR;AMR;EUR)  I² = 0% | 1.02 (0.89–1.18)  p = 0.764; q = 0.928  k = 4 (AFR;AMR;EAS;EUR)  I² = 0% | 0.99 (0.84–1.15)  p = 0.860; q = 0.972  k = 3 (AFR;AMR;EUR)  I² = 0% | 0.97 (0.83–1.14)  p = 0.714; q = 0.892  k = 3 (AFR;AMR;EUR)  I² = 0% | 1.02 (0.81–1.27)  p = 0.885; q = 0.885  k = 3 (AFR;AMR;EUR)  I² = 0% |
| Crohn disease | 0.91 (0.80–1.03)  p = 0.143; q = 0.425  k = 3 (AFR;AMR;EUR)  I² = 0% | 0.87 (0.76–1.00)  p = 0.047; q = 0.508  k = 4 (AFR;AMR;EAS;EUR)  I² = 0% | 0.86 (0.74–0.99)  p = 0.039; q = 0.195  k = 3 (AFR;AMR;EUR)  I² = 0% | 0.96 (0.83–1.10)  p = 0.552; q = 0.892  k = 3 (AFR;AMR;EUR)  I² = 0% | 1.05 (0.86–1.29)  p = 0.612; q = 0.885  k = 3 (AFR;AMR;EUR)  I² = 0% |
| Cystitis | 0.92 (0.81–1.04)  p = 0.163; q = 0.425  k = 3 (AFR;AMR;EUR)  I² = 58% | 0.98 (0.87–1.11)  p = 0.749; q = 0.928  k = 4 (AFR;AMR;EAS;EUR)  I² = 0% | 0.90 (0.79–1.02)  p = 0.102; q = 0.270  k = 3 (AFR;AMR;EUR)  I² = 56% | 1.10 (0.96–1.25)  p = 0.157; q = 0.549  k = 3 (AFR;AMR;EUR)  I² = 0% | 0.95 (0.79–1.15)  p = 0.612; q = 0.885  k = 3 (AFR;AMR;EUR)  I² = 18% |
| Dysuria | 0.95 (0.85–1.08)  p = 0.446; q = 0.664  k = 3 (AFR;AMR;EUR)  I² = 0% | 1.12 (0.99–1.27)  p = 0.073; q = 0.508  k = 3 (AFR;AMR;EUR)  I² = 64% | 0.99 (0.87–1.13)  p = 0.843; q = 0.972  k = 3 (AFR;AMR;EUR)  I² = 0% | 0.97 (0.85–1.11)  p = 0.684; q = 0.892  k = 3 (AFR;AMR;EUR)  I² = 0% | 0.96 (0.79–1.16)  p = 0.665; q = 0.885  k = 3 (AFR;AMR;EUR)  I² = 16% |
| Glomerulonephritis | 1.04 (0.91–1.19)  p = 0.522; q = 0.664  k = 3 (AFR;AMR;EUR)  I² = 0% | 1.02 (0.89–1.17)  p = 0.746; q = 0.928  k = 4 (AFR;AMR;EAS;EUR)  I² = 0% | 1.04 (0.89–1.20)  p = 0.642; q = 0.972  k = 3 (AFR;AMR;EUR)  I² = 54% | 1.00 (0.86–1.15)  p = 0.973; q = 0.973  k = 3 (AFR;AMR;EUR)  I² = 0% | 0.98 (0.80–1.21)  p = 0.865; q = 0.885  k = 3 (AFR;AMR;EUR)  I² = 15% |
| Hematuria | 1.04 (0.92–1.18)  p = 0.519; q = 0.664  k = 3 (AFR;AMR;EUR)  I² = 0% | 1.02 (0.90–1.16)  p = 0.700; q = 0.928  k = 4 (AFR;AMR;EAS;EUR)  I² = 0% | 1.11 (0.97–1.27)  p = 0.116; q = 0.270  k = 3 (AFR;AMR;EUR)  I² = 80% | 0.99 (0.86–1.13)  p = 0.828; q = 0.892  k = 3 (AFR;AMR;EUR)  I² = 56% | 1.05 (0.87–1.27)  p = 0.616; q = 0.885  k = 3 (AFR;AMR;EUR)  I² = 46% |
| Hypothyroidism | 1.13 (0.99–1.28)  p = 0.073; q = 0.425  k = 3 (AFR;AMR;EUR)  I² = 0% | 1.00 (0.87–1.14)  p = 0.986; q = 0.986  k = 4 (AFR;AMR;EAS;EUR)  I² = 0% | 1.01 (0.87–1.16)  p = 0.910; q = 0.972  k = 3 (AFR;AMR;EUR)  I² = 2% | 1.05 (0.91–1.22)  p = 0.488; q = 0.892  k = 3 (AFR;AMR;EUR)  I² = 0% | 1.14 (0.93–1.40)  p = 0.220; q = 0.616  k = 3 (AFR;AMR;EUR)  I² = 0% |
| Other urinary system disorders | — | — | — | — | — |
| Polyuria | 1.06 (0.93–1.21)  p = 0.396; q = 0.664  k = 3 (AFR;AMR;EUR)  I² = 0% | 1.03 (0.90–1.18)  p = 0.707; q = 0.928  k = 4 (AFR;AMR;EAS;EUR)  I² = 0% | 0.87 (0.75–1.01)  p = 0.066; q = 0.229  k = 3 (AFR;AMR;EUR)  I² = 0% | 0.93 (0.81–1.08)  p = 0.344; q = 0.802  k = 3 (AFR;AMR;EUR)  I² = 0% | 1.02 (0.83–1.26)  p = 0.824; q = 0.885  k = 3 (AFR;AMR;EUR)  I² = 0% |
| Psoriasis | 0.98 (0.87–1.11)  p = 0.759; q = 0.759  k = 3 (AFR;AMR;EUR)  I² = 70% | 0.95 (0.83–1.08)  p = 0.407; q = 0.928  k = 4 (AFR;AMR;EAS;EUR)  I² = 34% | 0.87 (0.77–0.99)  p = 0.042; q = 0.195  k = 3 (AFR;AMR;EUR)  I² = 0% | 0.87 (0.76–0.99)  p = 0.036; q = 0.485  k = 3 (AFR;AMR;EUR)  I² = 0% | 1.06 (0.87–1.29)  p = 0.566; q = 0.885  k = 3 (AFR;AMR;EUR)  I² = 0% |
| Sjögren syndrome | 0.89 (0.76–1.05)  p = 0.182; q = 0.425  k = 3 (AFR;AMR;EUR)  I² = 0% | 0.98 (0.84–1.14)  p = 0.762; q = 0.928  k = 4 (AFR;AMR;EAS;EUR)  I² = 0% | 1.00 (0.85–1.19)  p = 0.972; q = 0.972  k = 3 (AFR;AMR;EUR)  I² = 0% | 1.10 (0.94–1.30)  p = 0.240; q = 0.671  k = 3 (AFR;AMR;EUR)  I² = 0% | 1.19 (0.93–1.51)  p = 0.158; q = 0.616  k = 3 (AFR;AMR;EUR)  I² = 0% |
| Type 1 diabetes mellitus | 1.03 (0.91–1.16)  p = 0.617; q = 0.720  k = 3 (AFR;AMR;EUR)  I² = 56% | 1.02 (0.90–1.15)  p = 0.794; q = 0.928  k = 4 (AFR;AMR;EAS;EUR)  I² = 0% | 1.01 (0.88–1.15)  p = 0.928; q = 0.972  k = 3 (AFR;AMR;EUR)  I² = 70% | 0.97 (0.85–1.11)  p = 0.653; q = 0.892  k = 3 (AFR;AMR;EUR)  I² = 5% | 1.13 (0.93–1.36)  p = 0.215; q = 0.616  k = 3 (AFR;AMR;EUR)  I² = 0% |
| Ulcerative colitis | 1.03 (0.90–1.17)  p = 0.703; q = 0.757  k = 3 (AFR;AMR;EUR)  I² = 0% | 1.02 (0.89–1.17)  p = 0.795; q = 0.928  k = 3 (AFR;AMR;EUR)  I² = 0% | 0.98 (0.84–1.13)  p = 0.744; q = 0.972  k = 3 (AFR;AMR;EUR)  I² = 31% | 0.88 (0.76–1.02)  p = 0.096; q = 0.485  k = 3 (AFR;AMR;EUR)  I² = 0% | 1.04 (0.84–1.28)  p = 0.733; q = 0.885  k = 3 (AFR;AMR;EUR)  I² = 0% |
| Vitiligo | — | — | — | — | — |

**ASD (screener)**

| **Disorder** | **Baseline** | **Year 1** | **Year 2** | **Year 3** | **Year 4** |
| --- | --- | --- | --- | --- | --- |
| Abdominal and pelvic pain | 1.07 (0.89–1.29)  p = 0.484; q = 0.877  k = 3 (AFR;AMR;EUR)  I² = 0% | 1.05 (0.87–1.27)  p = 0.605; q = 0.871  k = 3 (AFR;AMR;EUR)  I² = 0% | 1.09 (0.90–1.33)  p = 0.380; q = 0.894  k = 3 (AFR;AMR;EUR)  I² = 0% | 1.03 (0.84–1.26)  p = 0.793; q = 0.914  k = 3 (AFR;AMR;EUR)  I² = 0% | 1.10 (0.80–1.51)  p = 0.564; q = 0.948  k = 3 (AFR;AMR;EUR)  I² = 41% |
| Alopecia areata | 1.02 (0.84–1.25)  p = 0.814; q = 0.877  k = 3 (AFR;AMR;EUR)  I² = 13% | 1.03 (0.84–1.27)  p = 0.770; q = 0.898  k = 3 (AFR;AMR;EUR)  I² = 14% | 1.01 (0.82–1.25)  p = 0.923; q = 0.924  k = 3 (AFR;AMR;EUR)  I² = 0% | 1.04 (0.83–1.30)  p = 0.732; q = 0.914  k = 3 (AFR;AMR;EUR)  I² = 38% | 1.23 (0.86–1.76)  p = 0.262; q = 0.737  k = 3 (AFR;AMR;EUR)  I² = 71% |
| Ankylosing spondylitis | — | — | — | — | — |
| Behçet syndrome | 0.90 (0.73–1.11)  p = 0.321; q = 0.877  k = 3 (AFR;AMR;EUR)  I² = 0% | 0.90 (0.73–1.12)  p = 0.344; q = 0.871  k = 3 (AFR;AMR;EUR)  I² = 0% | 0.94 (0.75–1.17)  p = 0.582; q = 0.894  k = 3 (AFR;AMR;EUR)  I² = 0% | 0.92 (0.73–1.16)  p = 0.507; q = 0.914  k = 3 (AFR;AMR;EUR)  I² = 0% | 0.98 (0.67–1.43)  p = 0.902; q = 0.948  k = 3 (AFR;AMR;EUR)  I² = 0% |
| Crohn disease | 0.87 (0.72–1.06)  p = 0.164; q = 0.877  k = 3 (AFR;AMR;EUR)  I² = 0% | 0.88 (0.72–1.07)  p = 0.205; q = 0.871  k = 3 (AFR;AMR;EUR)  I² = 0% | 0.88 (0.71–1.08)  p = 0.222; q = 0.894  k = 3 (AFR;AMR;EUR)  I² = 0% | 0.87 (0.70–1.08)  p = 0.204; q = 0.914  k = 3 (AFR;AMR;EUR)  I² = 0% | 0.81 (0.57–1.14)  p = 0.219; q = 0.737  k = 3 (AFR;AMR;EUR)  I² = 0% |
| Cystitis | 0.93 (0.78–1.12)  p = 0.462; q = 0.877  k = 3 (AFR;AMR;EUR)  I² = 16% | 0.90 (0.75–1.09)  p = 0.275; q = 0.871  k = 3 (AFR;AMR;EUR)  I² = 10% | 0.92 (0.76–1.13)  p = 0.436; q = 0.894  k = 3 (AFR;AMR;EUR)  I² = 0% | 0.96 (0.79–1.18)  p = 0.725; q = 0.914  k = 3 (AFR;AMR;EUR)  I² = 7% | 0.84 (0.61–1.14)  p = 0.263; q = 0.737  k = 3 (AFR;AMR;EUR)  I² = 0% |
| Dysuria | 0.95 (0.79–1.14)  p = 0.584; q = 0.877  k = 3 (AFR;AMR;EUR)  I² = 0% | 0.93 (0.77–1.12)  p = 0.446; q = 0.871  k = 3 (AFR;AMR;EUR)  I² = 0% | 0.90 (0.74–1.09)  p = 0.288; q = 0.894  k = 3 (AFR;AMR;EUR)  I² = 38% | 0.90 (0.73–1.11)  p = 0.325; q = 0.914  k = 3 (AFR;AMR;EUR)  I² = 29% | 0.98 (0.72–1.34)  p = 0.906; q = 0.948  k = 3 (AFR;AMR;EUR)  I² = 0% |
| Glomerulonephritis | 1.03 (0.85–1.26)  p = 0.740; q = 0.877  k = 3 (AFR;AMR;EUR)  I² = 0% | 1.05 (0.86–1.29)  p = 0.626; q = 0.871  k = 3 (AFR;AMR;EUR)  I² = 0% | 1.07 (0.86–1.32)  p = 0.545; q = 0.894  k = 3 (AFR;AMR;EUR)  I² = 0% | 1.07 (0.86–1.34)  p = 0.545; q = 0.914  k = 3 (AFR;AMR;EUR)  I² = 0% | 0.90 (0.63–1.28)  p = 0.553; q = 0.948  k = 3 (AFR;AMR;EUR)  I² = 0% |
| Hematuria | 1.03 (0.85–1.24)  p = 0.788; q = 0.877  k = 3 (AFR;AMR;EUR)  I² = 0% | 1.00 (0.83–1.21)  p = 0.992; q = 0.992  k = 3 (AFR;AMR;EUR)  I² = 0% | 1.01 (0.83–1.23)  p = 0.924; q = 0.924  k = 3 (AFR;AMR;EUR)  I² = 0% | 0.98 (0.80–1.21)  p = 0.849; q = 0.914  k = 3 (AFR;AMR;EUR)  I² = 0% | 0.95 (0.69–1.30)  p = 0.738; q = 0.948  k = 3 (AFR;AMR;EUR)  I² = 0% |
| Hypothyroidism | 0.97 (0.80–1.19)  p = 0.797; q = 0.877  k = 3 (AFR;AMR;EUR)  I² = 0% | 0.96 (0.78–1.18)  p = 0.684; q = 0.871  k = 3 (AFR;AMR;EUR)  I² = 0% | 0.96 (0.78–1.19)  p = 0.733; q = 0.894  k = 3 (AFR;AMR;EUR)  I² = 14% | 0.94 (0.75–1.17)  p = 0.584; q = 0.914  k = 3 (AFR;AMR;EUR)  I² = 0% | 0.99 (0.69–1.40)  p = 0.935; q = 0.948  k = 3 (AFR;AMR;EUR)  I² = 0% |
| Other urinary system disorders | — | — | — | — | — |
| Polyuria | 1.04 (0.85–1.28)  p = 0.671; q = 0.877  k = 3 (AFR;AMR;EUR)  I² = 54% | 1.06 (0.86–1.31)  p = 0.579; q = 0.871  k = 3 (AFR;AMR;EUR)  I² = 60% | 1.03 (0.83–1.28)  p = 0.766; q = 0.894  k = 3 (AFR;AMR;EUR)  I² = 45% | 1.00 (0.80–1.26)  p = 0.968; q = 0.968  k = 3 (AFR;AMR;EUR)  I² = 32% | 1.03 (0.71–1.48)  p = 0.881; q = 0.948  k = 3 (AFR;AMR;EUR)  I² = 61% |
| Psoriasis | 1.11 (0.92–1.35)  p = 0.284; q = 0.877  k = 3 (AFR;AMR;EUR)  I² = 68% | 1.08 (0.89–1.32)  p = 0.427; q = 0.871  k = 3 (AFR;AMR;EUR)  I² = 72% | 1.07 (0.87–1.31)  p = 0.538; q = 0.894  k = 3 (AFR;AMR;EUR)  I² = 59% | 1.05 (0.85–1.31)  p = 0.635; q = 0.914  k = 3 (AFR;AMR;EUR)  I² = 69% | 1.01 (0.73–1.41)  p = 0.948; q = 0.948  k = 3 (AFR;AMR;EUR)  I² = 65% |
| Sjögren syndrome | 0.95 (0.76–1.20)  p = 0.692; q = 0.877  k = 3 (AFR;AMR;EUR)  I² = 0% | 0.92 (0.72–1.16)  p = 0.479; q = 0.871  k = 3 (AFR;AMR;EUR)  I² = 0% | 0.91 (0.72–1.17)  p = 0.477; q = 0.894  k = 3 (AFR;AMR;EUR)  I² = 0% | 0.88 (0.69–1.14)  p = 0.333; q = 0.914  k = 3 (AFR;AMR;EUR)  I² = 0% | 0.98 (0.66–1.44)  p = 0.901; q = 0.948  k = 3 (AFR;AMR;EUR)  I² = 0% |
| Type 1 diabetes mellitus | 1.01 (0.84–1.21)  p = 0.915; q = 0.915  k = 3 (AFR;AMR;EUR)  I² = 0% | 0.98 (0.81–1.18)  p = 0.843; q = 0.908  k = 3 (AFR;AMR;EUR)  I² = 16% | 0.96 (0.79–1.17)  p = 0.669; q = 0.894  k = 3 (AFR;AMR;EUR)  I² = 20% | 0.98 (0.79–1.20)  p = 0.812; q = 0.914  k = 3 (AFR;AMR;EUR)  I² = 55% | 0.80 (0.58–1.10)  p = 0.172; q = 0.737  k = 3 (AFR;AMR;EUR)  I² = 13% |
| Ulcerative colitis | 1.18 (0.97–1.44)  p = 0.094; q = 0.877  k = 3 (AFR;AMR;EUR)  I² = 0% | 1.16 (0.94–1.42)  p = 0.157; q = 0.871  k = 3 (AFR;AMR;EUR)  I² = 0% | 1.15 (0.93–1.43)  p = 0.190; q = 0.894  k = 3 (AFR;AMR;EUR)  I² = 0% | 1.14 (0.92–1.43)  p = 0.234; q = 0.914  k = 3 (AFR;AMR;EUR)  I² = 0% | 1.43 (0.99–2.05)  p = 0.054; q = 0.737  k = 3 (AFR;AMR;EUR)  I² = 52% |
| Vitiligo | — | — | — | — | — |

FDR corrected within timepoint × outcome.
